# Premorbid Verbal Ability and Test Composition Influence Cognitive Impairment Classification and Prognosis: ADNI and NACC

**DOI:** 10.64898/2026.12.26.26371522

**Authors:** David L. Woods, Mike Blank, the Alzheimer’s Disease Neuroimaging Initiative

## Abstract

**Background:** Classification of cognitive impairment and prediction of decline depend on how test scores are normed, which tests are combined, and how impairment is defined. We examined these factors in the Alzheimer’s Disease Neuroimaging Initiative (ADNI) and National Alzheimer’s Coordinating Center (NACC) cohorts, emphasizing the Montreal Cognitive Assessment (MoCA) and premorbid verbal ability estimated with the American National Adult Reading Test (ANART).

**Methods:** In 1,970 ADNI participants who were cognitively normal (CN) or had mild cognitive impairment (MCI) or dementia, we fit MoCA norms using age, education, and gender (AEG), then added race/ethnicity and ANART (C-norms); impairment was defined as z < −1.5. We compared the MoCA with neuropsychological composites as predictors of progression from MCI to dementia and conversion from CN in ADNI and NACC (4,542 MCI and 9,046 CN participants), compared clinical diagnoses with actuarial neuropsychological classification (based on multiple low test scores), and tested how well the MoCA and Mini-Mental State Examination (MMSE) detected low composite performance among CN participants.

**Results:** The MoCA < 26 cutoff classified 39.5% of CN ADNI participants as impaired. AEG norms reduced this to 8.3% but flagged the lowest ANART quartile 9.2 times as often as the highest and Black participants 3.7 times as often as White participants. C-norms reduced these ratios to 1.5 and 1.2 with similar CN–MCI discrimination (area under the curve [AUC] 0.74 vs. 0.75). At a matched 7% CN flag rate, C-norms raised detection of MCI in the highest ANART quartile from 15% to 26% for the MoCA. At a given MoCA or composite score, higher ANART scores predicted faster progression from MCI to dementia (hazard ratio [HR] = 1.30 and 1.38 per SD). Composites predicted progression from MCI to dementia better than the MoCA in ADNI (Harrell’s C = 0.78 vs. 0.72) and NACC (C = 0.69 vs. 0.66), and conversion from CN better in NACC (C = 0.71 vs. 0.67). Among CN participants, unadjusted MoCA scores predicted conversion better than AEG-corrected scores (difference in C 0.025 in NACC and 0.036 in ADNI). Including age as a separate predictor largely removed the difference (0.004 and 0.012). Among CN participants in NACC, the MoCA detected the lowest 7% of composite performance (AEG-corrected AUC 0.84) better than low memory performance (0.76). In ADNI, the MoCA detected low composite performance less accurately (0.74), and the MMSE less accurately still (0.60). Among participants with clinical MCI, 48% in ADNI and 37% in NACC performed normally on actuarial criteria; they progressed less often and reverted to CN more often. In NACC, actuarial criteria classified 14% to 26% of robust controls as impaired, depending on the number and redundancy of component measures.

**Conclusions:** Adding premorbid verbal ability and race/ethnicity to normative models substantially reduced classification disparities while preserving most diagnostic and prognostic discrimination. The prognostic advantage of neuropsychological assessment depended on the selection and weighting of measures, and the stringency and prognostic value of actuarial criteria depended on the number and statistical dependence of their components.

**Key Findings:**

- Conventional age–education–gender (AEG) norms reduced the percentage of cognitively normal ADNI participants flagged by the Montreal Cognitive Assessment (MoCA) from 39.5% to 8.3%, but flagged the lowest vocabulary quartile (American National Adult Reading Test, ANART) 9.2 times as often as the highest and Black participants 3.7 times as often as White participants.
- Comprehensive norms (C-norms) that added ANART scores and race/ethnicity reduced these ratios to 1.5 and 1.2 without materially changing the detection of mild cognitive impairment (MCI) or the prediction of progression to dementia. At a matched 7% flag rate in cognitively normal participants, C-norms raised detection of MCI in the highest ANART quartile from 15% to 26% for the MoCA and from 24% to 38% for a multidomain composite.
- At equivalent MoCA and multidomain composite scores, MCI participants with higher ANART scores progressed to dementia faster (HR = 1.30 and 1.38 per SD of ANART).
- Multidomain composites predicted progression from MCI to dementia better than the MoCA in ADNI (C = 0.78 vs. 0.72) and NACC (C = 0.69 vs. 0.66). The advantage depended on test composition and weighting: memory measures contributed most to MCI progression, and speed/executive measures to conversion from normal cognition in NACC.
- Among cognitively normal participants, age correction accounted for most of the loss of prognostic discrimination under demographic norming; including age as a separate predictor largely restored it.
- Among cognitively normal NACC participants, the MoCA detected those in the lowest 7% of composite neuropsychological performance with an AUC of 0.84 when both were AEG-corrected but was less sensitive to low memory performance (AUC 0.76). In ADNI, the Mini-Mental State Examination was less accurate than the MoCA (AUC 0.60 vs. 0.74).
- Among participants with clinical MCI, 48% in ADNI and 37% in NACC did not meet actuarial MCI criteria (multiple low test scores) and progressed to dementia less often and reverted to normal more often. In ADNI, this proportion rose from 34% in the lowest ANART quartile to 65% in the highest.
- Actuarial classification depended on the number and redundancy of component measures: three NACC rules classified 14% to 26% of robust controls as impaired, and the rule with the least redundant memory measures predicted progression best.

## INTRODUCTION

The Montreal Cognitive Assessment, MoCA (Nasreddine et al., 2005) is among the most widely used cognitive screening instruments. Its total score (maximum 30, with one point added for ≤ 12 years of education) is interpreted against a single cutoff, usually 26. In population samples, the standard <26 cutoff classifies a large proportion of cognitively normal older adults as impaired, particularly those who are older, less educated, or members of minority groups (Milani et al., 2018; Rossetti et al., 2011). The standard correction is demographic regression: a participant’s score is compared with the score expected for a normal person of the same age, education, and gender (AEG). AEG is the standard correction used in the National Alzheimer’s Coordinating Center (NACC) for its Uniform Data Set (UDS) (Weintraub et al., 2018).

Regression norms reveal significant disparities. A z-score cutoff of −1.5 flags ∼7% of participants when residuals are normally distributed, but does not guarantee that the flagged 7% are distributed evenly across the subgroups, particularly for variables not considered in standard AEG demographic regression, such as race or premorbid ability/intelligence. Years of education are a coarse index of premorbid function, which are better measured with reading-based vocabulary scores. Insofar as vocabulary better predicts MoCA performance than years of education, norms built on education alone will systematically over-flag individuals with relatively small vocabularies and under-flag individuals with relatively large vocabularies. The inclusion of vocabulary scores, rather than years of education, also attenuates Black–White differences on neuropsychological test scores (Goldstein et al., 2024; Manly et al., 2002).

This paper evaluates vocabulary correction in Alzheimer’s Disease Neuroimaging Initiative (ADNI) datasets. ADNI administers both the MoCA and a reading-vocabulary test, the American National Adult Reading Test, ANART (Grober et al., 1991) and, because the MoCA is not part of ADNI’s diagnostic criteria, classification based on MoCA scores can be compared directly with clinical diagnosis with minimal reference-standard incorporation bias.

In addition to the MoCA, we also investigated the predictive accuracy of cognitive test score composites. Brief screening instruments, such as the MoCA, sample many cognitive functions with a few items each, whereas neuropsychological batteries measure functions in greater depth. Whether the additional depth of these batteries adds prognostic information when compared to the MoCA alone is unsettled: in cognitively normal NACC participants, Hassenstab et al. (2021) found the MoCA alone predicted the onset of symptomatic impairment as accurately as a global composite of the UDS3 domain scores. However, the prognostic accuracy of a global composite may depend on the cognitive domains represented, the measures selected to characterize each domain, and the relative weighting of domain scores.

In addition, we investigated the clinical diagnosis reference standard itself. Clinical diagnoses of MCI and actuarial classifications based on neuropsychological test scores often disagree (Bondi et al., 2014; Edmonds et al., 2015). Participants with a clinical diagnosis of MCI who perform normally on testing have been interpreted either as false-positive diagnoses or as constituting an early stage of decline not yet captured by testing (Loewenstein et al., 2012; Thomas & Edmonds, 2025). Because clinicians may judge decline against a person’s premorbid level, whereas actuarial criteria judge performance against demographic (AEG only) norms, variations in premorbid verbal ability not captured in AEG correction could explain these discrepancies.

Because isolated low scores are common when healthy adults complete multiple tests (Binder et al., 2009; Brooks et al., 2007) actuarial neuropsychological criteria require multiple abnormal scores in a cognitive domain or abnormal scores in multiple domains (Bondi et al., 2014; Jak et al., 2009), However, the prevalence of multiple low scores depends on the number of measures administered and their intercorrelations. For example, scores derived from the same learning task, such as immediate and delayed recall of a story, provide partly redundant evidence of impairment. As a result, the implementations of actuarial criteria differ across neuropsychological batteries in the number and composition of their component measures (Graves et al., 2020; Graves et al., 2022).

The present study addresses three questions. First, in ADNI, do MoCA norms that correct for estimated premorbid verbal ability and race/ethnicity (C-norms) reduce the disparities in MoCA classification seen with conventional AEG norms, and does demographic correction influence diagnostic and prognostic accuracy? Because clinical diagnosis is the yardstick for comparison, we also evaluated whether the diagnosis was itself influenced by vocabulary, using amyloid and tau PET, FDG PET, hippocampal volume, and incident conversion. Second, in ADNI and NACC, does a similar composite of neuropsychological test scores predict conversion from CN and progression from MCI to dementia better than MoCA scores? If so, to what extent does improved predictive accuracy depend on the composition of the composite? Third, how do clinical and actuarial classifications of MCI differ in their relations to premorbid verbal ability, biomarkers, and outcome, and how does the selection of component tests affect the stringency, demographic disparities, and prognostic discrimination of actuarial classification? We also asked how accurately the MoCA and MMSE detect low neuropsychological performance among participants classified as cognitively normal, which is the task of cognitive screening. We first analyzed ADNI data. NACC’s Uniform Data Set provided a larger, clinic-based sample that included the MoCA and a different neuropsychological battery, but lacked vocabulary measures. It therefore offered an independent test of the second and third questions but could not address the first.

## METHODS

### ADNI participants

Data were obtained from the Alzheimer’s Disease Neuroimaging Initiative (ADNI) database (adni.loni.usc.edu; downloaded 22 September 2026). ADNI was launched in 2003 as a public-private partnership, led by Principal Investigator Michael W. Weiner, MD, to test whether serial magnetic resonance imaging, positron emission tomography, other biological markers, and clinical and neuropsychological assessment can be combined to measure the progression of MCI and early Alzheimer’s disease. The current goals include validating biomarkers for clinical trials, improving the generalizability of ADNI data by increasing diversity in the participant cohort, and providing data on the diagnosis and progression of Alzheimer’s disease to the scientific community. For up-to-date information, see adni.loni.usc.edu. All ADNI data were collected by the participating sites under the ADNI protocols, with written informed consent and institutional review board approval at each site. Participants were drawn from the ADNIMERGE2 release of ADNIGO, ADNI2, ADNI3, and ADNI4. The ANART was administered at screening and the MoCA at baseline. Participants were included if both ANART and MOCA were obtained within the same study phase and a baseline diagnosis was recorded, giving 1,970 participants (ADNIGO n = 124, ADNI2 n = 766, ADNI3 n = 650, ADNI4 n = 430). Sample characteristics are provided in Table 1.

**Table 1.** ADNI sample characteristics at the baseline visit. ANART correct = 50 − ANART errors. MoCA is the 30-point total without the education point. Amyloid status (PET or CSF) was available primarily for ADNI3/4 participants.

| **Characteristic** | **CN** | **MCI** | **Dementia** | **Total** |
|---|---|---|---|---|
| N | 880 | 834 | 256 | 1970 |
| Age, M (SD) | 70.0 (6.9) | 71.3 (7.6) | 73.8 (8.2) | 71.1 (7.5) |
| Age range | 50–90 | 55–91 | 55–90 | 50–91 |
| Female, % | 62.6 | 47.4 | 42.6 | 53.6 |
| Education, yrs M (SD) | 16.6 (2.5) | 16.0 (2.7) | 15.7 (2.7) | 16.2 (2.6) |
| ANART correct /50, M (SD) | 39.2 (9.4) | 37.3 (9.1) | 32.4 (9.9) | 37.5 (9.6) |
| MoCA, M (SD) | 25.9 (2.7) | 22.9 (3.3) | 17.0 (4.4) | 23.5 (4.3) |
| White, % | 71.9 | 80.9 | 84.0 | 77.3 |
| Black, % | 18.1 | 13.4 | 10.9 | 15.2 |
| Other/multiple race, % | 10.0 | 5.6 | 5.1 | 7.5 |
| Hispanic/Latino, % | 8.8 | 4.2 | 3.5 | 6.1 |
| Amyloid elevated, % of tested | 29.0 (n=672) | 53.2 (n=617) | 84.3 (n=204) | 46.6 (n=1493) |
| APOE ε4 carrier, % of genotyped | 34.1 | 47.1 | 67.1 | 44.1 |

The ADNI analyses compared MoCA classification with the ADNI clinical diagnosis, assigned at each visit by site clinicians using criteria that evolved across study phases (Aisen et al., 2024; Petersen et al., 2010). Enrollment criteria generally incorporated clinical evidence of cognitive decline, functional status, CDR® Dementia Staging Instrument (CDR) scores, MMSE scores, and education-adjusted Logical Memory II delayed recall scores. ADNIGO and ADNI2 distinguished early from late MCI using different Logical Memory II thresholds, whereas subsequent phases used a combined MCI classification. While the MoCA was not formally included in eligibility criteria, the incorporation of other cognitive test scores introduced demographic and psychometric selection effects that are relevant to the interpretation of the present findings. Diagnoses were syndromic. In ADNIGO, ADNI2, and ADNI3 they were made without disclosure of amyloid status, enabling amyloid to serve as a check on the clinical label. In ADNI4, site investigators had access to amyloid PET results (Erickson et al., 2024), so ADNI4 diagnoses, and follow-up diagnoses of earlier enrollees made after that date, may not be independent of amyloid status. However, the comparisons of clinical classification with amyloid status were unchanged without ADNI4 participants, and the prognostic results were similar when follow-up was censored at 1 July 2023 (Supplement S16).

Three features of the diagnosis were central to our approach. First, the MoCA is administered as an outcome measure but was not incorporated into ADNI eligibility or diagnostic criteria. However, the eligibility criteria embedded demographic assumptions of their own: Logical Memory II is adjusted for years of education but not for vocabulary, although story recall is strongly vocabulary-dependent (Coutinho et al., 2015). In addition, the MMSE floor of 24 was unadjusted despite the MMSE’s documented education and literacy dependence (Crum et al., 1993; Jones & Gallo, 2002). Second, because the MMSE floor was an entry criterion, it excluded from the MCI group low-education and low-vocabulary candidates with MMSE scores below 24, so ADNI was pre-selected against the vocabulary and race disparities we evaluate below. Finally, the clinical diagnosis was a reference standard rather than a biological criterion standard: disagreement between it and the MoCA is informative but not synonymous with error, and both require evaluation against biomarkers.

### ADNI measures

Vocabulary was scored as ANART words read correctly (50 − errors; higher = better). We used standard MoCA scores with a 30-point total (without the education point) as the dependent variable in every regression and norm. The conventional cutoff analysis uses the clinical total (adding one point for participants with ≤ 12 years of education; 13.7% of ADNI participants). Impairment was defined conventionally as a MoCA score < 26. Amyloid status (participant-level classification in ADNIMERGE2, elevated vs. not elevated, assigned by ADNI from amyloid PET or CSF using its own thresholds), centiloids, meta-temporal and entorhinal flortaucipir tau SUVR, and FDG meta-ROI uptake were taken from the ADNI and UC Berkeley PET tables (Landau et al., 2023), using the scan nearest the MoCA visit within two years (median gap < 1 month). Hippocampal volume (left plus right, per liter of intracranial volume) came from the UCSF FreeSurfer 7 table. The ADNI-MEM memory composite test scores (Crane et al., 2012) served as a secondary severity measure. The Mini-Mental State Examination (MMSE) total from the screening visit of the same study phase (within 120 days of the MoCA; median 33 days earlier) was available for 1,821 participants (801 CN, 780 MCI, 240 dementia) and was used in a secondary comparison.

#### Multidomain composite

A three-domain composite was formed from the ADNI neuropsychological battery, using scores from the screening or baseline visit of the same study phase as the MoCA: list memory (RAVLT learning, delayed recall, and recognition), speed and executive function (Trails A and B, with completion times log-transformed and reversed), and language (animal fluency and confrontation naming, with the Boston Naming Test in ADNIGO/2 and the Multilingual Naming Test in ADNI3/4 standardized separately). Each test was converted to a z-score relative to CN participants, test z-scores were averaged within domains, and the three domain scores were averaged with equal weight and restandardized on CN participants. Logical Memory was excluded because it contributes to the ADNI diagnosis. Complete data were available for 1,910 participants (871 CN, 818 MCI, 221 dementia). The normed versions of the composite are described in Supplement S9. A full-battery composite was formed and normed in the same way from all baseline battery scores in four equally weighted domains: memory (the three RAVLT scores and Logical Memory immediate and delayed recall), speed and executive function (Trails A and B), language (animal fluency and confrontation naming), and visuospatial function (clock drawing and clock copy). It was used only to estimate the correspondence of the MoCA and MMSE with the full battery and was available for 1,908 participants (870 CN, 817 MCI, 221 dementia).

### ADNI analyses

#### Conventional norms

Regression norms were fit in CN participants, predicting the unadjusted MoCA total from age, education, and gender (AEG). Each CN participant’s z-score was computed out-of-fold under 10-fold cross-validation (i.e., the participant’s own score never contributed to the model that scored it). MCI and dementia participants were scored against the model fit to all CN participants. Residuals were divided by the model’s residual SD to give z-scores. Participants were flagged as impaired at z < −1.5, the conventional threshold for impairment on an individual test (Petersen, 2004) and the one used with the UDS3 norms; in a normal distribution it flags 6.7%, and in these data it flagged 8% of CN participants. The equation was compared with the published UDS3 MoCA norms (Weintraub et al., 2018). Because the abnormality rate depends on the selected threshold, we also traced each scoring method’s MCI detection curve against CN flag rate (Figure 3) and compared the methods at matched operating points (20% of CN participants flagged, approximately the raw cutoff’s Youden-optimal point) rather than at a single cutoff.

#### Vocabulary and race

Hierarchical regressions first established how much ANART scores predicted MoCA scores. AEG scoring models then added race (White, Black, other/multiple) and Hispanic ethnicity, and finally ANART scores, with all continuous predictors standardized so that coefficients were MoCA points per SD. Norms were then refit in CN participants under three further specifications using the same cross-validation and z < −1.5 criterion: AEG + race/ethnicity, AEG + ANART (linear and quadratic), and AEG + race/ethnicity + ANART (C-norms). Abnormality rates were then compared across ANART quartiles (CN cutpoints 35.75, 42, and 46 words correct) and racial groups, with disparity ratios (lowest/highest vocabulary quartile; Black/White) and bootstrap 95% CIs (2,000 resamples). Because regression residualization equalized conditional means but not conditional variances, the residual SD of the full model was examined by vocabulary quartile and race (Levene’s test). The cost of adjustment was measured as CN–MCI and CN–dementia discrimination (AUC) and as the bootstrapped difference in AUC from the raw total (ΔAUC).

#### Reference-standard checks

Because clinical diagnosis served as the reference standard, we tested whether the redistribution produced by ANART adjustment could simply reflect underdiagnosis of high-ANART participants. Sensitivity analyses examined amyloid and tau PET, FDG PET, hippocampal volume, severity within diagnostic groups, and later conversion.

#### Longitudinal validation

In participants with follow-up, raw MoCA, AEG z-scores, and C-norm z-scores were compared as predictors of conversion, progression from MCI to dementia, and reversion, using Cox regression, Harrell’s concordance index, and four-year AUCs. We also tested whether ANART predicted progression at a given raw MoCA score. To examine how the scoring model affected prediction among CN participants in both cohorts, MoCA and composite scores were left unadjusted or were residualized for education and gender, for AEG, for the full model (AEG and race/ethnicity, with ANART in ADNI), or for the full model without age, and were compared as predictors of a later diagnosis of MCI or dementia (NACC: within four years; ADNI: at any follow-up). The six-test actuarial rule was applied to CN participants under the same norms (Supplement S17). The scoring-model comparisons were repeated with Cox regression using all follow-up. Time was measured from the baseline assessment to the first visit with a diagnosis of MCI or dementia, and participants without such a diagnosis were censored at their last visit. Models with age contained the score, age, and age^2^. Concordance was computed from 10-fold cross-validated linear predictors, and differences in concordance had percentile bootstrap 95% confidence intervals (2,000 resamples of participants, with the cross-validated predictions held fixed). The outcome models were cross-validated, but the norms used to residualize scores in these comparisons were fitted in sample. Proportional hazards were examined from the correlation of Schoenfeld residuals with event time and by comparing hazard ratios before and after the median event time.

#### Correspondence with the full battery

Pearson correlations of MoCA and MMSE scores with the three-domain and full-battery composites were computed across and within diagnostic groups, from unadjusted, AEG-adjusted, and C-norm scores. In participants with both tests, differences between the MoCA and MMSE correlations had bootstrap 95% confidence intervals (2,000 resamples). To evaluate the detection of low performance within CN participants, cases were defined as participants in the lowest 7% of the three-domain composite, or of a memory composite (NACC: Craft Story and Benson figure delayed recall; ADNI: RAVLT delayed recall and recognition). The screening score and the criterion were scored in the same way (both unadjusted, both AEG-corrected, or both C-norm corrected). The unadjusted comparison therefore retained the age and education differences shared by the two measures. The NACC analysis included the 9,267 CN participants aged 50–91 with follow-up and complete test scores, with AEG norms derived from robust controls. Areas under the receiver operating characteristic curve (AUC) had bootstrap 95% confidence intervals (1,000 resamples in NACC and 2,000 in ADNI). Sensitivity was computed for referral of the lowest-scoring 15%, 20%, and 25% of participants, with tied scores apportioned. In NACC, the MoCA Memory Index Score was computed as 3 × free recall + 2 × category-cued recall + recognition (Julayanont et al., 2014).

Secondary analyses, including conditional variance, replication of AEG-norm disparities in NACC participants, comparison with other ADNI tests, non-native English speakers, and alternative operating points, are reported in the Supplement. A further analysis repeated the hierarchical regressions, the normative models, and the test of ANART at a given score with the MMSE in place of the MoCA (Supplement S8). Because an MMSE of 24–30 was an entry criterion for the CN and MCI groups, the MMSE analyses describe the distribution of scores and abnormality rates rather than diagnostic accuracy. Other analyses, none pre-specified, (a) scored the multidomain composite described above with the same demographic corrections as the MoCA (Supplement S9); (b) tested whether ANART predicted progression at a given composite score and predicted longitudinal change in ADNI-MEM (Crane et al., 2012) and ADNI-EF (Gibbons et al., 2012) composites and in the Functional Activities Questionnaire (FAQ) totals at a given MoCA score, using linear mixed models with random intercepts and slopes (S10); (c) compared the ADNI clinical diagnosis with actuarial neuropsychological (Jak/Bondi) classification (Bondi et al., 2014), defining MCI as two scores within a domain more than 1 SD below age-, education-, and gender-adjusted norms from robust controls, one such score in each of three domains (memory, language, and speed/executive function; six tests), or an FAQ total above 5 (S11); (d) compared corrected and uncorrected MoCA score classification with amyloid, tau, and hippocampal volume (S12); and (e) applied ANART-inclusive norms to the actuarial criteria themselves (S13). The MMSE analyses, analyses (a) through (e), and the comparisons that required Logical Memory scores were run in the 1,969 participants (879 CN) who had a Logical Memory score at screening or baseline; one CN participant had none.

### NACC participants, measures, and analyses

#### Participants

NACC data were drawn from the Uniform Data Set (UDS), collected by the NIA-funded Alzheimer’s Disease Research Centers under a standardized protocol (UDS visits conducted between June 2005 and May 2026; data file received 28 September 2026; 49,614 participants from 36 ADRCs). NACC participants are a clinic-based case series rather than a population sample, and diagnoses are made by a clinician or consensus conference with access to the full evaluation, including the MoCA, biomarkers, and the neuropsychological battery. Analyses used visits conducted with version 3 of the UDS neuropsychological battery (UDS3; Weintraub et al., 2018), which included the MoCA. To replicate the classification disparities, AEG norms were refit in 13,095 cognitively normal participants (Supplementary Table S2). For progression, we used the first UDS3 visit at which a participant aged 50–91 had a diagnosis of MCI, a MoCA total score, and complete composite scores; progression was a diagnosis of dementia at any later visit (n = 4,542; 1,446 progressors; median follow-up 2.2 years). For conversion, participants were cognitively normal by clinical diagnosis at their first UDS3 visit with a MoCA total score, with no age restriction (mean age 69.8 years; 95.6% aged 50–91). Conversion was a diagnosis of MCI or dementia at any later visit (n = 9,046; 1,531 converters; median follow-up 3.9 years). Characteristics of the two NACC samples are given in Table 2. Analyses that more closely followed the design of Hassenstab et al. (2021), with a global CDR of 0 at baseline, a later CDR above 0 as the outcome, and their follow-up window, are reported in Supplement S15.

**Table 2.** NACC sample characteristics at the baseline visit. CN = participants who were cognitively normal at their first UDS3 visit with a MoCA total and had a later diagnosis; conversion was a later diagnosis of MCI or dementia. MCI = participants aged 50–91 at their first UDS3 visit with a diagnosis of MCI and complete test scores; progression was a later diagnosis of dementia. The samples overlap: 732 participants were cognitively normal at their first visit and entered the MCI sample at a later one. MoCA is the 30-point total without the education point. Race is the NACC-derived category. Amyloid status is the PET or CSF finding recorded by the center within two years of baseline.

| **Characteristic** | **CN** | **MCI** |
|---|---|---|
| N | 9,046 | 4,542 |
| Age, M (SD) | 69.8 (10.6) | 73.1 (8.4) |
| Age range | 18–101 | 50–91 |
| Female, % | 64.3 | 50.5 |
| Education, yrs M (SD) | 16.3 (2.7) | 16.0 (3.1) |
| MoCA, M (SD) | 26.2 (2.8) | 22.6 (3.6) |
| White, % | 77.2 | 79.5 |
| Black, % | 14.3 | 12.7 |
| Other, multiple, or unknown race, % | 8.6 | 7.8 |
| Hispanic/Latino, % | 9.4 | 10.7 |
| Amyloid positive, % of tested | 23.7 (n=1,573) | 56.1 (n=1,543) |
| APOE ε4 carrier, % of genotyped | 32.6 | 42.8 |
| Follow-up, median years | 3.9 | 2.2 |
| Converted or progressed, % | 16.9 | 31.8 |

#### Measures

The NACC composite paralleled the ADNI composite: memory (Craft Story 21 immediate and delayed paraphrase recall and Benson figure delayed recall, in place of list learning), speed and executive function (Trails A and B; log completion time, reversed, with the maximum time assigned to participants unable to complete a trail for cognitive reasons), and language (animal fluency and the Multilingual Naming Test). Test scores were standardized, averaged within domain, and the three domain scores averaged with equal weight. The reference group was the 7,484 robust controls (cognitively normal at baseline and at every later visit) for the MCI analyses and the non-converters for the CN analyses, as in Hassenstab et al. (2021). Scores were not demographically adjusted unless stated. To reproduce the global composite of Hassenstab et al. (2021), memory (the same three tests), language (naming), visuospatial (Benson figure copy), and attention (Trails A and B and number span forward and backward) domain scores were averaged with equal weight. A full-battery composite of all UDS3 test scores averaged four equally weighted domains: memory (the same three tests), attention and executive function (Trails A and B and number span forward and backward), language (animal, vegetable, and letter fluency and naming), and visuospatial function (Benson figure copy); it is the four-domain composite of Supplement S15. Actuarial MCI was defined as in ADNI, with AEG-adjusted norms from robust controls and six tests (Craft delayed recall and Benson figure delayed recall, Trails A and B, animal fluency, and naming), but without a list-learning test or the FAQ. Craft delayed recall was paired with Benson figure delayed recall rather than with Craft immediate recall because immediate and delayed story recall were nearly redundant (r = 0.86 for AEG-adjusted scores in robust controls, against 0.22 for the pair used). Benson figure delayed recall also belongs to the memory domain of the actuarial definition that Graves et al. (2022) applied to UDS3. The pairing was adopted after an initial analysis with Craft immediate and delayed recall; that rule and the comprehensive eleven-measure, four-domain definition of Graves et al. (2022) are compared with it in identical participants (Supplement S15). Biomarker findings (amyloid by PET or CSF, tau PET, FDG-PET) and APOE ε4 status were taken as recorded by each center (Supplement S15).

#### Analyses

Predictors of progression and conversion were compared with Harrell’s concordance index in both cohorts, with bootstrap 95% confidence intervals for differences (1,000 resamples). To separate the contribution of composition from that of breadth, we compared, in identical participants, the MoCA total, the memory domain, the mean of the memory and Trails domains, the three-domain composite, the three domain scores entered as separate predictors in a Cox model, and the same model with the MoCA added. For the last two comparisons, each participant’s risk score was the linear predictor from a model fit without that participant (10-fold cross-validation), as in ADNI. Clinical-MCI participants who were normal on actuarial criteria were compared with the remainder for progression and reversion, and the clinical and actuarial classifications were compared for their correspondence with biomarkers (Supplement S15). None of the NACC analyses was pre-specified. To compare the cohorts under similar actuarial rules, the ADNI classification was also recomputed without the FAQ criterion. To examine the influence of test selection, three actuarial rules (the original and default six-test rules and the eleven-measure definition of Graves et al., 2022) were applied to the NACC assessments that had all eleven measures. For each rule we report the correlation between its memory measures in robust controls, the proportion of robust controls classified as MCI overall and by race, and the hazard ratio and concordance for progression among participants with clinical MCI. Differences in concordance between rules have bootstrap 95% confidence intervals (2,000 resamples). To separate test composition from stringency, the cutoff of each alternative rule was lowered until it classified the same proportion of robust controls as the default rule. The correlations of the MoCA with the three-domain and full-battery composites were computed in the same assessments, from scores standardized to robust controls and from AEG-adjusted scores. Because 1,141 NACC participants contributed both a CN and an MCI baseline assessment, confidence intervals for comparisons that pooled the two groups were obtained by resampling participants.

## RESULTS

### MoCA classification and normative scoring

Figure 1 shows ANART scores and distributions in CN, MCI, and dementia groups. ANART scores clustered near ceiling levels in CN and MCI groups. Overall, the MoCA < 26 cutoff classified 39.5% of the 880 clinically normal participants as impaired, reproducing the high rates of abnormal scores among cognitively normal participants reported in other population samples (Milani et al., 2018; Rossetti et al., 2011). Figure 2 (left panel, blue bars) shows the influence of ANART quartile on MoCA-based classification. Classification rate was not uniform by vocabulary level, ranging from 59.1% in the lowest vocabulary quartile to 26.6% in the highest . Classification rates also varied by race (Figure 2, right panel), flagging 50.9% among Black participants against 36.7% among White participants.

**Figure 1.**
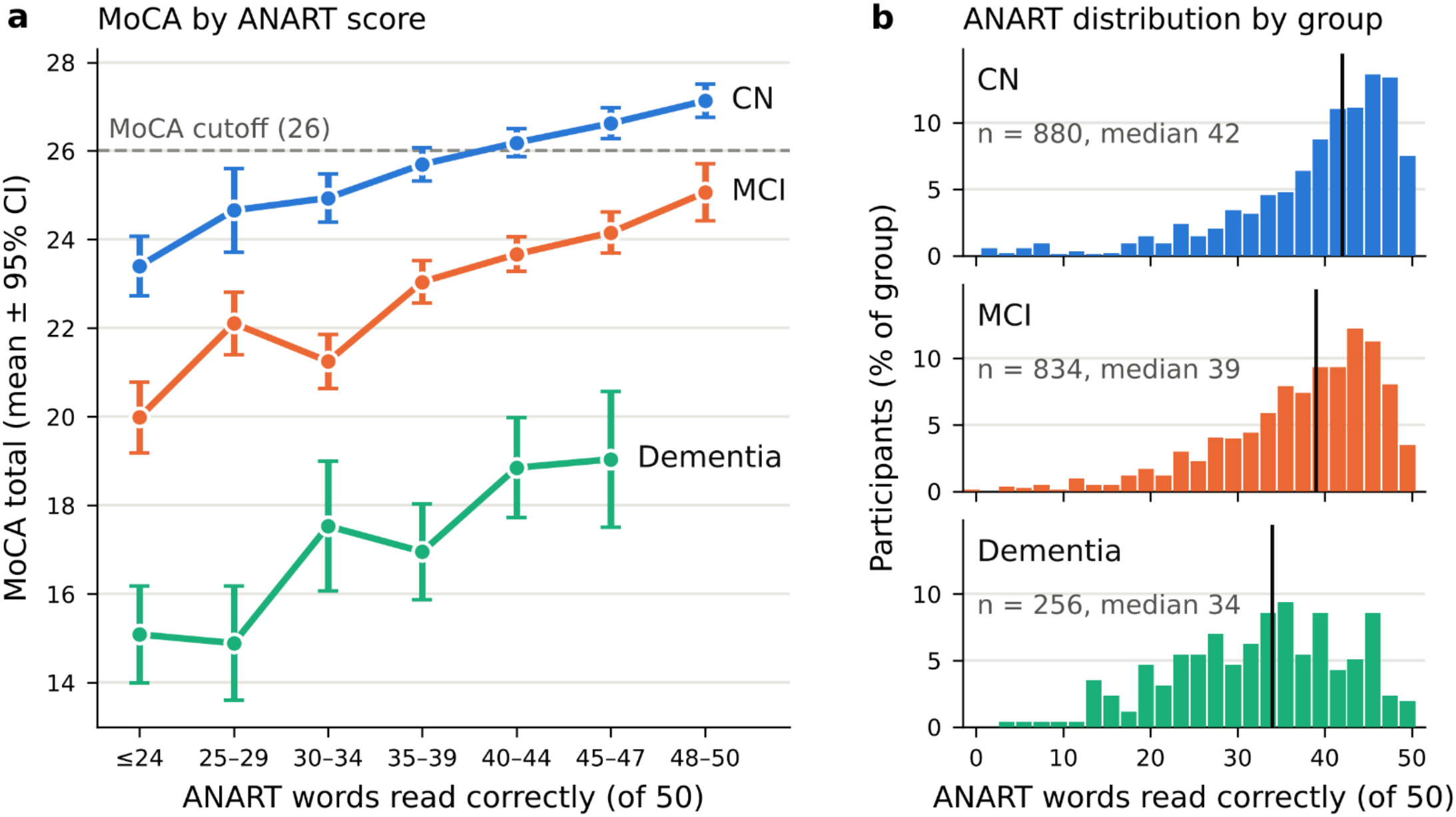
(a) Mean MoCA total (unadjusted; ±95% CI) by ANART vocabulary bin in CN, MCI, and dementia participants. Bins with fewer than 10 participants are omitted. (b) Distribution of ANART scores in each group, as the percentage of the group in two-word bins; vertical lines mark group medians.

**Figure 2.**
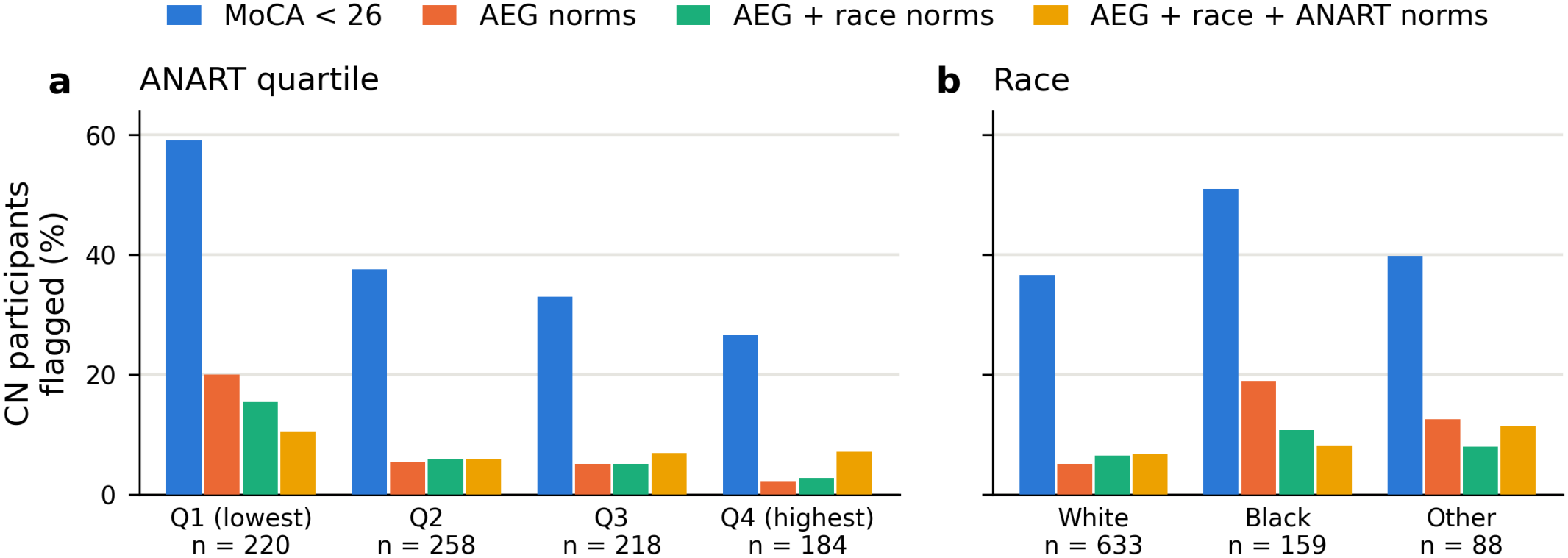
Percentages of clinically normal participants classified as impaired, by vocabulary quartile (a) and race (b), under the MoCA < 26 cutoff and under regression norms with age–education–gender (AEG), AEG + race, and AEG + race + ANART (norms fit in CN participants, 10-fold cross-validated, flagged at z < −1.5).

**Figure 3.**
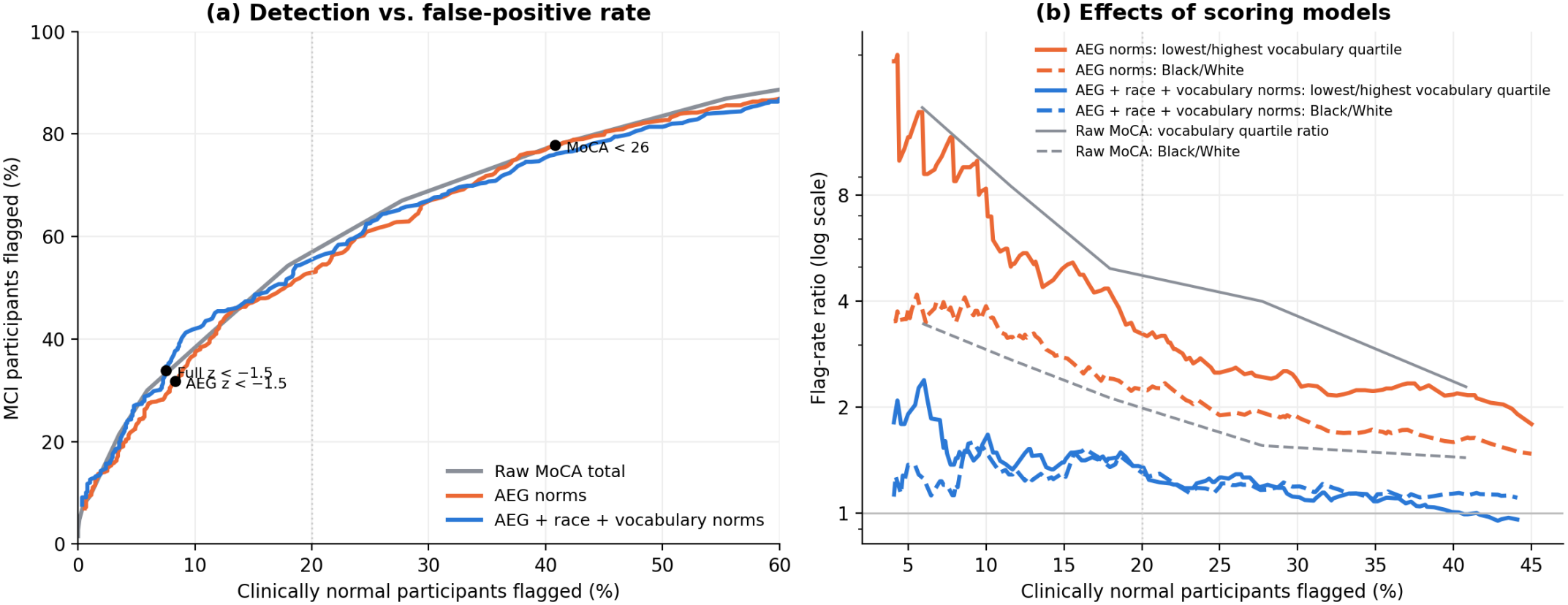
Scoring methods compared across operating points. (a) Percentage of MCI participants flagged against percentage of clinically normal participants flagged, as the threshold is varied, for the raw MoCA total, AEG norms, and AEG + race + vocabulary norms; the conventional cutoff and the z < −1.5 points are marked. (b) The ratio of CN flag rates in the lowest versus highest vocabulary quartile (solid) and in Black versus White participants (dashed), as a function of the CN flag rate, for the same three methods.

#### Demographic correction

Table 3 shows MoCA scores corrected with different residualization models that reduced the high rates of abnormal classification in CN participants. AEG regression norms fit in the CN ADNI group gave the equation MoCA = 27.0 − 0.09·age + 0.28·education + 0.65·female (residual SD 2.5), similar to the published UDS3 norms (Weintraub et al., 2018): z-scores from the two equations correlated 0.996. At z < −1.5 the norms flagged 8.3% of CN participants (Figure 2, red bars) as well as 31.8% of MCI and 85.2% of dementia participants. The low MCI rate is expected at a threshold that flags only 8% of CN participants; the raw cutoff flagged 77% of MCI participants but also 40% of CN participants. Rates varied by vocabulary quartile and race: the lowest quartile vocabulary was flagged 20.0% and the highest 2.2% (9.2x, 95% CI 4.0–41.1), while Black participants were flagged 18.9% of the time and White participants 5.1%, (3.7x, 95% CI 2.3–6.1; Table 4; Figure 2). Thus, AEG residualization converted a ∼40% CN flag rate into an ∼8% rate that fell disproportionately on low-vocabulary and Black participants. A similar pattern was found when the AEG norms were refit in 13,095 cognitively normal NACC participants (Black/White ratio 3.6; Supplementary Table S2).

**Table 3.** Hierarchical prediction of the MoCA total. β = MoCA points per SD of the predictor. Unique ΔR² educ = R² lost when education is removed from the full model. All vocabulary increments p < .001.

| **Sample** | **N** | **R<sup>2</sup> AEG** | **ΔR<sup>2</sup> race/eth** | **ΔR<sup>2</sup> vocab** | **Unique ΔR<sup>2</sup> educ** | **β educ (AEG → full)** | **β vocab** | **Black–White diff. (no vocab → vocab)** |
|---|---|---|---|---|---|---|---|---|
| CN | 880 | 0.125 | 0.051 | 0.056 | 0.027 | 0.73 → 0.49 | 0.70 | −1.46 → −0.92 |
| CN amyloid-negative | 477 | 0.149 | 0.006 | 0.054 | 0.039 | 0.82 → 0.59 | 0.68 | −0.46 → −0.07 |
| MCI | 834 | 0.129 | 0.030 | 0.082 | 0.024 | 1.02 → 0.56 | 1.09 | −1.69 → −1.39 |
| Dementia | 256 | 0.047 | 0.011 | 0.138 | 0.002 | 0.82 → 0.19 | 1.70 | 0.29 → 0.34 |
| All (DX-adjusted) | 1970 | 0.495 | 0.013 | 0.044 | 0.012 | 0.89 → 0.52 | 1.01 | −1.38 → −0.87 |

**Table 4.** Prevalence of abnormal MoCA scores by scoring method. Norms fit in CN participants (10-fold cross-validated); flagged at z < −1.5. Ratios are flag rates in the lowest vs. highest vocabulary quartile and in Black vs. White CN participants, with 2,000-resample bootstrap CIs. AUCs use the continuous score.

| **Scoring** | **CN flagged %** | **Lowest/highest vocabulary quartile (95% CI)** | **Black/White (95% CI)** | **r(score, vocabulary)** | **MCI flagged %** | **AUC CN vs MCI** | **AUC CN vs dementia** |
|---|---|---|---|---|---|---|---|
| MoCA < 26 (clinical total) | 39.5 | 2.22 (1.75–2.91) | 1.39 (1.15–1.65) | 0.35 | 76.9 | 0.758 | 0.965 |
| AEG norms | 8.3 | 9.20 (3.98–41.08) | 3.73 (2.32–6.06) | 0.29 | 31.8 | 0.743 | 0.959 |
| AEG + race | 7.4 | 5.69 (2.70–26.72) | 1.65 (0.92–2.76) | 0.24 | 34.9 | 0.752 | 0.962 |
| AEG + vocabulary | 8.0 | 1.49 (0.81–3.03) | 1.99 (1.12–3.23) | 0.00 | 31.9 | 0.739 | 0.955 |
| AEG + race + vocabulary | 7.5 | 1.48 (0.78–3.11) | 1.20 (0.58–2.08) | 0.00 | 33.9 | 0.746 | 0.958 |

#### Influence of premorbid verbal ability and race/ethnicity

Figure 2 (green and orange bars) shows the results of residualization of race/ethnicity and ANART scores. Across all participants, MoCA scores correlated 0.42 with ANART scores and 0.27 with years of education (among CN participants, 0.35 and 0.23). In hierarchical models (Table 3), age, education, and gender explained 12.5% of MoCA score variance in CN participants; race and ethnicity added 5.1%; and vocabulary added a further 5.6% (p < .001). Vocabulary accounted for twice education’s unique share, which fell to 2.7% once the ANART score was included in the model. ANART also absorbed 37% of the racial difference: the Black–White MoCA gap in CN participants fell from −1.46 to −0.92 points when ANART was added. The vocabulary increment was present in every diagnostic group but largest in dementia, where the ANART itself was lowered by disease, but less than fluid abilities (Supplement). Among the MoCA’s components, ANART scores were most strongly related to the language, naming, attention, and visuospatial/executive items and nearly unrelated to delayed recall of five words (partial r = 0.05) and orientation (0.06), the items most sensitive to Alzheimer’s disease. The MoCA itself was also the most ANART-dependent instrument in the ADNI battery: its ANART increment was 1.4 to 7.0 times that of Logical Memory, the RAVLT, and animal fluency (Supplementary Table S3).

Norms that included ANART scores, race, or both flagged about 8% of CN participants at z < −1.5, close to the 6.7% expected at that threshold under normally distributed residuals, but distributed the flags differently (Table 4; Figure 2). Adding race alone reduced the Black/White ratio to 1.7 but left the vocabulary gradient at 5.7; adding ANART alone reduced the vocabulary gradient to 1.5 but left the Black/White ratio at 2.0. Both terms together brought the two ratios to 1.5 (vocabulary) and 1.2 (race), with the CN flag rate similar in every vocabulary quartile (5.8–10.5%). Full-model z-scores were uncorrelated with ANART scores (r = 0.00), whereas AEG z-scores still correlated 0.29 with them. Residualization equalized means but not variances: the residual SD was 1.18 in the lowest quartile and 0.90 in the highest (Levene p < .001; Supplementary Table S1), so a fixed z threshold still flagged slightly more low-vocabulary participants than in a normal distribution.

The cost of demographic correction was minimal. Relative to the raw MoCA total, CN–MCI discrimination was slightly lower for normed scores: ΔAUC = −0.015 (95% CI −0.024 to −0.006) for AEG norms and −0.011 (−0.022 to −0.000) for C-norms. This difference reflected mean age, education, race, and vocabulary differences between ADNI’s CN and MCI groups. Hence, the raw score carried demographic signal between groups with prognostic information and was removed by residualization. Within demographic strata, adjustment shifted scores by similar amounts and changed discrimination little (within-quartile AUCs 0.73–0.76 for raw and adjusted scores alike). Figure 3a demonstrates this point: the three scoring methods trace nearly the same curve of MCI vs. CN classification rate, so that at any CN flag rate they detect nearly the same proportion of MCI. Figure 3b shows what differed along that curve. The AEG norms’ ANART-quartile ratio ranged from about 9 at 8% of normals flagged to about 2 at 40%, and its Black/White ratio from about 4 to about 1.6, whereas C-norms held both ratios more constant at every operating point.

Among participants diagnosed with MCI, the raw MoCA < 26 cutoff flagged 87.3% of the lowest ANART quartile but only 59.4% of the highest. AEG norms flagged 46.6% and 18.8%. Under conventional norms, then, 81.2% of diagnosed MCI cases in the highest ANART quartile were not flagged. Because the clinical diagnosis is not a proven standard, these should be understood as diagnosed cases not flagged by MoCA classification, rather than as established false negatives. ANART-adjusted MoCA norms lowered detection in the lowest quartile (46.6% → 41.1%) and raised it in the highest (18.8% → 27.1%), increasing the flagging of clinically diagnosed high-vocabulary cases that uncorrected MoCA scores missed.

#### Generality across cognitive instruments

The MMSE showed the same pattern at smaller magnitude (Supplementary Table S8). In CN participants with both tests (n = 801), MMSE scores correlated 0.25 with ANART scores and 0.19 with education (MoCA: 0.32 and 0.23), and ANART added 3.1% to the variance explained by age, education, gender, and race (vs. in MoCA: 4.4%). AEG norms for the MMSE flagged 8.9% of CN participants: 15.6% of the lowest ANART quartile and 5.3% of the highest, a ratio of 3.0 (95% CI 1.5–7.2), against 7.8 (3.4–33.1) for the MoCA in the same participants. The Black/White ratio was 1.8 (1.0–2.9), against 3.5 (2.0–5.8). Adding ANART and race reduced the MMSE ratios to 1.8 and 1.6.

#### Multidomain composite

To test whether these findings were specific to the MoCA and MMSE, we formed a composite of list memory (RAVLT learning, delayed recall, and recognition), speed and executive function (Trails A and B), and language (animal fluency and confrontation naming, n = 1,910; Supplementary Table S9), excluding Logical Memory because it defined the diagnostic groups. AEG corrected composite scores (using z < −1.5) flagged the lowest ANART quartile of CN participants 4.7 times as often as the highest (95% CI 2.2–19.3) and Black participants 4.5 times as often as White participants (2.6–8.0). C-norm scores reduced these ratios to 1.3 for vocabulary (0.6–3.3) and 1.0 for race (0.5–1.8), and raised detection of MCI in the highest ANART quartile from 21.5% to 37.6% with little change in CN–MCI discrimination (AUC 0.747 and 0.756). The ANART term accounted for the gain in detection, and the race terms for the reduced Black/White ratio. The gain in detection in those in the high ANART quartile persisted at a matched CN flag rate of 7% (23.7% vs. 37.6%; difference 95% CI 6.5–21.5 percentage points; Supplement S9). Importantly, the composite predicted progression of MCI to dementia better than the uncorrected MoCA score (C = 0.78 vs. 0.72; difference 95% CI 0.02–0.10). However, among CN participants the composite and the MoCA did not differ significantly in predicting conversion to MCI or dementia (C = 0.73 vs. 0.72; difference 0.014, 95% CI −0.046 to 0.073; n = 617, 98 converters).

#### Correspondence with the full battery

Across diagnostic groups, unadjusted MoCA scores correlated 0.79 with the full-battery composite (n = 1,908) and 0.77 with the three-domain composite (n = 1,910; Table 5). Within groups, the correlations with the full-battery composite were 0.57 in CN, 0.66 in MCI, and 0.66 in dementia participants (three-domain composite: 0.55, 0.64, and 0.58). MMSE scores correlated 0.70 with the full-battery composite across groups (n = 1,761) and 0.36, 0.47, and 0.47 within the CN, MCI, and dementia groups (three-domain composite: 0.67 across groups, n = 1,763; 0.32, 0.46, and 0.40 within groups). An MMSE of 24–30 was an entry criterion for the CN and MCI groups, and 44% of CN participants scored 30. In participants with both tests, the MoCA correlation with the full-battery composite exceeded the MMSE correlation by 0.09 across groups (95% CI 0.07–0.11) and by 0.22 (0.15–0.29), 0.18 (0.13–0.24), and 0.21 (0.11–0.31) in the CN, MCI, and dementia groups. Correlations with the full-battery composite were lower when both scores were demographically corrected: across groups, 0.75 (AEG) and 0.72 (C-norms) for the MoCA and 0.67 and 0.64 for the MMSE; among CN participants, 0.50 and 0.41 for the MoCA and 0.30 and 0.23 for the MMSE. In the 13,667 NACC assessments with all eleven measures (UDS3 does not include the MMSE), unadjusted MoCA scores correlated 0.71 with the full-battery composite (0.62 in CN and 0.62 in MCI participants) and 0.72 with the three-domain composite (0.62 and 0.64); with AEG-adjusted scores the correlations were 0.66 and 0.67.

**Table 5.** Correlations of MoCA and MMSE scores with full-battery composites, by diagnostic group and scoring method. Pearson correlations with the full-battery composite (ADNI: memory including Logical Memory, speed/executive, language, and visuospatial tests; NACC: all UDS3 test scores). Raw = unadjusted scores; AEG = age, education, and gender norms; C-norms = AEG + race/ethnicity + ANART norms (ADNI only, because NACC has no vocabulary test). The screening score and the composite received the same correction. MMSE correlations are from ADNI participants with both tests; the MMSE was not given at NACC UDS3 visits. Half-widths of the 95% confidence intervals were 0.02–0.12 in ADNI and 0.01–0.02 in NACC. — = not available.

| **Cohort and group** | **MoCA: n** | **Raw** | **AEG** | **C-norms** | **MMSE: n** | **Raw** | **AEG** | **C-norms** |
|---|---|---|---|---|---|---|---|---|
| ADNI: all groups | 1,908 | 0.79 | 0.75 | 0.72 | 1,761 | 0.70 | 0.67 | 0.64 |
| ADNI: CN + MCI | 1,687 | 0.70 | 0.65 | 0.60 | 1,555 | 0.52 | 0.47 | 0.42 |
| ADNI: CN | 870 | 0.57 | 0.50 | 0.41 | 792 | 0.36 | 0.30 | 0.23 |
| ADNI: MCI | 817 | 0.66 | 0.61 | 0.56 | 763 | 0.47 | 0.42 | 0.37 |
| ADNI: dementia | 221 | 0.66 | 0.65 | 0.63 | 206 | 0.47 | 0.45 | 0.39 |
| NACC: CN + MCI | 13,667 | 0.71 | 0.66 | — | — | — | — | — |
| NACC: CN | 9,180 | 0.62 | 0.54 | — | — | — | — | — |
| NACC: MCI | 4,487 | 0.62 | 0.57 | — | — | — | — | — |

#### Detection of low neuropsychological performance in cognitively normal participants

We next asked how well the screening tests identified CN participants in the lowest 7% of the three-domain composite, with the screening score and the composite scored in the same way (Table 6). In NACC (n = 9,267; 649 cases), the unadjusted MoCA total had an AUC of 0.87 (95% CI 0.86–0.88) against the unadjusted composite, and the AEG-corrected MoCA 0.84 (0.83–0.85) against the AEG-corrected composite; referral of the lowest-scoring 20% of participants identified 73% and 66% of cases. The higher unadjusted value reflects the age and education differences shared by the two measures. The conventional cutoff of < 26 identified 87% of unadjusted and 79% of AEG-corrected cases but flagged 35% of the CN group (specificity 69% and 68%). Low memory performance was detected less well (unadjusted AUC 0.80, 0.78–0.81; AEG-corrected 0.76, 0.74–0.78), and the MoCA Memory Index Score did no better than the total score (0.75, 0.73–0.77). Results were unchanged in participants aged 60 and over (AEG-corrected AUC 0.84 for the composite and 0.75 for memory). In ADNI (n = 871; 61 cases), the MoCA was less accurate (unadjusted AUC 0.80, 0.75–0.86; AEG-corrected 0.74, 0.67–0.80), and the MMSE was less accurate still (unadjusted 0.64, 0.56–0.72; AEG-corrected 0.60, 0.52–0.68; n = 793). In participants with both tests, the MoCA exceeded the MMSE by 0.16 (0.08–0.25) for unadjusted scores and by 0.15 (0.05–0.24) for AEG-corrected scores. With C-norms applied to both the screening test and the composite, the ADNI AUCs were 0.74 (0.67–0.80) for the MoCA and 0.62 (0.53–0.70) for the MMSE.

**Table 6.** Detection of low neuropsychological performance among cognitively normal participants by the MoCA and MMSE. Cases were CN participants in the lowest 7% of the criterion: the three-domain composite (NACC: Craft Story immediate and delayed recall and Benson figure delayed recall, Trails A and B, animal fluency and naming; ADNI: list memory, Trails A and B, animal fluency and naming) or a memory composite (NACC: Craft Story and Benson figure delayed recall; ADNI: RAVLT delayed recall and recognition). The screening score and the criterion were scored in the same way: unadjusted scores were compared with the unadjusted criterion, and “corrected” scores with the criterion given the same correction (AEG, or C-norms where indicated). AUC = area under the receiver operating characteristic curve, with bootstrap 95% confidence intervals. Sensitivity is the percentage of all criterion-defined cases detected when the lowest-scoring 15%, 20%, or 25% of participants on the screening score are referred, with tied scores apportioned. Cases were redefined under each correction, so their identities differ between rows; tied criterion scores can place slightly more than 7% of participants among the cases; and in the MMSE subsample cases were redefined among the participants with both tests. Detection of actuarial MCI and the remaining memory comparisons are given in Supplementary Table S21. MIS = Memory Index Score. NACC: CN participants aged 50–91 with follow-up; the MMSE was not given at NACC UDS3 visits. ADNI MMSE analyses include participants with both tests.

| **Cohort and criterion** | **Screening score** | **n (cases)** | **AUC (95% CI)** | **Sens. 15%** | **Sens. 20%** | **Sens. 25%** |
|---|---|---|---|---|---|---|
| NACC: composite | MoCA, unadjusted | 9,267 (649) | 0.87 (0.86–0.88) | 66 | 73 | 78 |
|  | MoCA, corrected | 9,267 (649) | 0.84 (0.83–0.85) | 56 | 66 | 72 |
| NACC: memory | MoCA, unadjusted | 9,267 (653) | 0.80 (0.78–0.81) | 52 | 59 | 65 |
|  | MoCA, corrected | 9,267 (649) | 0.76 (0.74–0.78) | 43 | 52 | 59 |
|  | MoCA-MIS, unadjusted | 9,267 (653) | 0.75 (0.73–0.77) | 42 | 52 | 60 |
| ADNI: composite | MoCA, unadjusted | 871 (61) | 0.80 (0.75–0.86) | 53 | 59 | 66 |
|  | MoCA, corrected | 871 (61) | 0.74 (0.67–0.80) | 46 | 53 | 56 |
|  | MMSE, unadjusted | 793 (56) | 0.64 (0.56–0.72) | 35 | 40 | 45 |
|  | MMSE, corrected | 793 (56) | 0.60 (0.52–0.68) | 29 | 34 | 34 |
| ADNI: composite, C-norms | MoCA, corrected | 871 (61) | 0.74 (0.67–0.80) | 39 | 51 | 57 |
|  | MMSE, corrected | 793 (56) | 0.62 (0.53–0.70) | 34 | 38 | 38 |
| ADNI: memory | MoCA, unadjusted | 871 (64) | 0.72 (0.65–0.78) | 35 | 42 | 49 |
|  | MMSE, unadjusted | 793 (57) | 0.61 (0.54–0.69) | 27 | 34 | 41 |

#### Biomarker associations and evaluation of the clinical reference standard

ANART adjustment did not change the correspondence between the MoCA and pathology in any diagnostic group (Supplement S12). Across CN and MCI participants with amyloid data (n = 1,288), the AUC for amyloid positivity was 0.622 for both AEG and ANART-inclusive z-scores (difference 0.000, 95% CI −0.009 to 0.009). The correspondence with tau and FDG uptake strengthened with clinical severity. Among CN participants, demographically corrected MoCA scores were not related to amyloid status (AUC 0.55, 95% CI 0.50–0.60) or to any other biomarker. Among MCI participants, associations were weak but significant under both AEG and C-norms (amyloid AUC 0.60; tau r = −0.21 and −0.24; FDG uptake r = 0.22 and 0.21; hippocampal volume r = 0.12 and 0.13 for AEG and C-norm z-scores, respectively). Among dementia participants, associations with tau (r = −0.46 and −0.45; n = 84) and FDG uptake (r = 0.39 under both norms; n = 197) were stronger and were likewise unaffected by ANART adjustment, whereas scores were not significantly related to amyloid status in a group in which 84% were amyloid-positive. Among CN and MCI participants, raw MoCA scores corresponded slightly more closely with amyloid status (AUC 0.642; difference from AEG z-scores 0.020, 95% CI 0.010–0.030) and with hippocampal volume (r = 0.26 vs 0.18). This advantage was consistent with a shared dependence on age: MoCA scores declined with age (r = −0.27), and age alone predicted amyloid positivity about as well as the MoCA (AUC 0.635).

Because clinical diagnosis was the reference standard, we also examined whether impairment might have been underdiagnosed in high-vocabulary participants. If so, high-vocabulary participants should have shown more pathology than low-vocabulary participants with the same diagnosis, and high-vocabulary CN participants should have converted more often. Neither pattern was found. Among CN participants, amyloid positivity (OR per SD of ANART = 0.92, 95% CI 0.76–1.11), centiloids, tau, FDG uptake, and hippocampal volume were unrelated to ANART vocabulary score, and conversion to MCI or dementia did not increase with ANART vocabulary scores (HR = 0.93, 95% CI 0.75–1.16). Among MCI participants, the same markers were likewise unrelated to ANART (amyloid positivity: OR = 0.95, 95% CI 0.78–1.16). These results provide no evidence that impairment was underdiagnosed in high-ANART participants, although they do not establish that clinical diagnosis was independent of ANART (see Supplement).

### Conversion, progression, and reversion

Table 7 shows conversion rates for 623 CN participants with follow-up (99 converters; median follow-up 6.0 years), each SD decrease in the MoCA score doubled the hazard of conversion (HR = 2.00, 95% CI 1.67–2.40). Residualized scores predicted conversion less accurately than raw scores: C = 0.72 for the raw total, 0.68 for AEG z-scores (difference −0.036, 95% CI −0.061 to −0.012), and 0.67 for the C-norm z-scores (−0.051, −0.082 to −0.021), with no significant difference between AEG and C-norms (−0.016, −0.037 to 0.004). With age entered as a covariate in the outcome model, the hazard ratio for raw scores fell from 2.00 to 1.88, and with age, education, and gender it fell to 1.86, indicating that the raw score’s advantage largely reflected age effects; the hazard ratios for AEG and C-norm scores were essentially unchanged (1.79 and 1.71). ANART scores did not predict conversion at a given MoCA score (HR = 1.04, 0.82–1.32).

**Table 7.** Prediction of conversion, progression, and reversion by raw and normed MoCA scores. HR = unadjusted hazard ratio per SD lower score (conversion, progression) or per SD higher score (reversion), from ADNI diagnoses more than 90 days after baseline. C = Harrell’s concordance index. The four-year AUC compares events within four years with four or more event-free years (n = 427, 416, and 353; 46, 126, and 55 events). One-year actuarial AUCs use neuropsychological criteria at baseline and month 12 (n = 499, 272, and 345; 110, 42, and 73 events); the progression row compares progression with stable MCI.

| **Transition** | **N (events)** | **Score** | **HR per SD (95% CI)** | **C** | **AUC, 4 years** | **AUC, one-year actuarial (95% CI)** |
|---|---|---|---|---|---|---|
| CN to MCI or dementia | 623 (99) | Raw MoCA total | 2.00 (1.67–2.40) | 0.718 | 0.737 | 0.71 (0.66–0.76) |
| CN to MCI or dementia | 623 (99) | AEG z | 1.80 (1.50–2.15) | 0.682 | 0.705 | 0.69 (0.64–0.75) |
| CN to MCI or dementia | 623 (99) | AEG + race + vocabulary z | 1.70 (1.41–2.06) | 0.666 | 0.676 | 0.68 (0.62–0.73) |
| MCI to dementia | 649 (176) | Raw MoCA total | 1.99 (1.74–2.27) | 0.720 | 0.749 | 0.67 (0.57–0.76) |
| MCI to dementia | 649 (176) | AEG z | 1.98 (1.73–2.27) | 0.718 | 0.746 | 0.68 (0.59–0.77) |
| MCI to dementia | 649 (176) | AEG + race + vocabulary z | 2.12 (1.84–2.45) | 0.719 | 0.748 | 0.68 (0.59–0.77) |
| MCI to CN (reversion) | 649 (88) | Raw MoCA total | 1.99 (1.55–2.55) | 0.684 | 0.691 | 0.69 (0.63–0.75) |
| MCI to CN (reversion) | 649 (88) | AEG z | 1.65 (1.30–2.09) | 0.644 | 0.651 | 0.70 (0.64–0.77) |
| MCI to CN (reversion) | 649 (88) | AEG + race + vocabulary z | 1.65 (1.31–2.08) | 0.642 | 0.651 | 0.71 (0.64–0.77) |

#### Scoring model and conversion in both cohorts

The advantage of unadjusted scores was examined further in CN participants of both cohorts (Supplement S17). In NACC (n = 5,518; 1,096 diagnosed with MCI or dementia within four years), unadjusted MoCA scores predicted conversion better than AEG-corrected scores (AUC 0.70 vs. 0.67; difference 0.027, 95% CI 0.020–0.035), as did the unadjusted composite (0.74 vs. 0.72; 0.024, 0.015–0.032). In ADNI (n = 617; 98 converters), the corresponding differences were 0.036 (0.013–0.058) and 0.044 (0.020–0.068). Scores corrected for education and gender but not for age lost little (0.003–0.009), and removing age from the full model recovered most of the loss (0.021–0.031). Age alone predicted conversion (AUC 0.63 in NACC and 0.65 in ADNI), and when age was entered with the score in a cross-validated model the scoring methods largely converged (MoCA: 0.70–0.71 in NACC and 0.73–0.74 in ADNI; composite: 0.73–0.74 and 0.70–0.71). This convergence is largely expected, because a normed score entered together with age carries nearly the same information as the unadjusted score entered with age. Cox models that used all follow-up gave the same pattern (NACC: n = 9,267, 1,713 converters, median follow-up 4.4 years; ADNI: n = 617, 98 converters, median 6.0 years; Supplementary Table S20): unadjusted MoCA scores had higher concordance than AEG-corrected scores (difference in C 0.025, 95% CI 0.019–0.031, in NACC; 0.036, 0.012–0.063, in ADNI), and with age in the model the differences were small (0.004, 0.0003–0.007; 0.012, −0.0002 to 0.025), so that discrimination was largely but not completely restored. There was no evidence that the scores departed from proportional hazards. With age in the model, the composite had higher concordance than the MoCA in NACC (0.707 vs. 0.684; difference 0.024, 0.015–0.032) but not in ADNI (0.738 vs. 0.738; −0.001, −0.049 to 0.046). Entering the composite together with the MoCA and age raised concordance above the MoCA and age in NACC (0.712 vs. 0.684; difference 0.028, 0.021–0.035), whereas adding the MoCA to the composite and age raised it by 0.005 (0.003–0.007). When the NACC norms were refitted in all CN participants rather than in robust controls, whose selection depends on later diagnoses, the advantage of unadjusted over AEG-corrected MoCA scores was slightly larger (0.032, 0.024–0.041). The advantage of unadjusted scores therefore largely reflected retained age-related prognostic information, age being itself a predictor of conversion, rather than better measurement of cognition.

#### Actuarial reclassification

The same held for actuarial classification of CN participants. Norms without age correction identified more of the participants who later converted than AEG norms, at nearly the same specificity (sensitivity 38% vs. 33% in NACC; difference 5.1 percentage points, 3.0–7.2; 28% vs. 20% in ADNI; 7.1, 1.0–14.0), because they classified more of the oldest participants as impaired (NACC, age 75 and over: 27% vs. 18%). In ADNI, adding ANART to the AEG actuarial norms raised sensitivity from 20% to 27% (6.1 points, 0.0–12.7) and specificity from 87% to 89%. The 15 CN participants classified as impaired only under the ANART-inclusive norms (mean ANART 47.0) converted at 53% (8 of 15), compared with 9% (2 of 22) of those classified as impaired only under AEG norms (mean ANART 28.5; Fisher exact p = .006) and 14% of the 512 classified as normal under both sets of norms. The two discordant groups differed in age (means 76.3 and 69.5 years) and in follow-up (medians 6.2 and 3.6 years). In a time-to-event comparison the difference remained (13.8 vs. 2.6 conversions per 100 person-years; log-rank p = .03; HR = 4.74, 95% CI 1.00–22.5) but was not significant after adjustment for age (HR = 2.44, 0.46–13.0). These groups were small, and ANART did not predict conversion at a given unadjusted score once age was included (OR per SD of ANART = 1.12, 0.88–1.43, with the MoCA; 1.09, 0.87–1.38, with the composite).

Table 7 also shows conversion rates for 834 MCI participants; 649 had follow-up (median 4.0 years), and 176 (27.1%) progressed to dementia a median of 2.3 years after baseline. Raw and residualized MoCA scores predicted progression equally (C = 0.72 for each; HR per SD = 1.99, 1.98, and 2.12; all C differences within ±0.002). Progression rates were similar across ANART quartiles (25.1%, 29.8%, 28.0%, and 24.4%; Table 8), although mean raw MoCA totals rose from 21.4 in the lowest quartile to 25.0 in the highest. ANART alone did not predict progression (HR = 0.90 per SD, 0.76–1.08).

**Table 8.** Progression to dementia and flag rates in MCI participants with follow-up, by vocabulary quartile. Flags at z < −1.5; full norm = AEG + race + vocabulary. Median follow-up was 4.0–4.1 years in every quartile.

| **Vocabulary quartile** | **N** | **Raw MoCA, M** | **Progressed %** | **MoCA < 26 %** | **AEG flag %** | **Full-norm flag %** | **Progressed if AEG-flagged % (n)** | **Progressed if full-norm-flagged % (n)** |
|---|---|---|---|---|---|---|---|---|
| Q1 (lowest) | 223 | 21.4 | 25.1 | 87.4 | 46.6 | 40.8 | 36.5 (104) | 39.6 (91) |
| Q2 | 191 | 23.5 | 29.8 | 72.3 | 25.1 | 28.8 | 54.2 (48) | 54.5 (55) |
| Q3 | 157 | 24.2 | 28.0 | 71.3 | 19.7 | 28.7 | 45.2 (31) | 46.7 (45) |
| Q4 (highest) | 78 | 25.0 | 24.4 | 59.0 | 16.7 | 25.6 | 53.8 (13) | 40.0 (20) |

However, at a given MoCA score participants with larger vocabularies progressed faster overall (HR = 1.30 per SD of vocabulary, 1.05–1.60, p = .014), including among amyloid-positive MCI participants (HR = 1.35, 1.05–1.73, p = .017, with age, gender, and education as covariates; with race and ethnicity added, as in the main model, HR = 1.26, 0.97–1.64, p = .08). The MMSE did not show this effect. Among the 631 MCI participants with follow-up and an MMSE score (173 progressors), ANART did not predict progression at a given MMSE total (HR = 1.08, 0.89–1.32, p = .43), whereas the MoCA association persisted in the same participants (HR = 1.31, 1.06–1.62). The MMSE was also a weaker predictor of progression than the MoCA (C = 0.66 vs. 0.72), possibly because its range was restricted by the entry criterion.

The association between ANART and MCI progression was also seen for multidomain-composite scores: higher ANART predicted faster progression (HR = 1.38 per SD, 1.13–1.69, p = .0015). ANART scores also influenced memory decline: among 464 MCI participants with three or more ADNI-MEM assessments (median follow-up 4.1 years), higher ANART at a given MoCA score predicted faster memory decline (−0.023 SD per year per SD of ANART, 95% CI −0.045 to −0.001, p = .038, against a mean decline of −0.095 SD per year; p = .04–.08 across alternative model specifications). Corresponding effects on ADNI-EF and FAQ totals tended in the same direction but did not reach significance (p = .09 and .08). However, similar ANART influences on progression were absent in CN participants (Supplement S10). In exploratory analyses stratified by amyloid status, the ANART effect on memory decline was confined to amyloid-positive MCI participants (−0.055 SD per year per SD of ANART, 95% CI −0.095 to −0.015; amyloid-negative: −0.002, −0.026 to 0.022; interaction p = .019), whereas the ANART effect on MCI progression did not differ by amyloid status (interaction p = .51; Supplement S14).

The raw MoCA < 26 cutoff flagged 75.7% of MCI participants with follow-up, including 93.2% of those who progressed. 33.4% of flagged participants progressed, whereas only 7.6% of unflagged participants progressed (adjusted HR = 5.13, 2.83–9.31). AEG norms flagged 30.2% of MCI participants; 43.4% of those flagged progressed, against 20.1% of those not flagged (HR = 2.96, 2.20–3.99), and 48.3% of all progressors were flagged. C-norms flagged 32.5%; 45.0% of those flagged progressed, against 18.5% of those not flagged (HR = 3.34, 2.47–4.51), and 54.0% of all progressors were flagged. The AEG norms and C-norms disagreed on 47 participants. The 31 flagged only by the C-norms (mean ANART 44.2 words; mean MoCA 22.5) progressed at 41.9%, close to the 45.6% rate of the 180 flagged by both. The 16 flagged only by the AEG norms (mean ANART 27.4; mean MoCA 21.2) progressed at 18.8%, similar to the rate of the 422 flagged by neither (18.5%). However, the difference between the two discordant groups did not reach significance (Fisher exact p = .19).

#### Partner-reported decline

Because clinical diagnosis draws on informant reports, we asked whether study-partner ratings of decline accounted for the association of ANART with progression. Study-partner cognitive-function ratings correlated with outcomes from 1,512 participants (636 CN, 669 MCI, 207 dementia). In MCI participants, partner-rated decline predicted progression independently of the MoCA and ANART (HR = 1.93 per SD, 95% CI 1.68–2.21), and its inclusion reduced the ANART effect at a given MoCA total from HR = 1.30 to 1.17 (95% CI 0.95–1.44). In CN participants, partner-rated decline likewise predicted conversion (HR = 1.58, 1.36–1.84). At a given MoCA total, higher ANART scores were associated with more partner-rated decline in CN participants (β = 0.09 SD per SD, 0.01–0.18, p = .037), but not significantly among MCI participants (β = 0.06, −0.03 to 0.14, p = .21).

#### Reversion of MCI (Table 7)

Eighty-eight of ADNI’s 649 MCI participants (13.6%) received a CN diagnosis at a later visit, and 67 (10.3%) were CN at their last visit. Higher MoCA scores predicted reversion (HR = 1.99 per SD, 1.55–2.55; C = 0.68), less strongly for residualized scores (C = 0.64 for both sets of norms; AEG minus raw = −0.040, −0.061 to −0.018). MCI participants with MoCA scores of 26 or above reverted at 26.6% and those scoring below 26 at 9.4%. ANART scores did not predict reversion (HR = 1.15, 0.86–1.53; at a given MoCA total, 0.91, 0.67–1.22).

#### One-year actuarial criteria (Table 7)

Among the smaller sample of 844 non-demented participants with neuropsychological data at baseline and month 12, actuarial criteria classified 499 as normal and 345 as MCI at baseline. Over one year, 22.0% of the normal group met actuarial criteria for MCI or dementia, 21.2% of the MCI group reverted to normal, and 12.2% progressed to dementia. The raw total, AEG z-scores, and the C-norms predicted each transition with similar accuracy (AUC 0.67–0.71). At a given MoCA score, ANART scores did not significantly predict any one-year transition, although the associations were in the same direction as in the longer-term clinical analyses (progression of actuarial MCI to dementia: OR = 1.41, 95% CI 0.93–2.12, 42 events; reversion: OR = 0.75, 0.55–1.03, 73 events).

### Test composition and prognosis in ADNI and NACC

In ADNI, the three-domain composite predicted progression from MCI better than MoCA scores and did not differ from it for conversion from CN (above). Among 4,542 NACC participants with MCI and follow-up (1,446 progressors; median follow-up 2.2 years), the three-domain composite of UDS3 tests predicted progression to dementia better than the MoCA (C = 0.685 vs. 0.659; difference 0.026, 95% CI 0.012–0.040; unadjusted scores) and carried most of the prognostic information when both were entered in one model (HR per SD = 1.64, 1.54–1.75, vs. 1.18, 1.11–1.26). The advantage was similar when both scores were adjusted for age, education, and gender (difference 0.019, 0.005–0.034). Among 9,046 cognitively normal NACC participants (1,531 converters; median follow-up 3.9 years), the composite also predicted conversion to MCI or dementia better than the MoCA alone (C = 0.714 vs. 0.671; difference 0.043, 0.030–0.056; AUC 0.685 vs. 0.646), whereas an equally weighted global composite of memory, naming, figure copy, and attention scores, constructed as in Hassenstab et al. (2021), did not (C = 0.676; difference 0.005, −0.009 to 0.018).

#### Composite composition

Table 9 compares prediction accuracy for composites of increasing breadth. Among MCI participants in both cohorts, memory was the strongest domain (HR per SD in a joint model: memory 2.30, Trails 1.30, and language 1.32 in ADNI; 1.84, 1.28, and 1.09 in NACC). Among MCI participants in NACC, the memory domain alone predicted progression as well as the three-domain composite (C = 0.681 vs. 0.685; difference 0.004, −0.008 to 0.017), adding Trails raised concordance to 0.692, while the global composite predicted less well than MoCA scores alone (C = 0.640 vs. 0.658 in the same participants; difference −0.018, −0.033 to −0.004). Entering the three domain scores separately, with cross-validated weights, improved prediction over memory alone in both cohorts (NACC: C = 0.700, difference 0.019, 0.013–0.026; ADNI: C = 0.789, difference 0.028, 0.010–0.047) and over the equally weighted composite in NACC (0.015, 0.007–0.022). In cognitively normal NACC participants the pattern differed: memory alone predicted conversion little better than the MoCA (C = 0.678 vs. 0.671), and adding Trails accounted for most of the composite’s advantage (C = 0.711). Once the three domains were in the model, adding the MoCA changed concordance by 0.005 or less in NACC and by non-significant amounts in ADNI. Thus, the prognostic advantage of comprehensive assessment depended on the cognitive domains assessed and how their scores were combined, rather than increasing monotonically with the breadth of the composite.

**Table 9.** Prognostic accuracy of the MoCA, cognitive domain scores, and alternative combinations of domain scores in ADNI and NACC. (Harrell’s C). Values are Harrell’s concordance for time to dementia (MCI) or to MCI or dementia (CN), from unadjusted scores. The three-domain composite is the equally weighted mean of memory, Trails, and language domain scores, each the mean of test z-scores (ADNI: list memory, Trails A and B, and animal fluency with naming; NACC: story and figure memory, Trails A and B, and animal fluency with naming). “Entered separately”: the domain scores were predictors in a Cox model, and each participant’s risk score came from a model fit without that participant (10-fold cross-validation). The global composite averages memory, naming, figure-copy, and attention domain scores as in Hassenstab et al. (2021). Differences have bootstrap 95% confidence intervals (1,000 resamples), which can differ in the third decimal from intervals given elsewhere for the same comparison because they use different resamples. † In NACC participants with MCI the global composite was available for 4,519 (1,437 progressors), in whom C for the MoCA was 0.658.

| **Predictor** | **ADNI: MCI to dementia** | **NACC: MCI to dementia** | **ADNI: CN to MCI or dementia** | **NACC: CN to MCI or dementia** |
|---|---|---|---|---|
| N (events) | 637 (172) | 4,542 (1,446) | 617 (98) | 9,046 (1,531) |
| MoCA total | 0.723 | 0.659 | 0.721 | 0.671 |
| Memory domain | 0.761 | 0.681 | 0.714 | 0.678 |
| Memory + Trails | 0.775 | 0.692 | 0.730 | 0.711 |
| Three-domain composite | 0.782 | 0.685 | 0.734 | 0.714 |
| Three domains entered separately | 0.789 | 0.700 | 0.733 | 0.715 |
| Three domains and MoCA, entered separately | 0.791 | 0.704 | 0.750 | 0.720 |
| Equally weighted global composite† | — | 0.640 | — | 0.676 |
| **Difference in C (95% CI)** |  |  |  |  |
| Composite − MoCA | 0.058 (0.023 to 0.096) | 0.026 (0.012 to 0.040) | 0.014 (−0.044 to 0.067) | 0.043 (0.030 to 0.056) |
| Composite − memory domain | 0.021 (−0.011 to 0.055) | 0.004 (−0.008 to 0.017) | 0.020 (−0.013 to 0.055) | 0.036 (0.024 to 0.046) |
| Separate domains − memory domain | 0.028 (0.010 to 0.047) | 0.019 (0.013 to 0.026) | 0.019 (−0.003 to 0.041) | 0.037 (0.027 to 0.046) |
| Separate domains − composite | 0.007 (−0.011 to 0.024) | 0.015 (0.007 to 0.022) | −0.002 (−0.017 to 0.012) | 0.001 (−0.002 to 0.004) |
| Adding the MoCA to separate domains | 0.002 (−0.008 to 0.012) | 0.004 (0.001 to 0.007) | 0.017 (−0.003 to 0.038) | 0.005 (0.003 to 0.007) |
| Global composite − MoCA† | — | −0.018 (−0.033 to −0.004) | — | 0.005 (−0.009 to 0.018) |

### Clinical and actuarial classification in ADNI and NACC

#### ADNI

Clinical–actuarial discordance was associated with ANART (Supplement S11). Among 574 participants with a clinical diagnosis of MCI and an actuarial classification, 273 (48%) performed normally by actuarial criteria; the discordance rate was 34% in the lowest ANART quartile and 65% in the highest (OR = 1.74 per SD of ANART, 95% CI 1.40–2.17, adjusted for age, education, and gender). Both clinical and actuarial classifications identified fewer participants as impaired as ANART rose (Figure 4). In the larger sample of 1,422 non-demented ADNI-1 to ADNI-4 participants with actuarial classification, the clinical MCI rate fell from 75% in the lowest ANART quartile to 50% in the highest and the actuarial MCI rate from 60% to 28% (Supplement S11). Discordant participants with clinical MCI had amyloid positivity (41%) and tau burden close to those of concordant CN participants, a lower rate of progression to dementia than concordant MCI participants (13% vs. 43%, p < .001), and more frequent reversion (22% vs. 6%, p < .001), but smaller hippocampal volumes (p < .001). Across all 844 participants with both classifications, actuarial classification corresponded better with amyloid status than clinical diagnosis (amyloid-positive: 63.5% of actuarial-MCI vs. 38.5% of actuarial-normal participants, against 53.0% vs. 38.7% for the clinical diagnosis; difference in AUC 0.056, 95% CI 0.016–0.096), with similar but non-significant differences for tau and hippocampal volume (Supplement S11).

**Figure 4.**
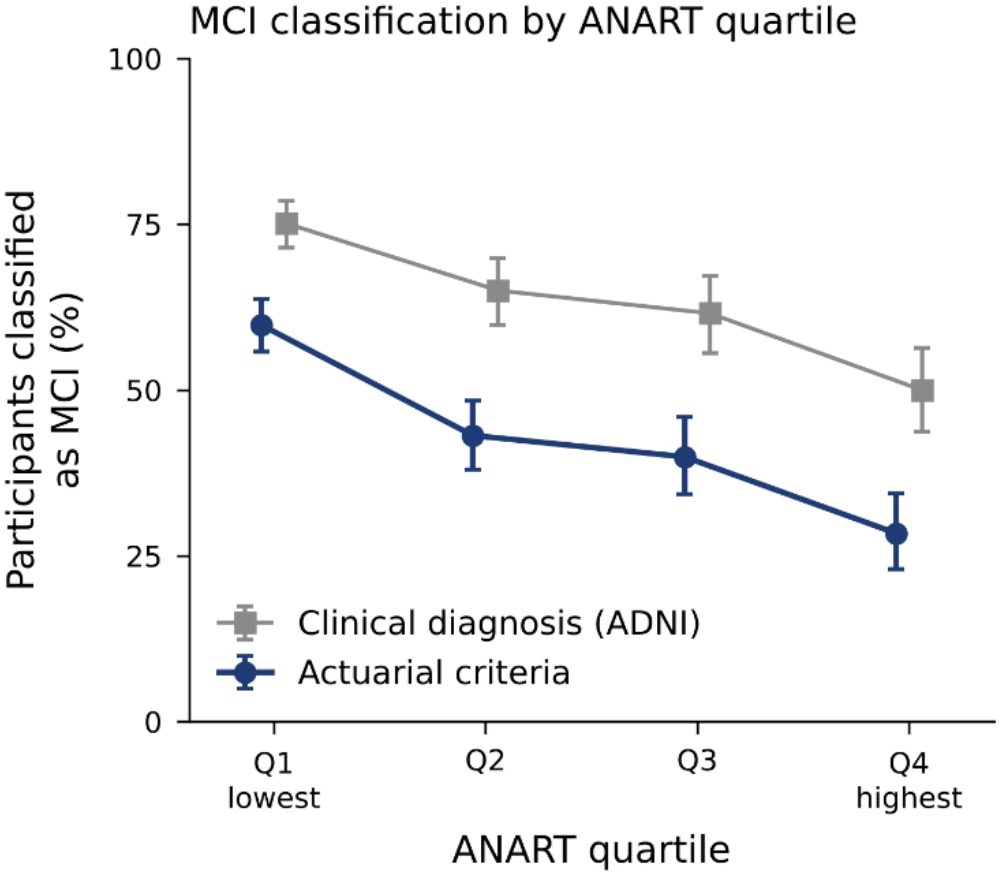
MCI classification by ANART quartile. Percentage of 1,422 non-demented ADNI-1 to ADNI-4 participants classified as MCI by the ADNI clinical diagnosis and by actuarial neuropsychological criteria (Jak/Bondi; age-, education-, and gender-adjusted norms from robust controls), by ANART quartile (cut points from robust controls). Error bars show Wilson 95% confidence intervals

#### NACC

Of the 4,542 participants with clinical MCI, 1,689 (37.2%) were normal on actuarial criteria. As in ADNI, they progressed to dementia less often than actuarial-MCI participants (18.8% vs. 39.6%; HR = 2.90 for actuarial-MCI relative to actuarial-normal participants, 95% CI 2.56–3.28, adjusted for age, gender, and education), and were more often diagnosed as cognitively normal at a later visit (34.8% vs. 12.3%). As a dichotomous predictor, the actuarial classification predicted progression less well than MoCA scores (C = 0.619 vs. 0.659). In contrast to ADNI, the clinical diagnosis corresponded better than the actuarial classification with amyloid, tau PET, and APOE ε4, but not with FDG-PET, among the 13,809 baseline assessments of participants who were cognitively normal or had MCI (12,668 participants; 1,141 contributed a CN and an MCI baseline at different visits): the difference in AUC (actuarial minus clinical) was −0.036 (95% CI −0.051 to −0.020) for amyloid (n = 3,246), −0.071 (−0.121 to −0.021) for tau PET (n = 312), −0.011 (−0.045 to 0.023) for FDG-PET (n = 738), and −0.010 (−0.019 to −0.001) for APOE ε4 (n = 12,734). The two implementations are not equivalent, however. NACC diagnoses were made with knowledge of the test scores and often biomarkers. In addition, the NACC actuarial rule lacked a list-learning test and the FAQ, and classified 14% of robust controls as impaired (Supplement S15). The advantage of clinical over actuarial classification in predicting biomarkers status were larger with the original memory pair (Craft immediate and delayed recall) and with the comprehensive eleven-measure, four-domain definition of Graves et al. (2022), which classified 19% and 26% of robust controls as impaired (Supplement S15).

#### Comparison using neuropsychological criteria alone

Because the NACC rule lacked the FAQ criterion, the ADNI classification was recomputed without it (Table 10). Thirty-six of the 844 ADNI participants had been classified as MCI by the FAQ criterion alone. Without it, 53.5% of clinical-MCI participants were normal on actuarial criteria, the proportion still rose with ANART (from 42% in the lowest quartile to 72% in the highest; OR = 1.61 per SD, 95% CI 1.31–1.99), these participants still progressed less often (14.7% vs. 44.9%) and reverted more often (20.2% vs. 6.0%), and the actuarial classification still corresponded better with amyloid status than clinical diagnosis (difference in AUC 0.044, 0.003–0.086). The opposite pattern in NACC is therefore not explained by the FAQ criterion. On the test criteria alone, 13% of ADNI and 14% of NACC robust controls were classified as MCI. With these rates nearly equal, clinical-MCI participants were still classified as normal more often in ADNI (53.5%) than in NACC (37.2%), and the correspondence with amyloid still ran in opposite directions in the two cohorts. Neither the FAQ criterion nor the effective stringency of the test criteria therefore accounts for the difference between cohorts which more likely reflected the consideration of biomarker results in NACC classification.

**Table 10.** Clinical and actuarial classification of MCI in ADNI and NACC. Actuarial MCI: two scores more than 1 SD below age-, education-, and gender-adjusted robust-control norms within a domain, or one such score in each of three domains, from six tests (ADNI: RAVLT delayed recall and recognition, naming and animal fluency, Trails A and B; NACC: Craft Story delayed recall and Benson figure delayed recall, naming and animal fluency, Trails A and B). The published ADNI rule also classifies a FAQ total above 5 as MCI; the FAQ was not available in the NACC file. Outcomes are over all available follow-up, which differed between cohorts. HR = hazard ratio for progression in actuarial-MCI relative to actuarial-normal participants with clinical MCI, adjusted for age, gender, and education. Amyloid status is the ADNI classification from PET or CSF and, in NACC, the PET or CSF finding recorded by the center within two years of baseline. AUC differences have bootstrap 95% confidence intervals (2,000 resamples; in NACC, participants were resampled). Robust controls: 353 in ADNI, 7,484 in NACC (7,135 with the six NACC tests). † Baseline assessments from 12,668 NACC participants; 1,141 contributed a CN baseline and an MCI baseline at different visits, and each assessment was matched to the biomarker finding nearest its own date.

| **Measure** | **ADNI: tests or FAQ** | **ADNI: tests only** | **NACC: tests only** |
|---|---|---|---|
| Participants (clinically CN or MCI) | 844 | 844 | 13,809† |
| Clinical MCI | 68.0% | 68.0% | 32.9% |
| Actuarial MCI | 40.9% | 36.6% | 32.0% |
| Clinical MCI, normal on actuarial criteria | 273/574 (47.6%) | 307/574 (53.5%) | 1,689/4,542 (37.2%) |
| Clinical CN, MCI on actuarial criteria | 44/270 (16.3%) | 42/270 (15.6%) | 1,566/9,267 (16.9%) |
| Robust controls classified as MCI | 13.6% | 13.3% | 13.9% |
| **Clinical MCI: actuarial-normal vs. actuarial-MCI** |  |  |  |
| Progressed to dementia | 13.2% vs. 42.9% | 14.7% vs. 44.9% | 18.8% vs. 39.6% |
| HR for progression, actuarial-MCI (95% CI) | 4.92 (3.39–7.15) | 4.26 (3.01–6.02) | 2.90 (2.56–3.28) |
| Later diagnosed CN | 22.3% vs. 5.6% | 20.2% vs. 6.0% | 34.8% vs. 12.3% |
| **Amyloid status** |  |  |  |
| N with amyloid status | 729 | 729 | 3,246 |
| Positive: clinical MCI vs. CN | 53.0% vs. 38.7% | 53.0% vs. 38.7% | 56.0% vs. 23.8% |
| Positive: actuarial MCI vs. actuarial normal | 63.5% vs. 38.5% | 63.3% vs. 40.0% | 55.2% vs. 28.7% |
| AUC, actuarial − clinical (95% CI) | 0.056 (0.016 to 0.096) | 0.044 (0.003 to 0.086) | −0.036 (−0.051 to −0.020) |

### Test selection and redundancy in actuarial classification

Because actuarial criteria count abnormal scores, their stringency depends on how many measures are examined and on how strongly those measures are correlated. Three rules were therefore compared in the 13,667 NACC baseline assessments that had all eleven measures (9,180 CN and 4,487 MCI; 7,065 robust controls; Table 11). In robust controls, AEG-adjusted Craft immediate and delayed recall correlated 0.86, and 11.4% scored below −1 SD on both, against 2.6% expected if the two scores were independent. Craft delayed and Benson figure delayed recall correlated 0.22, and 4.1% scored below −1 SD on both. Replacing Craft immediate recall with Benson delayed recall reduced the proportion of robust controls classified as MCI from 19.0% to 13.7% and improved prognostic discrimination among participants with clinical MCI (C = 0.618 vs. 0.589; difference 0.029, 95% CI 0.019–0.039). The eleven-measure definition of Graves et al. (2022) classified 25.8% of robust controls as MCI and discriminated progression less well than either six-test rule (C = 0.569; difference from the default rule 0.049, 0.038–0.059; from the original rule 0.020, 0.008–0.031). Removing Craft immediate recall from that definition lowered the rate to 18.9% and raised C to 0.593 (Supplement S15).

**Table 11.** Influence of test selection and statistical dependence on actuarial classification in NACC. All rules were applied to the 13,667 NACC baseline assessments with all eleven measures (9,180 CN, 4,487 MCI; 7,065 robust controls, of whom 5,422 were White and 1,043 Black). Six-test rules: two AEG-adjusted scores more than 1 SD below robust-control norms within a domain, or one such score in each of three domains (the memory pair named, Trails A and B, and animal fluency and naming). Graves et al. (2022): two or more such scores within one of four domains (eleven measures; Supplement S15); its three memory measures correlated 0.18 to 0.86, and the third row gives the proportion with at least two of the three below −1 SD. HR = hazard ratio for progression in actuarial-MCI relative to actuarial-normal participants with clinical MCI (n = 4,487; 1,421 progressors), adjusted for age, gender, and education. Confidence intervals for C and for differences in C are from 2,000 bootstrap resamples; those for the amyloid comparison (3,224 assessments) are from 2,000 resamples of participants. Matched rate: the cutoff of each alternative rule was lowered until it classified the same proportion of robust controls as the default rule (13.7%).

| **Measure** | **Craft immediate + Craft delayed (original)** | **Craft delayed + Benson delayed (default)** | **Graves et al. (2022) cognitive criteria** |
|---|---|---|---|
| Measures (domains) | 6 (3) | 6 (3) | 11 (4) |
| Memory-pair correlation in robust controls | 0.86 | 0.22 | 0.18 to 0.86 |
| Robust controls below −1 SD on two memory measures | 11.4% | 4.1% | 13.8% |
| Robust controls classified as MCI | 19.0% | 13.7% | 25.8% |
| White robust controls | 13.8% | 8.9% | 20.1% |
| Black robust controls | 39.7% | 33.6% | 46.1% |
| Black/White ratio | 2.9 | 3.8 | 2.3 |
| Clinical CN classified as MCI | 2,051/9,180 (22.3%) | 1,544/9,180 (16.8%) | 2,746/9,180 (29.9%) |
| Clinical MCI classified as normal | 1,585/4,487 (35.3%) | 1,674/4,487 (37.3%) | 990/4,487 (22.1%) |
| HR for progression, actuarial-MCI (95% CI) | 2.18 (1.93–2.46) | 2.84 (2.50–3.22) | 2.34 (2.01–2.73) |
| Harrell’s C for progression (95% CI) | 0.589 (0.576–0.601) | 0.618 (0.605–0.630) | 0.569 (0.559–0.579) |
| Difference in C from the default rule (95% CI) | −0.029 (−0.039 to −0.019) | — | −0.049 (−0.059 to −0.038) |
| Amyloid AUC, actuarial − clinical (95% CI) | −0.062 (−0.079 to −0.045) | −0.036 (−0.053 to −0.021) | −0.061 (−0.076 to −0.045) |
| **At a matched robust-control rate** |  |  |  |
| Cutoff (z) | −1.18 | −1.00 | −1.34 |
| Clinical MCI classified as normal | 42.9% | 37.3% | 37.9% |
| HR for progression, actuarial-MCI (95% CI) | 2.14 (1.91–2.40) | 2.84 (2.50–3.22) | 2.48 (2.19–2.80) |
| Harrell’s C for progression | 0.596 | 0.618 | 0.604 |
| Difference in C from the default rule (95% CI) | −0.022 (−0.033 to −0.011) | — | −0.014 (−0.025 to −0.002) |

#### Matched stringency

To separate test composition from effective stringency, the cutoff of each alternative rule was lowered until it classified the same proportion of robust controls as the default rule (13.7%), which required z < −1.18 for the original pair and z < −1.34 for the eleven-measure definition. At matched rates the default rule still discriminated progression better than the original pair (difference in C 0.022, 95% CI 0.011–0.033) and slightly better than the eleven-measure definition (0.014, 0.002–0.025). The rule incorporating the redundant memory pair therefore showed poorer prognostic discrimination even at matched stringency, whereas much of the lower concordance of the eleven-measure rule was recovered by increasing its stringency.

#### Demographic disparities

Requiring multiple abnormal scores did not remove the disparities left by AEG norms. Black robust controls were classified as MCI 2.9, 3.8, and 2.3 times as often as White robust controls under the original, default, and eleven-measure actuarial rules (39.7% vs. 13.8%, 33.6% vs. 8.9%, and 46.1% vs. 20.1%), ratios similar to that of the AEG-adjusted MoCA in NACC (3.6). Norms centered within race equalized these rates (default rule: 12.3% and 13.8%) but left the overall rate of each rule essentially unchanged (19.0%, 13.6%, and 26.4%; Supplement S15).

#### ADNI

The same dependence was seen in ADNI. RAVLT delayed recall and recognition correlated 0.45 in robust controls, and RAVLT delayed recall and Logical Memory delayed recall 0.21. Substituting Logical Memory delayed recall for RAVLT recognition lowered the proportion of robust controls actuarily classified as MCI from 13.1% to 10.0% and raised the hazard ratio for progression from 4.26 to 5.57 (Supplement S11). Because Logical Memory contributes to the ADNI diagnosis, this rule was not used as the primary ADNI classification.

## DISCUSSION

### Normative scoring and classification disparities

Conventional demographic norming reduced the high rate at which CN participants were flagged by the MoCA. AEG norms agreed closely with the published UDS3 norms and reduced the CN flag rate from about 40% to 8%. AEG norms, however, had flagging disparities in both race and premorbid verbal ability: the lowest ANART quartile was flagged nine times as often as the highest, and Black participants were flagged nearly four times as often as White participants. Adding ANART and race to the AEG standard norms largely removed those disparities with little change in CN-MCI discrimination. A replication using normative data from NACC showed that the AEG disparities were not peculiar to ADNI, although NACC lacks ANART and therefore lacked the ANART correction itself.

### Age correction and prognosis

Among CN participants in both cohorts, unadjusted MoCA and composite scores predicted conversion better than AEG-corrected scores, and AEG-normed actuarial criteria identified fewer of the participants who later converted than criteria that left age uncorrected. The scoring methods produced similar discrimination once age was included as a separate predictor, in logistic and in Cox models, as expected when a normed score and age together carry nearly the same information as the unadjusted score and age. The restoration was not complete: small differences favoring unadjusted scores remained, mainly in ADNI. Age-corrected scores indicate whether performance is below expectation for a person’s age, whereas prognosis also depends on age itself. These results do not favor unadjusted scores for classification, which retain the disparities described above; they indicate that prognostic models should combine a normed score with age. ANART-inclusive actuarial norms identified a small group of high-ANART CN participants who converted at a high rate (53%, vs. 9% of those classified as impaired only under conventional norms), but the difference was not significant after adjustment for age, and ANART did not add to prediction across the range of scores, so the prognostic evidence for under-identification of high-ANART participants among CN participants remains suggestive.

Residualization, whether by AEG alone or with the inclusion of race and vocabulary, produced small reductions in overall discrimination because it removed demographic differences between groups: the MCI group was on average older, less educated, and lower in vocabulary than the CN group, so uncorrected scores discriminated slightly better than scores correcting for these parameters (ΔAUC ≈ −0.01). In a cohort in which CN and MCI groups were demographically matched, this loss should be smaller, although the present data cannot show that it would disappear. The gains from demographic adjustment occurred primarily in reduced classification disparities. While AEG norms retained demographic disparities, they were reduced with C-norms that include race and vocabulary (Figure 3b). In CN participants and for MCI-to-CN reversion, both sets of norms predicted outcomes less well than the raw MoCA total (ΔC ≈ −0.04), consistent with reports that correction removes the predictive information carried by age and education differences between groups (Hessler et al., 2014; Piccininni et al., 2023).

### Race and vocabulary

Race in these models may capture differences in educational quality and test familiarity that vocabulary captures only in part. In healthy volunteers, Goldstein et al. (2024) found that the NIH Picture Vocabulary test (Gershon et al., 2014) removed about 85% of the education-adjusted Black–White MoCA difference while in ADNI the ANART removed about 40% of the Black–White MoCA difference (0.55 → 0.34 SD). The larger residual here is what a less sensitive, ceiling-bound, pronunciation-scored reading test would be expected to leave, and suggests that a better vocabulary test would contribute more to racial parity. Over-representation of Black participants among cases classified as MCI by actuarial test criteria alone has also been reported in an independent cohort (Devlin et al., 2022). These results reproduce, with a widely used screener and an independent cohort, the pattern reported with CCAB CCM scoring, in which vocabulary-inclusive norms significantly reduced Black/White differences (Woods et al., 2026).

### Generality across instruments

The dependence on premorbid verbal ability is not specific to the MoCA. MMSE scores correlate about 0.40 with irregular-word reading in healthy older adults, an association largely explained by childhood intelligence (Dykiert et al., 2016), and in ADNI the MMSE showed the same ANART gradient in classification as the MoCA, but at roughly half the magnitude. In ADNI, ANART predicted progression at identical MoCA scores, but not identical MMSE scores. Because ADNI admits CN and MCI participants only within an MMSE range of 24–30, and 44% of CN participants scored 30, that null MMSE result may reflect range restriction and the weaker prognostic value of the MMSE itself, rather than the absence of an effect. A multidomain composite of conventional neuropsychological tests also showed ANART dependence at a magnitude similar to that of the MoCA: C-norms removed the ANART gradient among CN participants and raised detection of MCI in the highest ANART quartile from 24% to 38% at a matched CN flag rate, with the ANART terms accounting for the reduced ANART gradient and the race terms for the reduced Black/White ratio (Supplement S9).

### Premorbid verbal ability and prognosis

Prognostic analyses extended the cross-sectional results. Among MCI participants in ADNI, raw, AEG, and ANART-adjusted scores predicted progression to dementia equally (C = 0.72), with effects similar to those seen in a memory-clinic cohort (AUC 0.71) (Julayanont et al., 2014) and for the MoCA-based risk score in ADNI (C = 0.72) (Wang et al., 2022). However, at a given raw MoCA total, MCI participants with larger vocabularies progressed faster, and the association disappeared when the vocabulary-adjusted score replaced the raw total. Similar effects were seen with a multidomain composite score. In addition, at a given MoCA total memory declined faster in MCI participants with higher ANART scores (compared to those with lower ANART), an effect confined in exploratory analyses to amyloid-positive participants (Supplement S14). These results suggest that in participants with larger vocabularies, a given MoCA score represented a larger deficit relative to estimated premorbid performance and a higher risk of progression. Partner-reported decline pointed the same way: its inclusion reduced the ANART effect on progression by about half, as expected if study partners detected a larger decline at a given MoCA in participants with larger vocabularies.

### Test composition and prognosis

The composite and the MoCA discriminated CN from MCI participants similarly, but the composite predicted progression from MCI to dementia better in ADNI (C = 0.78 vs. 0.72) and in NACC (C = 0.69 vs. 0.66). In ADNI the advantage was not detectable among CN participants, where there were only 98 converters (C = 0.73 vs. 0.72). Hassenstab et al. (2021) found no advantage for the UDS3 global composite compared to MoCA scores in cognitively normal NACC participants (AUC 0.66 vs. 0.64). Our results agree with theirs when the composite is constructed as in their study: a global composite giving equal weight to memory, naming, figure copy, and attention scores predicted conversion no better than the MoCA (AUC difference 0.003 within their follow-up window and −0.005 with follow-up to 2026). However, a composite of memory, Trails, and fluency and naming scores, similar to that used for ADNI analysis, predicted conversion from CN better than the MoCA in every analysis (AUC 0.69 vs. 0.65 with clinical diagnosis as the outcome), and similarly improved the prediction of progression from MCI. The prognostic advantages of comprehensive neuropsychological assessment depended on the cognitive domains assessed and how the scores were combined. Among participants with MCI, memory scores accounted for much of the prognostic advantage over the MoCA, whereas speed and executive measures contributed substantially to the prediction of conversion among cognitively normal NACC participants. Although the inclusion of additional domains in an equally weighted composite did not consistently improve prediction, entering domain scores separately improved the prediction of MCI progression over memory scores alone in both cohorts. Moreover, the MoCA provided relatively little additional prognostic information once memory, speed/executive, and language scores were available. These findings suggest that the clinical value of comprehensive neuropsychological assessment may be underestimated when its results are reduced to a single global score. Retaining domain-specific information permits cognitive profiles to be characterized independently of the relative weights that individual domains receive in prognostic models.

### Clinical and actuarial classification

These conclusions depend on the MoCA not being considered in ADNI staging. If MoCA scores contributed to the clinical diagnosis, then those scores would be part of the outcome being predicted in the analyses here. In a protocol where MoCA contributed to clinical diagnosis, then, the vocabulary gradient (Figure 2) would be baked in to diagnostic criteria; this would make the case for vocabulary-adjusted scoring even stronger. ADNI’s own criteria are not entirely vocabulary-neutral either: Logical Memory II, which influences the CN/MCI boundary, is vocabulary-loaded (Supplement), and the raw MoCA agrees with the diagnosis partly because both are displaced in the same direction. In NACC, where clinicians saw MoCA scores, 37% of participants labelled cognitively normal scored below the MoCA standard cutoff of 26 (the same proportion as in ADNI, where clinicians did not use it) so the cutoff was evidently not applied as a diagnostic rule, although an influence of MoCA scores on clinical judgment in NACC cannot be excluded. Neither classification was consistently closer to the biomarkers: in ADNI, where the clinical diagnosis follows fixed criteria and, before ADNI4, was assigned without disclosure of amyloid status, actuarial classification corresponded better with amyloid, whereas in NACC, where diagnoses are clinician or consensus judgments that included biomarkers, the clinical diagnosis corresponded better than the actuarial classification for amyloid, tau PET, and APOE ε4, although not for FDG-PET (Table 10; Supplements S11 and S15).

The clinical-MCI participants who performed normally on actuarial criteria resembled the PreMCI-Clinical subtype described by Loewenstein et al. (2012) and the cluster-derived normal group identified in ADNI MCI samples (Bondi et al., 2014; Edmonds et al., 2015) with preserved objective performance, intermediate informant-rated decline and hippocampal volume, and a low rate of progression. The present data show that this discordance is associated with high estimated premorbid verbal ability, and that the association persisted when the actuarial criteria were ANART-adjusted and when the group was restricted to participants with no actuarial test score below −1 SD (OR = 1.49 per SD of ANART; Supplement S11). In a systematic review of objective criteria for subtle cognitive decline, Thomas and Edmonds (2025) identified this pattern--a clinical rating of impairment with normal neuropsychological performance--as “Pre-MCI”, but the review did not consider estimated premorbid ability. The association should not be overstated: both clinical and actuarial classifications identified fewer impaired participants as ANART rose (Figure 4), and the absolute difference between the clinical and actuarial MCI rates was about 15 percentage points in the lowest ANART quartile and about 22 points in each of the other three. The ADNI results were largely unchanged when the FAQ criterion was removed from the actuarial rule to match the rule used in NACC (Table 10). In NACC, 37% of 4,542 MCI participants were normal on actuarial criteria; they progressed to dementia less often than the remainder (19% vs. 40%) and were more often rated cognitively normal at a later visit (35% vs. 12%), replicating the ADNI pattern in a cohort in which the association with vocabulary could not be directly tested (Supplement S15).

Pre-MCI amyloid positivity and tau burden close to those of concordant CN participants, together with smaller hippocampal volumes and less frequent progression than in concordant MCI participants, indicate a heterogeneous group that may include both early decline from a high baseline and over-diagnosis. Therefore, the biomarker checks summarized above do not establish that the clinical label is vocabulary-neutral. Whether ANART adjustment improves the identification of the individuals who will decline could not be resolved: the two norms did not differ (Supplement S11). The contrast between the composite and the actuarial criteria is instructive. Both drew on the same tests, but ANART-inclusive norms changed composite classification substantially and actuarial classification hardly at all, because the actuarial rule requires paired impairments on individual tests, several of which depend little on ANART, and discards sub-threshold deviations that a continuous composite accumulates.

### Test selection and redundancy in actuarial classification

Actuarial criteria were introduced to make classification less dependent on isolated low scores (Jak et al., 2009; Bondi et al., 2014), which are common when healthy adults complete several tests (Binder et al., 2009; Brooks et al., 2007). A rule that counts low scores nevertheless inherits the multivariate base rates of the battery to which it is applied. In NACC, three implementations that used the same cutoff on each test classified between 14% and 26% of robust controls as MCI (Table 11). Two mechanisms were involved. First, immediate and delayed recall of one story were nearly redundant, so that poor initial recall was often accompanied by poor delayed recall. Replacing immediate recall with delayed recall of different material lowered the rate among robust controls and improved prognostic discrimination, and the advantage persisted when the rules were compared at the same robust-control rate. Second, adding measures and domains without changing the cutoff lowered the effective threshold: the eleven-measure definition of Graves et al. (2022) classified a quarter of robust controls as impaired and discriminated progression less well, a loss that was largely but not entirely recovered at a matched rate. A similar dependence on the memory pair was seen in ADNI (Supplement S11). The composite analyses point to a parallel conclusion: additional measures did not consistently improve prognosis when scores were averaged (Table 9), and additional or redundant measures did not improve classification when abnormal scores were counted (Table 11). The Craft–Benson pairing was adopted on psychometric grounds after an initial analysis and requires independent validation; no search for an optimal combination of tests was undertaken.

Requiring multiple abnormal scores also did not overcome incomplete normative correction. Although the three actuarial rules differed considerably in their overall abnormality rates and prognostic discrimination, the absolute difference in abnormality rates between Black and White robust controls remained approximately 25 percentage points under each rule. With AEG norms, Black robust controls were classified as MCI two to four times as often as White robust controls under every rule, a disparity similar to that of the AEG-adjusted MoCA. Graves et al. (2022) likewise reported that actuarial criteria classified a larger proportion of non-Hispanic Black than non-Hispanic White participants as MCI among those with a consensus diagnosis of normal cognition. Norms centered within race equalized the rates but did not change the overall rate of each rule, which remained 26% for the eleven-measure definition. Incomplete normative correction produces demographic disparities, and an uncalibrated multivariate decision rule produces a high overall rate of abnormality; correcting one does not correct the other. Finally, with the robust-control rates of the ADNI and NACC test criteria brought into close agreement (13% and 14%), clinical MCI was still classified as normal more often in ADNI, and the correspondence with amyloid still ran in opposite directions. The contrasting associations with amyloid status persisted after removal of the FAQ criterion and substantial reduction of the difference in robust-control abnormality rates. Differences in clinical diagnostic procedures, cohort composition, and the cognitive measures used in actuarial classification may contribute to the remaining discrepancy.

### Implications for cognitive assessment

The present findings distinguish several complementary objectives of cognitive assessment. Absolute cognitive scores characterize current cognitive capabilities, whereas individualized normative scores estimate the extent to which performance deviates from expectations based on demographic characteristics and estimated premorbid ability. Domain-specific scores characterize the cognitive profile and provide information that may be lost when measures are aggregated into an equally weighted global score. Prediction of future deterioration constitutes a separate objective, for which cognitive measures may be combined with demographic and biological risk factors in models that assign different weights to different predictors. Finally, identification of the neuropathology responsible for impairment requires biological information that cannot be reliably inferred from cognitive scores alone.

These distinctions help explain why vocabulary-inclusive norms substantially reduced classification disparities without improving overall prediction of dementia progression or correspondence with amyloid status. Similarly, the cognitive measures most useful for characterizing an individual’s current pattern of impairment need not be those that best predict future deterioration. Cognitive assessment may therefore be better served by reporting complementary absolute, individualized normative, and domain-specific scores rather than relying exclusively on a single global measure or dichotomous classification. Where a classification is required, the abnormality rate of a multivariate rule should be calibrated empirically and its component measures chosen to be relatively nonredundant. The clinical value of a comprehensive assessment depends as much on how its measures are scored and combined as on how many are collected.

### Sensitivity of brief cognitive screens

MoCA and MMSE scores correlated strongly with full-battery composites across diagnostic groups but much less within them: among CN participants the unadjusted correlations were 0.57 and 0.36 in ADNI and 0.62 for the MoCA in NACC, and they fell further after demographic correction (Table 5). Modest correlations did not preclude useful detection of low performance. In NACC, the MoCA identified CN participants in the lowest 7% of the composite with an AUC of 0.84–0.87, although referral of the lowest-scoring 20% still missed one-quarter to one-third of them and the conventional cutoff flagged 35% of the group (Table 6). The MoCA was less sensitive to low memory performance (AUC 0.76–0.80), the domain that best predicted progression from MCI, and its memory index did not improve detection. The MoCA was less accurate in ADNI, and the MMSE was less accurate than the MoCA, although ADNI’s MMSE and memory entry criteria restricted the range of both the screening tests and the composites. These analyses have limits. Cases were defined psychometrically rather than clinically; the MoCA and the criterion tests were given at the same visit, and the ADNI MMSE a median of 33 days earlier; and NACC clinicians had access to both when assigning the CN diagnosis, which restricts the range of scores in the CN group. Within these limits, the results distinguish between discriminating clinically diagnosed groups and detecting low performance among individuals without a diagnosis, which is the task of cognitive screening.

### Limitations

ADNI participants are highly educated and predominantly White, and the CN group is psychometrically selected on the MMSE and Logical Memory II; neither the raw failure rate nor the disparities should therefore be treated as population estimates. The ANART is a ceiling-bound, pronunciation-scored irregular-word reading test that is dialect-sensitive and can itself decline with disease, so it is an imperfect proxy for premorbid verbal ability. Subgroup sizes were modest for several biomarker and prognostic analyses, and all proposed norms would require replication in an epidemiologic or independent clinical cohort before clinical use. The secondary analyses of the MMSE, the multidomain composite, longitudinal decline, and actuarial classification were not pre-specified and were not corrected for multiple comparisons. They used overlapping but different subsamples, and the mixed models require confirmation with alternative estimation. The ANART was re-administered to only seven participants at an interval of a year or more, so the stability of the premorbid estimate with advancing disease could not be examined. In NACC, clinicians had access to the MoCA and the neuropsychological battery when assigning diagnoses, the composite substituted story and figure recall for list learning, and no vocabulary measure was available. The MoCA and the battery were also repeated at NACC follow-up visits (96% of the CN participants in the detection analysis had a repeat MoCA), and clinicians saw those scores when assigning later diagnoses. Conversion and progression in NACC were therefore not independent of the predictors, and robust controls were in part selected for stable scores. The comparison of scoring models for conversion (Supplement S17) used norms fitted in the same participants and was not pre-specified. The NACC comparison of clinical and actuarial classification with biomarkers has further limitations as clinicians may have included biomarker results in clinical classifications to varying degrees. The actuarial rule, applied in NACC without a list-learning test or the FAQ, classified 14% of robust controls as impaired, close to the rate in ADNI (13%). Its memory pair was chosen after an initial analysis with Craft immediate and delayed recall, under which the differences from the clinical diagnosis were larger (Supplement S15); the comparison of rules was exploratory and has not been validated in an independent sample. Robust controls were defined by their later diagnoses, and 188 participants in the MCI progression sample contributed a later CN visit to the norms; cross-validated norms, norms fit without those participants, and norms fit in all participants who were CN at baseline gave nearly the same results (Supplement S15). Removing the FAQ criterion from the ADNI rule changed the ADNI results little (Table 10), so the FAQ does not account for the difference between cohorts; the difference in memory tests remains. In ADNI4, amyloid PET results were returned to consenting participants from mid-2023, so later diagnoses may not have been independent of amyloid status. The comparisons with amyloid were unchanged without ADNI4 participants, and the prognostic results were similar with follow-up censored at 1 July 2023, although the association of ANART with progression at a given MoCA score was then somewhat weaker (HR = 1.24, 0.99–1.55, against 1.30, 1.05–1.60; Supplement S16). The comparison of predictors with estimated weights (Table 9) was exploratory, and the weights were cross-validated within each cohort rather than validated in the other. The scoring-model comparisons among CN participants were not pre-specified, and their norms were fitted in sample, with only the outcome models cross-validated; these estimates should be regarded as exploratory.

## CONCLUSIONS

Conventional age-, education-, and gender-adjusted norms substantially reduced the prevalence of abnormal MoCA scores among cognitively normal participants but retained large classification disparities associated with vocabulary and race. Residualization with estimated premorbid verbal ability and race/ethnicity substantially reduced these disparities without materially changing overall diagnostic or prognostic discrimination or correspondence with biomarkers. Similar normative findings were obtained with the MMSE and a multidomain neuropsychological composite. Estimated premorbid verbal ability thus provided clinically relevant information for interpreting absolute cognitive scores: at equivalent MoCA and composite scores, MCI participants with higher ANART scores progressed to dementia faster. Age correction accounted for most of the loss of prognostic discrimination under demographic norming, and entering age as a separate predictor largely restored it. Among cognitively normal participants, the MoCA detected low overall neuropsychological performance moderately well and low memory performance less well, and the MMSE detected neither well.

In both ADNI and NACC datasets, multidomain neuropsychological composites predicted progression from MCI to dementia better than the MoCA, but their prognostic advantages depended on the selection and weighting of cognitive measures. Memory measures contributed most strongly to the prediction of MCI progression, whereas speed and executive measures contributed substantially to the prediction of conversion from CN in NACC. Equally weighted global composites diluted prognostic information, supporting the retention of individual cognitive domain scores.

Clinical and actuarial classifications of MCI frequently disagreed, and this disagreement was associated with estimated premorbid verbal ability in ADNI. Neither classification was more closely associated with biomarkers across cohorts. Actuarial classification was sensitive to the number, selection, and statistical dependence of their component measures. Reducing memory-test redundancy improved prognostic discrimination even at matched multivariate abnormality rates. Requiring multiple abnormal scores did not overcome demographic classification disparities associated with conventional normative adjustment.

Collectively, these findings emphasize the importance of distinguishing absolute cognitive capabilities, cognitive performance relative to individualized normative expectations, the risk of subsequent cognitive deterioration, and underlying neuropathology. No single cognitive scoring procedure or impairment classification adequately serves all four objectives. The clinical value of comprehensive neuropsychological assessment depends not only on the breadth of testing but also on how cognitive measures are selected, normed, combined, and interpreted.

## DECLARATIONS

### Ethics

Secondary analysis of de-identified ADNI and NACC data obtained under the respective data-use agreements. ADNI sites and NACC-contributing ADRCs obtained institutional review board approval and written informed consent from all participants.

### Data availability

ADNI data are available to qualified investigators at adni.loni.usc.edu; NACC data at naccdata.org. Analysis scripts are available to qualified investigators upon request.

### ADNI acknowledgment

Data collection and sharing for the Alzheimer’s Disease Neuroimaging Initiative (ADNI) is funded by the National Institute on Aging (National Institutes of Health Grant U19AG024904). The grantee organization is the Northern California Institute for Research and Education. In the past, ADNI has also received funding from the National Institute of Biomedical Imaging and Bioengineering, the Canadian Institutes of Health Research, and private sector contributions through the Foundation for the National Institutes of Health (FNIH) including generous contributions from the following: AbbVie, Alzheimer’s Association; Alzheimer’s Drug Discovery Foundation; Araclon Biotech; BioClinica, Inc.; Biogen; Bristol-Myers Squibb Company; CereSpir, Inc.; Cogstate; Eisai Inc.; Elan Pharmaceuticals, Inc.; Eli Lilly and Company; EuroImmun; F. Hoffmann-La Roche Ltd and its affiliated company Genentech, Inc.; Fujirebio; GE Healthcare; IXICO Ltd.; Janssen Alzheimer Immunotherapy Research & Development, LLC.; Johnson & Johnson Pharmaceutical Research & Development LLC.; Lumosity; Lundbeck; Merck & Co., Inc.; Meso Scale Diagnostics, LLC.; NeuroRx Research; Neurotrack Technologies; Novartis Pharmaceuticals Corporation; Pfizer Inc.; Piramal Imaging; Servier; Takeda Pharmaceutical Company; and Transition Therapeutics.

### NACC acknowledgment

The NACC database is funded by NIA/NIH Grant U24 AG072122. NACC data are contributed by the NIA-funded ADRCs: P30 AG062429 (PI James Brewer, MD, PhD), P30 AG066468 (PI Oscar Lopez, MD), P30 AG062421 (PI Teresa Gomez-Isla, MD), P30 AG066509 (PI Thomas Grabowski, MD), P30 AG066514 (PI Mary Sano, PhD), P30 AG066530 (PI Helena Chui, MD, Arthur Toga, PhD), P30 AG066507 (PI Marilyn Albert, PhD), P30 AG066444 (PI David Holtzman, MD), P30 AG066518 (PIs Lisa Silbert, MD, Kevin Duff, PhD), P30 AG066512 (PI Thomas Wisniewski, MD), P30 AG066462 (PI Scott Small, MD), P30 AG072979 (PI David Wolk, MD), P30 AG072972 (PIs Charles DeCarli, MD, Rachel Whitmer, PhD), P30 AG072976 (PI Andrew Saykin, PsyD), P30 AG072975 (PI Julie Schneider, MD, MS), P30 AG072978 (PI Ann McKee, MD), P30 AG072977 (PI Robert Vassar, PhD), P30 AG066519 (PI Joshua Grill, PhD), P30 AG062677 (PIs Brad Boeve, MD, Ronald Petersen, MD, PhD), P30 AG079280 (PI Jessica Langbaum, PhD), P30 AG062422 (PI Gil Rabinovici, MD), P30 AG066511 (PI Allan Levey, MD, PhD), P30 AG072946 (PI Linda Van Eldik, PhD), P30 AG062715 (PI Sanjay Asthana, MD, FRCP), P30 AG072973 (PI Russell Swerdlow, MD), P30 AG066506 (PIs Glenn Smith, PhD, ABPP, David Lowenstein, PhD, Ranjan Duara, MD), P30 AG066508 (PIs Stephen Strittmatter, MD, PhD, Christopher Van Dyck, MD), P30 AG066515 (PI Victor Henderson, MD, MS), P30 AG072947 (PI Suzanne Craft, PhD), P30 AG072931 (PI Henry Paulson, MD, PhD), P30 AG066546 (PIs Sudha Seshadri, MD, Gladys Maestre, MD, PhD), P30 AG086401 (PI Erik Roberson, MD, PhD), P30 AG086404 (PI Gary Rosenberg, MD), P30 AG086403 (PI Angela Jefferson, PhD), P30 AG072958 (PIs Heather Whitson, MD, Gwenn Garden, MD, PhD), P30 AG072959 (PI Jagan Pillai, MD, PhD), P30 AG092752 (Ihab Hajjar, MD, MS).

### Author contributions

Both authors contributed to study conception, design, analysis, or interpretation and approved the submitted manuscript.

### Use of artificial intelligence

Claude (Anthropic) and ChatGPT (OpenAI) were used for statistical programming, figure generation, literature identification, and editing. The authors specified the analyses, verified all code, values, and references, and take full responsibility for the content of this report.

