## Supplemental material for "Premorbid Verbal Ability and Test Composition Influence Cognitive Impairment Classification and Prognosis: ADNI and NACC"


**Data used in preparation of this article were obtained from the Alzheimer’s Disease Neuroimaging Initiative (ADNI) database (adni.loni.usc.edu). As such, the investigators within the ADNI contributed to the design and implementation of ADNI and/or provided data but did not participate in analysis or writing of this report. A complete listing of ADNI investigators can be found at: http://adni.loni.usc.edu/wp-content/uploads/how_to_apply/ADNI_Acknowledgement_List.pdf*

### SUPPLEMENTARY MATERIAL

The supplement reports conditional variance of the full norms, replication of AEG-norm disparities in NACC, ANART dependence of other ADNI tests and the Logical Memory criterion, additional biomarker tests, discordance at matched operating points, non-native English speakers, and two objections to ANART-adjusted norms. Section S8 compares the MMSE with the MoCA. Sections S9–S13 report the multidomain composite, ANART and prognosis beyond the MoCA, the comparison of clinical and actuarial classification, MoCA classification and pathology, and ANART-adjusted actuarial criteria. Sections S14–S17 report the amyloid status of the clinical groups, the NACC progression analyses, sensitivity analyses for the disclosure of amyloid results in ADNI4, and scoring-model comparisons for the prediction of conversion from normal cognition. Supplementary Table S21 gives the detection comparisons not shown in main-text Table 6. References cited in the supplement are found below or in the main text.

#### S1. Conditional variance of the full norms

Regression residualization equalizes the expected score across groups but not the spread around it. Supplementary Table S1 gives the out-of-fold mean and residual SD of the full normative model by vocabulary quartile and race. Means are near zero everywhere, as the model guarantees; the residual SD is wider at low vocabulary and in Black participants, which is why the full norms’ flag ratios in Table 4 are 1.2–1.5 rather than exactly 1.0. A heteroscedastic norm (modeling the residual SD as a function of vocabulary) would remove the remainder, at the cost of a second equation. Modeling the residual variance as a function of ANART, race, and age within each cross-validation fold, and dividing residuals by the predicted SD, reduced the lowest/highest ANART quartile ratio of CN flag rates from 1.53 to 1.14 in a re-fit with redrawn cross-validation folds (the constant-variance ratios in Table 4 are 1.48 and 1.20; flag rates were 8.6%, 6.6%, 7.3%, and 7.6% across quartiles) and the Black/White ratio from 1.17 to 0.86, with 7.5% of CN participants flagged.

| Group | N | Mean z | Residual SD | % $z < -1.5$ |
| --- | --- | --- | --- | --- |
| Q1 (lowest) | 220 | −0.02 | 1.18 | 10.4 |
| Q2 | 258 | 0.06 | 0.94 | 5.8 |
| Q3 | 218 | 0.00 | 0.98 | 6.9 |
| Q4 (highest) | 184 | −0.06 | 0.90 | 7.1 |
| Black | 159 | 0.00 | 1.10 | 8.2 |
| Other | 88 | 0.00 | 1.11 | 11.4 |
| White | 633 | 0.00 | 0.97 | 6.8 |

**Supplementary Table S1. Conditional mean and residual SD of the full normative model (AEG + race + vocabulary) in cognitively normal participants, by vocabulary quartile and race.** Out-of-fold z-scores. Levene’s test: quartiles $p < .001$; race $p = .026$.

#### S2. NACC replication of the AEG-norm disparities

To test whether the AEG-norm disparities generalize outside the ADNI normative data, AEG norms were refit from the NACC Uniform Data Set (first MoCA visit per participant, age 50–91; 13,095 cognitively normal participants, mean age 70.0, 16.1 years of education). NACC includes no vocabulary measure, so only the AEG and AEG + race models can be fit. The NACC equation (age −0.069, female +0.38, education +0.42 per year) is the published UDS3 norm applied to the larger sample, and the disparities it produces (Supplementary Table S2) match ADNI’s: at $z < -1.5$ the Black/White flag ratio was 3.6 (ADNI 3.7) and the ≤ 12 / 17+ years education ratio 2.7. Adding race reduced the Black/White ratio to 1.7 but, as in ADNI, left the education gradient in place (2.5), because the norm already contains years of education and the residual gradient reflects what years of education fails to capture. NACC clinicians see MoCA scores when assigning a diagnosis, yet 36.8% of NACC CN participants scored below 26 on MoCA, the same proportion as in ADNI (39.5%), so at the level of the CN label the MoCA does not appear to drive diagnosis in either cohort.

| Group | N | MoCA < 26, % | AEG flag, % | AEG + race flag, % |
|---|---|---|---|---|
| CN, education ≤ 12 yrs | 1704 | 67.0 | 17.0 | 14.4 |
| CN, education 13–15 yrs | 2389 | 49.6 | 8.1 | 8.0 |
| CN, education 16 yrs | 3397 | 32.3 | 5.8 | 5.9 |
| CN, education 17+ yrs | 5605 | 24.9 | 6.2 | 5.7 |
| CN, White | 9480 | 29.8 | 4.8 | 6.1 |
| CN, Black | 2235 | 59.0 | 17.1 | 10.3 |
| CN, Other | 1380 | 48.9 | 13.9 | 10.5 |
| CN, all | 13095 | 36.8 | 7.9 | 7.3 |
| MCI, all | 5853 | 82.7 | 44.1 | 46.1 |
| Dementia, all | 5617 | 97.5 | 87.2 | 89.2 |
| Black/White ratio (CN) | | 1.98 | 3.59 | 1.68 |
| ≤ 12 / 17+ years ratio (CN) | | 2.68 | 2.72 | 2.51 |

**Supplementary Table S2. NACC UDS replication of the AEG-norm flag rates without vocabulary.** First MoCA visit per participant, age 50–91. Norms fit in cognitively normal NACC participants (10-fold cross-validated) and applied to MCI and dementia participants. Cognitive status is the NACC clinician-assigned syndromic diagnosis (NACCUDSD), for which the MoCA is available to the clinician. NACC has no vocabulary measure, so the vocabulary models of Table 4 cannot be fit.

### S3. ANART dependence of the MoCA relative to the ADNI battery and of the Logical Memory criterion

The MoCA was the most vocabulary-dependent instrument in the ADNI battery (Supplementary Table S3). In CN participants, vocabulary added $\Delta R^2 = 0.056$ to the MoCA beyond age, gender, education, and race, against 0.040 for animal fluency, 0.020 for RAVLT learning, 0.015 for RAVLT delayed recall, 0.014 for Logical Memory I, and 0.008 for Logical Memory II. The same ordering held for the reduction in the Black–White difference when vocabulary entered (MoCA 0.55 to 0.34 SD; Logical Memory II 0.44 to 0.36) and for the disparities produced by AEG norms: the lowest-to-highest vocabulary quartile flag ratio was 9.2 for the MoCA against 4.0 for Logical Memory II and 2.2–3.0 for the RAVLT indices. Logical Memory II was the one measure for which education explained more unique variance than vocabulary (0.065 against 0.008), as expected of the test on which the CN group was selected with an education-adjusted cutoff. In MCI participants the memory tests’ vocabulary increments fell to 0.001–0.010 while the MoCA’s rose to 0.082: in impaired participants the memory tests measure the disease, whereas the MoCA retains its lexical component regardless.

This bears on the comparisons of MoCA classification with clinical diagnosis in the main text. Because Logical Memory II, the test on which the CN/MCI boundary turns, is itself vocabulary-loaded, the diagnosis inherits some of the raw MoCA’s vocabulary dependence, which favors the raw score in any agreement comparison. The loading is modest in ADNI: net of RAVLT delayed recall and learning and demographics ($n = 1{,}712$ CN and MCI participants), Logical Memory II retained no residual vocabulary loading beyond that of list learning (0.03 SD per SD of vocabulary, $p = .20$), whereas the MoCA retained 0.21 SD per SD ($p < .001$); both memory tests carried the same partial correlation with vocabulary given demographics (0.10–0.15 in CN participants), against 0.3 or more for list learning and story recall in unselected samples with an adaptive vocabulary test (Woods, Blank, et al., 2026; Woods, Hall, et al., 2026). Given the same MoCA score, higher vocabulary was associated with a higher probability of an MCI label (OR = 1.13, 95% CI 0.99–1.28, $p = .06$); this follows arithmetically from the criterion test being less vocabulary-loaded than the screener and does not by itself indicate clinical compensation.

The vocabulary increment was present in every diagnostic group (Table 3) and largest in the dementia group ($\Delta R^2 = 0.138$, $\beta = 1.70$ points per SD), where the ANART is itself lowered by disease (mean 32.4 words correct in dementia vs. 39.2 in CN). Thus, some part of the dementia “vocabulary effect” is disease severity measured twice.

| Measure | n | r vocab | $\Delta R^2$ vocab | Unique $\Delta R^2$ educ | B–W gap, SD (→ with vocab) | AEG Q1/Q4 ratio | AEG B/W ratio | $\Delta R^2$ vocab, MCI |
|---|---|---|---|---|---|---|---|---|
| MoCA total | 879 | 0.35 | 0.056 | 0.027 | −0.55 → −0.34 | 9.20 | 3.73 | 0.082 |
| Animal fluency | 879 | 0.31 | 0.040 | 0.031 | −0.51 → −0.34 | 2.15 | 1.73 | 0.023 |
| RAVLT learning (trials 1–5) | 879 | 0.22 | 0.020 | 0.029 | −0.29 → −0.17 | 2.20 | 1.16 | 0.009 |
| RAVLT delayed recall | 879 | 0.20 | 0.015 | 0.016 | −0.39 → −0.28 | 3.01 | 2.32 | 0.010 |
| RAVLT recognition | 876 | 0.19 | 0.013 | 0.012 | −0.42 → −0.32 | 2.73 | 1.89 | 0.004 |
| Logical Memory I | 879 | 0.23 | 0.014 | 0.060 | −0.30 → −0.20 | 3.85 | 1.41 | 0.003 |
| Logical Memory II | 879 | 0.21 | 0.008 | 0.065 | −0.44 → −0.36 | 4.01 | 2.41 | 0.001 |

**Supplementary Table S3. Vocabulary dependence of the MoCA compared with the ADNI memory and fluency tests.** CN participants (n = 876–879) unless stated. Models and norms are those of Tables 3 and 4: $\Delta R^2$ vocabulary is the increment beyond age, gender, education, race, and ethnicity; unique $\Delta R^2$ education is the loss when education is removed from the full model; the Black–White gap is the race coefficient with White as reference, in SD units of the measure; flag ratios are for $z < -1.5$ under 10-fold cross-validated age–education–gender norms. Under norms adding race and vocabulary, all quartile and race ratios fell to between 0.5 and 1.8. Logical Memory II is the test on which CN status was defined, so its within-CN range is restricted.

### S4. Additional biomarker tests

The main text summarizes the MCI biomarker checks. Supplementary Table S4 gives corresponding models in CN and dementia participants and adds entorhinal tau. No marker increased with ANART within any diagnostic label. Among amyloid-positive CN participants, centiloids, meta-temporal tau, and FDG were flat across ANART; in dementia, tau estimates were negative, consistent with ANART performance itself being affected by neocortical disease.

### S5. Discordance with clinical diagnosis at optimal and matched operating points

Total discordance between the MoCA and the clinical diagnosis changed little with adjustment. Supplementary Table S5 gives the numbers at two operating points for each scoring method: the cutoff that maximizes the Youden index for CN vs. MCI in this sample, and the cutoff that flags 20% of CN participants (close to the raw total’s Youden point). Total discordance was 30–32% at the Youden cutoffs and 32–33% at the matched cutoffs. Where the disagreement falls differed sharply: under the conventional score, normals in the lowest vocabulary quartile were flagged 3.9 times as often as those in the highest and MCI cases in the highest quartile were missed 3.0 times as often as those in the lowest; under the full norms both ratios were 1.3 and 1.3. Note that the Youden-optimal z cutoffs lie between −0.2 and −0.6, far above the conventional −1.5: the MoCA’s best trade-off against the ADNI diagnosis flags 26–38% of normals, which is why the $z < -1.5$ flag, chosen for its 8% false-positive rate, misses two thirds of MCI under every norm (Figure 3a).

| Marker | Group | N | β per SD of vocabulary (CN SD units) | 95% CI | p |
|---|---|---|---|---|---|
| B. Amyloid positivity within diagnosis | CN | 672 | OR = 0.92 | 0.76–1.11 | 0.390 |
| B. Amyloid positivity within diagnosis | Dementia | 204 | OR = 0.79 | 0.50–1.23 | 0.294 |
| C. Hippocampal volume within diagnosis (mL/L ICV) | CN | 537 | β = 0.03 | −0.02–0.07 | 0.242 |
| C. Hippocampal volume within diagnosis (mL/L ICV) | Dementia | 96 | β = 0.05 | −0.10–0.21 | 0.499 |
| F. Amyloid burden, centiloids | CN | 782 | β = −0.03 | −0.10–0.05 | 0.492 |
| F. Amyloid burden, centiloids | CN (amyloid-positive) | 230 | β = −0.01 | −0.15–0.13 | 0.903 |
| F. Amyloid burden, centiloids | Dementia | 225 | β = −0.09 | −0.28–0.10 | 0.370 |
| F. Amyloid burden, centiloids | Dementia (amyloid-positive) | 189 | β = −0.00 | −0.15–0.14 | 0.949 |
| G. Tau, meta-temporal SUVR | CN | 493 | β = 0.00 | −0.09–0.09 | 0.949 |
| G. Tau, meta-temporal SUVR | CN (amyloid-positive) | 128 | β = −0.02 | −0.25–0.22 | 0.880 |
| G. Tau, meta-temporal SUVR | Dementia | 84 | β = −0.38 | −1.33–0.57 | 0.432 |
| G. Tau, meta-temporal SUVR | Dementia (amyloid-positive) | 64 | β = −0.43 | −1.43–0.57 | 0.392 |
| G2. Tau, entorhinal SUVR | CN | 493 | β = 0.01 | −0.08–0.10 | 0.822 |
| G2. Tau, entorhinal SUVR | CN (amyloid-positive) | 128 | β = 0.03 | −0.20–0.25 | 0.803 |
| G2. Tau, entorhinal SUVR | MCI | 268 | β = 0.03 | −0.23–0.29 | 0.816 |
| G2. Tau, entorhinal SUVR | MCI (amyloid-positive) | 129 | β = −0.21 | −0.62–0.20 | 0.303 |
| G2. Tau, entorhinal SUVR | Dementia | 84 | β = −0.32 | −0.92–0.28 | 0.293 |
| G2. Tau, entorhinal SUVR | Dementia (amyloid-positive) | 64 | β = −0.34 | −0.99–0.32 | 0.303 |
| H. FDG meta-ROI (hypometabolism) | CN | 293 | β = −0.10 | −0.26–0.06 | 0.231 |
| H. FDG meta-ROI (hypometabolism) | CN (amyloid-positive) | 91 | β = 0.10 | −0.22–0.41 | 0.546 |
| H. FDG meta-ROI (hypometabolism) | Dementia | 197 | β = 0.15 | −0.15–0.44 | 0.331 |
| H. FDG meta-ROI (hypometabolism) | Dementia (amyloid-positive) | 162 | β = 0.07 | −0.24–0.38 | 0.651 |

**Supplementary Table S4. Within-label pathology tests in CN and dementia participants, and entorhinal tau in all groups.** Each marker was regressed on ANART, age, gender, education, race, and Hispanic ethnicity within the group. OR = odds ratio for amyloid positivity; β = mL/L ICV for hippocampal volume and CN standard deviations for PET markers. Amyloid-positive = ≥ 20 centiloids. MCI results are summarized in the main text.

| Scoring | Youden cutoff | CN flagged % | MCI missed % | Discordance % | CN Q1/Q4 | MCI missed Q4/Q1 | Matched cutoff (20% CN) | MCI missed % | Discordance % | CN Q1/Q4 | MCI missed Q4/Q1 |
|---|---|---|---|---|---|---|---|---|---|---|---|
| MoCA (education-adjusted) | < 25 | 26.8 | 33.7 | 30.2 | 3.85 | 3.04 | < 24 | 47.5 | 31.6 | 4.95 | 2.32 |
| AEG norms | z < −0.20 | 37.8 | 24.1 | 31.2 | 2.25 | 2.83 | z < −0.84 | 47.0 | 33.1 | 3.15 | 2.03 |
| AEG + race norms | z < −0.43 | 31.1 | 29.7 | 30.5 | 2.10 | 2.14 | z < −0.82 | 43.8 | 31.6 | 2.69 | 2.03 |
| AEG + vocab norms | z < −0.53 | 29.0 | 34.2 | 31.5 | 1.21 | 1.27 | z < −0.83 | 46.2 | 32.7 | 1.41 | 1.20 |
| AEG + race + vocab norms | z < −0.62 | 25.9 | 35.7 | 30.7 | 1.27 | 1.31 | z < −0.84 | 44.7 | 32.0 | 1.39 | 1.24 |

**Supplementary Table S5. Discordance with clinical diagnosis at each scoring method’s Youden-optimal cutoff and at a matched 20% CN flag rate.** Total discordance = (CN flagged + MCI missed) / (all CN and MCI participants), N = 1,714. Cutoffs were selected in the same sample in which they were evaluated and are therefore equally optimistic across methods. MoCA (education-adjusted) is the clinical total. The matched raw cutoff of < 24 flags 16.6% of CN participants, the nearest integer cutoff to 20%.

### S6. Non-native English speakers

ADNI began recording language background in ADNI3. Among the 877 ADNI3/4 participants asked, 175 (20.0%) had learned English as a second language. These participants were highly educated (17.1 years) and their ANART scores did not differ from native speakers’ once demographics were controlled (+0.04 words, $p = .97$), so the ANART was not artifactually low for them in this sample. Despite this, for these second-language speakers, ANART scores predicted their MoCA scores less well: among CN participants the vocabulary–MoCA correlation was 0.41 in native speakers ($n = 400$) and 0.26 in second-language speakers ($n = 123$), with vocabulary increments of 0.072 and 0.029 MoCA points per word (interaction $p = .28$). For a native speaker the ANART indexes a lifetime of English print exposure, which the MoCA’s language and naming items also draw on; for a second-language speaker it indexes reading skill acquired later and more variably. The full norms did not over-correct second-language speakers (mean $z = -0.03$ against +0.02 for native speakers; 10.6% vs. 6.8% flagged), but in a less selected population an English reading test would understate the verbal ability of such participants for reasons unrelated to cognition; an explicit second-language indicator, as in the CCAB CCM-model (Woods, Hall, et al., 2026) is the appropriate remedy and is unavailable in ADNI before ADNI3. The whole-sample vocabulary effects are diluted by this fifth of the later-phase sample, and the native-speaker estimates are the cleaner ones.

### S7. The two objections to ANART-adjusted norms

The use of vocabulary-adjusted norms raises some potential objections. First, increasing the expectation for high-vocabulary individuals may pathologize normal variation: a person whose absolute score is unremarkable is flagged for falling short of an elevated premorbid estimate. Second, lowering expectations for low-vocabulary individuals may conceal impairment: a low score is attributed to low premorbid ability rather than to decline (Stern, 2012). With respect to the high-vocabulary concern: no clinically normal participant in the upper two vocabulary quartiles was flagged by the full norms while scoring 26 or above on the raw MoCA. In other words, the norms did not flag people with unremarkable absolute scores, although whether the few high-vocabulary flags that did occur were prognostic could not be judged (12 flags in the top quartile, one conversion). Among MCI participants the corresponding flags were prognostic: 13 of the 31 flagged only by the full norms progressed to dementia (41.9%), against 18.5% of those flagged by neither set of norms (main text). With respect to the low-vocabulary concern, the concern is real but is ultimately a property of the flag threshold rather than of the vocabulary adjustment itself. Among lowest-quartile CN participants who failed the raw cutoff but were not flagged by the full norms ($n = 61$), 31% converted and 40% were amyloid-positive, against 5% and 31% of those who passed the raw cutoff, a prognostically loaded group left unflagged. But AEG norms left the same group unflagged ($n = 52$, 31% converted), and within the lowest quartile the continuous vocabulary-adjusted score retained the raw score’s full prognostic value (HR per SD = 1.93 vs. 1.98). The concealment arises from setting the threshold at $z < -1.5$, which flags 8% of CN participants rather than 40%, not from adjusting for vocabulary: at a matched flag rate, adjustment redistributes flags across vocabulary levels without removing prognostic information within them (Figure 3).

### S8. ANART dependence of the MMSE

The MMSE analyses used the 1,821 participants with a screening MMSE in the same study phase as the baseline MoCA (801 CN, 780 MCI, 240 dementia); the 148 without one were in ADNI4 (83), ADNI3 (55), and ADNI2 (10). MMSE scores were near ceiling in CN participants (mean 29.0, SD 1.2; 43.8% scored 30) and restricted by the entry criterion in MCI participants (mean 27.9, SD 1.8). The MMSE correlated with ANART scores 0.25 in CN, 0.30 in MCI, and 0.38 in dementia participants, and with education 0.19, 0.18, and 0.16. After age, education, gender, race, and ethnicity, ANART explained a further 3.1%, 4.9%, and 11.5% of MMSE variance (MoCA in the same participants: 4.4%, 9.0%, and 14.5%; all $p < .001$), and reduced the Black–White MMSE difference in CN participants from 0.31 to 0.14 points.

AEG norms fit in CN participants gave $\text{MMSE} = 28.4 - 0.017 \cdot \text{age} + 0.10 \cdot \text{education} + 0.25 \cdot \text{female}$ (residual SD 1.13). Supplementary Table S8 gives flag rates under these norms and under norms that added race, ethnicity, and ANART, with the MoCA scored in the same participants for comparison. Among MCI participants, the MMSE AEG norms flagged 42.0% of the lowest ANART quartile and 21.6% of the highest (full norms: 39.0% and 23.9%). The discrete, ceiling-bound distribution of the MMSE limits how far residualization can equalize flag rates. AUCs are shown for completeness but are not comparable between instruments, because the MMSE contributes to the definition of the diagnostic groups.

| Scoring | CN flagged % | Lowest/highest vocabulary quartile (95% CI) | Black/White (95% CI) | r(score, vocabulary) | MCI flagged % | AUC CN vs MCI | AUC CN vs dementia |
|---|---|---|---|---|---|---|---|
| MMSE ≤ 27 (raw total) | 10.6 | 3.56 (2.02–8.48) | 1.67 (0.97–2.60) | 0.25 | 36.2 | 0.696 | 0.986 |
| MMSE, AEG norms | 8.9 | 2.97 (1.54–7.16) | 1.79 (0.97–2.94) | 0.19 | 32.1 | 0.682 | 0.985 |
| MMSE, AEG + race + vocabulary | 8.6 | 1.78 (0.96–3.66) | 1.61 (0.87–2.60) | 0.00 | 31.5 | 0.680 | 0.985 |
| MoCA, AEG norms | 7.7 | 7.79 (3.38–33.07) | 3.46 (2.03–5.80) | 0.26 | 32.9 | 0.746 | 0.962 |
| MoCA, AEG + race + vocabulary | 7.1 | 1.54 (0.74–3.47) | 1.39 (0.65–2.52) | 0.00 | 34.6 | 0.748 | 0.961 |

**Supplementary Table S8. Flag rates and discrimination for the MMSE under conventional and ANART-inclusive norms, with the MoCA in the same participants.** N = 1,821 (801 CN, 780 MCI, 240 dementia). Norms fit in CN participants (10-fold cross-validated); flagged at $z < -1.5$. Ratios are CN flag rates with 2,000-resample bootstrap CIs. AUCs use the continuous score; raw MoCA total AUC CN vs MCI = 0.758 in these participants.

### S9. Multidomain composite

Baseline scores were taken from the screening or baseline visit of the same study phase as the MoCA. Each test was z-scored against CN participants (raw), or against AEG or AEG + race + vocabulary norms fit in CN participants with 10-fold cross-validation; Trails times were log-transformed and reversed, and the Boston Naming Test (ADNI-GO/2) and MINT (ADNI-3/4) were normed separately. Domain scores were means of test z-scores, and the composite was the mean of domain scores, restandardized on CN participants. The three-domain composite comprised list memory, speed/executive function, and language; the four-domain composite added story memory (Logical Memory immediate and delayed recall) and is shown for completeness, because Logical Memory contributes to the ADNI diagnosis and inflates its diagnostic accuracy. Complete data were available for 1,910 participants (871 CN, 818 MCI, 221 dementia).

The three-domain composite did not discriminate CN from MCI better than the MoCA (Supplementary Table S9; difference in AUC under full norms 0.011, 95% CI −0.013 to 0.037); however, it predicted progression better (difference in C 95% CI 0.02–0.10) and tended to correspond more closely with amyloid status (AUC 0.650 vs. 0.622; difference 0.027, −0.002 to 0.057). Normed composites, like normed MoCA scores, predicted conversion from CN less well than raw scores (C = 0.73 raw, 0.70 AEG, 0.68 full).

Contributions of ANART and race, and matched flag rates. Norms that added ANART without race reduced the lowest/highest ANART quartile ratio of the three-domain composite from 4.7 to 1.7 and raised detection of MCI in the highest ANART quartile from 21.5% to 36.6%, but left a Black/White ratio of 1.9. Norms that added race without ANART reduced the Black/White ratio to 0.9 but left the ANART ratio at 4.5 and detection at 24.7%. CN–MCI AUCs were 0.747 (AEG), 0.740 (AEG + ANART), 0.767 (AEG + race), and 0.756 (both), and concordance for progression was 0.782, 0.776, 0.787, and 0.783; the slightly higher AUC of the full norms relative to AEG norms (difference 0.009, 95% CI 0.001–0.018) therefore came from the race terms, not from ANART. With thresholds set to flag exactly 7% of CN participants under each norm, detection of MCI in the highest ANART quartile was 23.7% under AEG norms and 37.6% under the full norms for the composite (difference 95% CI 6.5–21.5 percentage points) and 15.1% and 25.8% for the MoCA (4.3–19.4), with overall MCI detection of 35.1% and 34.6% for the composite and 27.6% and 29.7% for the MoCA.

| Scoring | CN flagged % | Lowest/highest vocabulary quartile (95% CI) | Black/White (95% CI) | MCI flagged % | MCI flagged %, highest ANART quartile | AUC CN vs MCI | C, MCI to dementia |
|---|---|---|---|---|---|---|---|
| MoCA, AEG norms | 8.3 | 9.19 (4.17–37.51) | 3.80 (2.30–6.05) | 31.3 | 19.4 | 0.741 | 0.720 |
| MoCA, AEG + race + vocabulary | 7.5 | 1.48 (0.78–3.14) | 1.22 (0.60–2.13) | 33.5 | 28.0 | 0.745 | 0.721 |
| Composite (3 domains), AEG norms | 6.3 | 4.68 (2.18–19.34) | 4.47 (2.61–7.97) | 33.0 | 21.5 | 0.747 | 0.782 |
| Composite (3 domains), AEG + race + vocabulary | 7.0 | 1.34 (0.63–3.26) | 1.03 (0.46–1.80) | 33.9 | 37.6 | 0.756 | 0.783 |
| Composite (4 domains), AEG norms | 6.7 | 4.85 (2.23–20.22) | 2.44 (1.35–4.24) | 45.1 | 30.1 | 0.831 | 0.793 |
| Composite (4 domains), AEG + race + vocabulary | 7.0 | 1.22 (0.61–2.68) | 0.82 (0.34–1.51) | 47.2 | 45.2 | 0.844 | 0.791 |

**Supplementary Table S9. Flag rates, discrimination, and prognosis for the MoCA and the multidomain composites under conventional and ANART-inclusive norms.** N = 1,910. Flagged at $z < -1.5$; ratios are CN flag rates with 2,000-resample bootstrap CIs. C = Harrell’s concordance for progression of MCI to dementia (n = 637, 172 progressors). The four-domain composite includes Logical Memory, which contributes to the diagnostic classification.

### S10. ANART and prognosis beyond the MoCA

Progression at a given composite score. In Cox models of progression from MCI to dementia that included age, gender, education, race, ethnicity, and the raw score, the hazard ratio per SD of ANART was 1.38 (95% CI 1.13–1.69, $p = .0015$) at a given three-domain composite score, 1.31 (1.08–1.59, $p = .006$) at a given four-domain composite score, and 1.27 (1.03–1.57, $p = .026$) at a given MoCA total in the same 637 participants (172 progressors).

Longitudinal decline. Linear mixed models with random intercepts and slopes were fit to ADNI-MEM and ADNI-EF scores and FAQ totals from the baseline MoCA visit to eight years, in participants with at least three assessments spanning 1.5 years or more. Fixed effects were time, the baseline raw MoCA total, ANART, age, gender, education, race, and ethnicity, and their interactions with time. In MCI participants, higher ANART at a given MoCA total predicted faster decline in ADNI-MEM ($n = 464$; −0.023 SD per year per SD of ANART, 95% CI −0.045 to −0.001, $p = .038$; mean slope −0.095), with similar but non-significant effects for ADNI-EF ($n = 463$; −0.018, −0.038 to 0.003, $p = .09$; mean slope −0.056) and FAQ totals ($n = 521$; +0.17 points per year, −0.02 to 0.36, $p = .08$; mean slope +1.04). When the ANART-adjusted z-score replaced the raw total, the ANART-by-time terms were −0.010, −0.008, and +0.01 ($p = .36$, .44, and .89). In CN participants no ANART-by-time term was significant ($p \geq .14$). Baseline raw, AEG, and ANART-adjusted MoCA scores predicted rates of decline similarly (ADNI-MEM in MCI: $z = 5.4$, 5.4, and 6.0). The ADNI-MEM estimate was stable across specifications: −0.023 ($p = .041$) with correlated random intercepts and slopes fit by REML, −0.022 ($p = .059$) with uncorrelated random effects, −0.024 ($p < .001$) with random intercepts only, and −0.020 ($p = .076$) for per-participant least-squares slopes; the corresponding ADNI-EF estimates were −0.018, −0.017, −0.014, and −0.022 ($p = .09$, .11, .03, and .06). The loss of the ANART-by-time term when the ANART-adjusted score is entered is in part a reparameterization: it shows that the adjusted score carries the ANART information, not that it predicts decline more accurately. The UW composite scores were available only through 2023.

### S11. ADNI clinical diagnosis compared with actuarial classification

Actuarial (Jak/Bondi) classification followed the implementation used for the one-year analyses: impairment ($z < -1$ against age-, education-, and gender-adjusted norms from robust controls) on two measures within one of three domains, or on one measure in each domain, or an FAQ total above 5. It was available at the MoCA baseline for 844 non-demented participants (Supplementary Table S11). Among participants with a clinical diagnosis of MCI, those with normal actuarial performance had higher ANART scores than those meeting actuarial criteria (39.6 vs. 35.9 words; $d = 0.41$, $p < .001$) but similar education (16.3 vs. 16.2 years); the proportion with normal actuarial performance was 34%, 47%, 58%, and 65% across ANART quartiles. Their hippocampal volumes were smaller than those of concordant CN participants (age- and gender-adjusted difference −0.22, $p < .001$) and larger than those of concordant MCI participants (+0.36, $p < .001$). In the larger sample that included ADNI-1 (938 participants with clinical MCI), the corresponding proportions were 27%, 40%, 47%, and 55% (OR = 1.71 per SD of ANART, 1.44–2.04), and the gradient persisted when the actuarial criteria used ANART-inclusive norms (OR = 1.47, 1.25–1.73). The six measures were AVLT 30-minute delayed recall and recognition (memory), confrontation naming and animal fluency (language), and Trails A and B (attention/executive function). Robust controls were participants who were CN at baseline, had at least one later diagnosis, and were never diagnosed with MCI or dementia.

| Characteristic | CN clinical, CN actuarial | CN clinical, MCI actuarial | MCI clinical, CN actuarial | MCI clinical, MCI actuarial |
| --- | --- | --- | --- | --- |
| N | 226 | 44 | 273 | 301 |
| ANART correct /50, M | 40.8 | 38.3 | 39.6 | 35.9 |
| MoCA, M | 25.9 | 24.1 | 24.4 | 22.0 |
| Amyloid elevated, % of tested | 35.5 (n=203) | 57.1 (n=35) | 41.1 (n=241) | 64.4 (n=250) |
| Meta-temporal tau SUVR, M | 1.24 (n=56) | 1.15 (n=9) | 1.24 (n=70) | 1.38 (n=71) |
| Hippocampal volume, per liter ICV, M | 5.29 | 5.15 | 5.11 | 4.67 |
| Partner ECog, M | 1.16 | 1.26 | 1.52 | 1.93 |
| Converted or progressed, % | 20.4 | 31.8 | 13.2 | 42.9 |
| Reverted to CN, % | — | — | 22.3 | 5.6 |
| MoCA flagged, AEG norms, % | 4.4 | 11.4 | 15.4 | 42.9 |
| MoCA flagged, AEG + race + vocabulary, % | 7.1 | 9.1 | 17.2 | 46.2 |

**Supplementary Table S11. Characteristics of participants by ADNI clinical diagnosis and actuarial classification.** N = 844 non-demented participants with baseline and month-12 neuropsychological data in the same study phase as the MoCA. Converted or progressed = any later diagnosis of MCI or dementia (clinical CN) or of dementia (clinical MCI). MoCA flags at $z < −1.5$.

Within the clinical-MCI, actuarial-normal group (n = 273; 36 progressors), a flag under the ANART-inclusive MoCA norms was associated with progression (23.4% vs. 11.1%; HR = 2.20, 95% CI 1.08–4.48) whereas a flag under AEG norms was not (16.7% vs. 12.6%; HR = 1.40, 0.61–3.19). This contrast was not robust: after adjustment for age, gender, and education the hazard ratio was 2.00 (0.97–4.11, $p = .06$), it rested on eight participants flagged only by the ANART-inclusive norms (four progressed) and three flagged only by the AEG norms (none progressed), and the continuous scores did not differ in concordance (0.71 vs. 0.70; difference 0.012, −0.012 to 0.041).

The same analysis with the three-domain composite gave no clearer result (n = 265 with composite scores; 35 progressors). Few participants in this group were flagged on the composite (8 under AEG norms, 16 under the full norms), and neither flag predicted progression (adjusted HR = 1.50, 95% CI 0.35–6.36, and 1.85, 0.56–6.15). Continuous scores predicted progression under either norm (composite: HR per SD lower = 1.95, 1.23–3.09, and 2.25, 1.39–3.66; MoCA: 1.65, 1.19–2.30, and 1.71, 1.25–2.32), with no difference in concordance between norms (composite 0.720 vs. 0.722; difference 0.002, −0.055 to 0.057). Among the 99 amyloid-positive members of the group (19 progressors), MoCA flags predicted progression under both norms (AEG: HR = 3.79, 1.10–13.08; full: HR = 5.49, 1.67–18.02), again without evidence of a difference between them.

The association with ANART did not depend on the actuarial rule. When the group was restricted to clinical-MCI participants with no actuarial test score below −1 SD and an FAQ total of 5 or less, as in the Pre-MCI-Clinical definition of Loewenstein et al. (2012), 112 of 574 participants (19.5%) qualified, and the proportion rose from 13.4% in the lowest ANART quartile to 26.8% in the highest (OR = 1.49 per SD of ANART, 95% CI 1.14–1.95, $p = .004$, adjusted for age, education, and gender); in the larger ADNI-1 to ADNI-4 sample the corresponding values were 145 of 938 (15.5%), 9.7% and 24.6%, and OR = 1.61 (1.27–2.05). In that larger sample (n = 1,422 non-demented participants), the clinical MCI rate was 75.1%, 65.0%, 61.6%, and 50.0% across ANART quartiles and the actuarial MCI rate 59.8%, 43.1%, 39.9%, and 28.4% (Figure 4), a difference of 15.3 percentage points (95% CI 11.4–19.2) in the lowest quartile and 21.9, 21.6, and 21.6 points in the other three (lowest quartile vs. the rest, $p = .018$).

Among the 844 participants, 68.0% were MCI by clinical diagnosis and 40.9% by actuarial criteria. Amyloid positivity (n = 729) was 53.0% in clinical-MCI and 38.7% in clinical-CN participants (OR = 1.79), and 63.5% in actuarial-MCI and 38.5% in actuarial-normal participants (OR = 2.78). The AUC for amyloid status was 0.563 for the clinical and 0.619 for the actuarial classification (difference 0.056, 95% CI 0.016–0.096), and with both in one logistic model the odds ratios were 1.29 (0.92–1.81) for the clinical and 2.56 (1.85–3.55) for the actuarial classification. In the larger ADNI-1 to ADNI-4 sample (n = 739 with amyloid status) the difference in AUC was 0.051 (0.012–0.087). Differences in the same direction for meta-temporal tau (standardized difference 0.43 vs. 0.32; n = 206) and hippocampal volume (−0.56 vs. −0.47; n = 838) were not significant, and the two classifications were independently associated with hippocampal volume (clinical −0.31 SD, actuarial −0.46 SD; both $p < .001$).

**Actuarial rule without the FAQ.** To match the rule that could be applied in NACC (Supplement S15; main-text Table 10), the ADNI classification was recomputed from the six test scores alone. Thirty-six of the 844 participants (34 with clinical MCI) had been classified as MCI by the FAQ criterion alone. Without it, 36.6% of participants were MCI by actuarial criteria, and 307 of the 574 clinical-MCI participants (53.5%) were normal on them, rising from 41.7% in the lowest ANART quartile to 71.8% in the highest (OR = 1.61 per SD of ANART, 95% CI 1.31–1.99, adjusted for age, education, and gender). These participants progressed to dementia less often than actuarial-MCI participants (14.7% vs. 44.9%; HR for actuarial-MCI = 4.26, 3.01–6.02, adjusted for age, gender, and education, against 4.92, 3.39–7.15, with the FAQ criterion) and were more often diagnosed as CN at a later visit (20.2% vs. 6.0%). Amyloid positivity was 63.3% in actuarial-MCI and 40.0% in actuarial-normal participants (AUC 0.607), so that the actuarial classification still corresponded better with amyloid status than the clinical diagnosis did (difference in AUC 0.044, 0.003–0.086; n = 729). In the discordant cells, 43.6% of clinical-only MCI (n = 266) and 58.8% of actuarial-only MCI participants (n = 34) were amyloid-positive ($p = .10$). Among the 353 ADNI robust controls, 13.3% met the test criteria for MCI (13.6% with the FAQ criterion).

**Alternative memory pair.** RAVLT delayed recall and recognition come from the same list-learning task: their AEG-adjusted scores correlated 0.45 in robust controls, and 6.2% of robust controls scored below −1 SD on both, against 2.0% expected if the two scores were independent. When Logical Memory II delayed recall replaced RAVLT recognition (r = 0.21 with RAVLT delayed recall; 2.6% of robust controls below −1 SD on both, 2.4% expected), the test criteria classified 10.0% rather than 13.1% of robust controls as MCI (n = 350 with a Logical Memory score), 43.9% rather than 53.5% of clinical-MCI participants were normal on actuarial criteria, and the hazard ratio for progression in actuarial-MCI relative to actuarial-normal participants rose from 4.26 (3.01–6.02) to 5.57 (3.67–8.43). The association of actuarial-normal status with ANART remained (OR = 1.33 per SD, 1.08–1.63), and the difference in AUC for amyloid status (actuarial minus clinical) was 0.062 (0.025–0.100). Because Logical Memory II contributes to the ADNI diagnosis (it was below −1 SD in 80.3% of clinical-MCI and 17.4% of CN participants), agreement with the clinical diagnosis is partly circular under this rule, and it was not used as the primary ADNI classification.

### S12. MoCA classification and pathology

Across CN and MCI participants with amyloid data (n = 1,288; 40.6% amyloid-positive), the AUC for amyloid positivity was 0.642 for the raw MoCA total, 0.622 for AEG z-scores, and 0.622 for AEG + race + vocabulary z-scores (full minus AEG: 0.000, 95% CI −0.009 to 0.009); within CN participants the values were 0.581, 0.548, and 0.546, and within MCI participants 0.611, 0.597, and 0.599. In MCI participants, 64.9% of those flagged by AEG norms and 47.9% of those not flagged were amyloid-positive (OR = 2.01), against 61.8% and 48.8% for the full norms (OR = 1.70); in CN participants neither flag was associated with amyloid status (34.1% vs. 28.7%, $p = .49$; 36.7% vs. 28.5%, $p = .25$). In MCI participants, meta-temporal tau correlated −0.21 with AEG z-scores and −0.24 with full-norm z-scores (n = 268), and the age- and gender-adjusted partial correlations with hippocampal volume were 0.15 and 0.16 (n = 803). The MCI participants flagged only by the full norms (n = 38) had lower amyloid positivity (39% of 28 tested) but higher tau (1.55) and a higher progression rate (41.9%) than those flagged only by AEG norms (n = 20; 58% of 12 tested; tau 1.19; 18.8%); these cells are too small to support a conclusion. Results at raw cutoffs from 22 to 27 were similar (amyloid OR 1.6–2.2 in both groups).

### S13. ANART-adjusted actuarial criteria

The actuarial criteria were recomputed with norms that added ANART (linear and quadratic), and ANART plus race and ethnicity, to age, education, and gender, in the 1,422 non-demented participants with ANART scores across ADNI-1 through ADNI-4 (484 CN, 938 MCI; 353 robust controls). In robust controls ANART added little variance to the memory measures (AVLT delayed recall 0.3%, recognition 0.1%) and more to naming (2.7%), animal fluency (3.3%), and Trails B (2.0%). Classification changed for 28 participants with ANART-inclusive norms and 41 with ANART and race. Rates of actuarial MCI were unchanged (clinical CN: 15.7%, 15.5%, and 16.5% under AEG, AEG + ANART, and AEG + race + ANART norms; clinical MCI: 62.9%, 62.2%, and 63.0%), as were associations with amyloid status (OR = 2.63, 2.87, and 2.50), dementia at the last visit (46% vs. 13% in every model), and one-year reversion (18.4%, 18.7%, and 18.9%). The Black/White ratio of actuarial MCI among CN participants was 1.81 (95% CI 0.88–3.00) under AEG norms and 1.16 (0.39–2.13) with ANART and race, based on 37 Black CN participants. The actuarial criteria, which rest on paired impairments in tests with modest ANART dependence, were therefore much less sensitive to the choice of norm than the MoCA or the composite.

### S14. Amyloid status of the clinical groups

Amyloid status (ADNI classification from PET or CSF) was available for 671 of 879 CN participants (76.3%), 617 of 834 MCI participants (74.0%), and 204 of 256 dementia participants (79.7%). It was negative in 70.9% of CN, 46.8% of MCI (95% CI 42.9–50.8), and 15.7% of dementia participants (11.3–21.3). Site clinicians attributed MCI to Alzheimer’s disease in 779 of 834 MCI participants (93.4%) and dementia to Alzheimer’s disease in 254 of 256 (99.2%); of the 583 participants with MCI attributed to Alzheimer’s disease and known amyloid status, 272 (46.7%) were amyloid-negative. Among the 720 MCI participants with amyloid PET within one year of the MoCA visit, the proportion classified amyloid-positive depended on the centiloid threshold: 58.8% at $\geq 12$, 52.5% at $\geq 20$, 49.7% at $\geq 27$, 44.7% at $\geq 37$, and 38.3% at $\geq 50$ centiloids.

Amyloid-negative ($n = 289$) and amyloid-positive ($n = 328$) MCI participants did not differ in ANART scores (38.0 vs. 37.7, $p = .70$) or education, but amyloid-negative participants were younger (70.1 vs. 72.9 years), had higher MoCA totals (23.9 vs. 22.5) and larger hippocampal volumes (5.14 vs. 4.72 mL/L), were more often normal on actuarial criteria (61.5% vs. 38.1%), progressed to dementia less often (10.5% vs. 43.6%; HR for amyloid positivity = 6.23, 95% CI 4.07–9.55, adjusted for age, gender, and education), and reverted to CN more often (19.5% vs. 7.9%). ADNI-MEM scores declined by 0.02 SD per year in amyloid-negative participants and by a further 0.17 SD per year in amyloid-positive participants.

At a given raw MoCA total, the hazard ratio for progression per SD of ANART was 1.41 (0.76–2.58; 27 progressors) in amyloid-negative and 1.26 (0.97–1.64; 127 progressors) in amyloid-positive MCI participants, with no evidence of a difference (ratio of hazard ratios 1.16, 0.74–1.84, $p = .51$). For ADNI-MEM decline at a given MoCA total, the ANART-by-time term was −0.002 SD per year (−0.026 to 0.022, $p = .88$; $n = 193$) in amyloid-negative and −0.055 (−0.095 to −0.015, $p = .007$; $n = 210$) in amyloid-positive participants, and the three-way interaction of ANART, time, and amyloid status in the pooled model was −0.051 (−0.094 to −0.008, $p = .019$). These stratified analyses were not pre-specified and are reported as exploratory.

### S15. NACC: the MoCA, composite scores, and actuarial classification as predictors of progression

The NACC analyses used, for each participant aged 50–91, the first in-person UDS3 visit (form version 3.0) with a MoCA total and at least one later visit with a diagnosis. Progression from MCI was defined as a later diagnosis of dementia, and conversion from CN as a later diagnosis of MCI or dementia. A three-domain composite paralleling the ADNI composite was computed as the mean of memory (Craft Story immediate and delayed paraphrase recall and Benson figure delayed recall, in place of the list-learning measures available in ADNI), speed/executive (Trails A and B, log time, reversed; participants unable to complete a trail for cognitive reasons were assigned the maximum time), and language (animal fluency and the Multilingual Naming Test, MINT) scores. Scores were standardized to robust controls (7,484 participants who were cognitively normal at baseline and at every later visit) or to age-, education-, and gender-adjusted (AEG) norms fit in that group. A four-domain composite added number span, vegetable and letter fluency, and Benson figure copy. Actuarial MCI was defined as two AEG-adjusted scores below −1 SD within a domain, or one in each of the three domains, on six tests (Craft delayed recall and Benson figure delayed recall, Trails A and B, animal fluency, and MINT); the Functional Activities Questionnaire was not available in the data file. Craft delayed recall was paired with Benson figure delayed recall rather than with Craft immediate recall because immediate and delayed story recall were nearly redundant; the original pairing and a comprehensive eleven-measure definition are compared with this rule at the end of the section.

Among 4,542 participants with clinical MCI (1,446 progressors; median follow-up 2.2 years), the three-domain composite predicted progression to dementia better than the MoCA (Supplementary Table S12; difference in C = 0.026, 95% CI 0.012–0.039; with AEG-adjusted scores 0.019, 0.005–0.034), and with both in one model the hazard ratios per SD were 1.64 (1.54–1.75) for the composite and 1.18 (1.11–1.26) for the MoCA. The memory domain alone gave C = 0.681, speed/executive 0.611, and language 0.596 (MINT alone 0.555), and the four-domain composite did not differ from the MoCA. Dichotomous classifications predicted less well than continuous scores (MoCA < 26: C = 0.575; AEG-adjusted MoCA z < −1.5: 0.620; actuarial MCI: 0.619; actuarial MCI minus the continuous MoCA total −0.040, −0.055 to −0.024). Of the clinical-MCI participants, 1,689 (37.2%) were actuarial-normal; they progressed less often than actuarial-MCI participants (18.8% vs. 39.6%; HR = 2.90, 2.56–3.28, adjusted for age, gender, and education) and were more often diagnosed as cognitively normal at a later visit (34.8% vs. 12.3%).

| Predictor | C | HR per SD (95% CI) | Adjusted HR (95% CI) |
| --- | --- | --- | --- |
| MoCA total | 0.659 | 1.63 (1.55–1.71) | 1.77 (1.68–1.87) |
| Three-domain composite | 0.685 | 1.83 (1.75–1.92) | 1.92 (1.83–2.02) |
| Four-domain composite (n = 4,487) | 0.658 | 1.62 (1.54–1.69) | 1.69 (1.61–1.78) |
| MoCA, AEG z | 0.662 | 1.67 (1.59–1.75) | 1.70 (1.62–1.79) |
| Three-domain composite, AEG z | 0.682 | 1.79 (1.71–1.88) | 1.84 (1.76–1.93) |
| Number of impaired tests (0–6) | 0.662 | 1.73 (1.64–1.82) | 1.75 (1.66–1.84) |
| Actuarial MCI (yes/no) | 0.619 | 1.66 (1.56–1.76) | 1.67 (1.57–1.78) |

**Supplementary Table S12. Prediction of progression from MCI to dementia in NACC (n = 4,542; 1,446 progressors).** C = Harrell’s concordance. Hazard ratios are per SD of poorer performance; adjusted hazard ratios include age, gender, and education. Unless marked AEG, scores were standardized to robust controls.

For conversion from cognitively normal, we first followed the design of Hassenstab et al. (2021): participants with a global CDR of 0 at their first MoCA visit, conversion defined as a later CDR above 0, visits through August 2019, and a global composite averaging memory (Craft immediate and delayed recall, Benson delayed recall), language (MINT), visuospatial (Benson copy), and attention (Trails A and B, number span forward and backward) domain scores standardized to non-converters. The global composite did not differ from the MoCA within that window, with follow-up extended to 2026, or with clinical diagnosis as the outcome, whereas the three-domain composite was better in each case (Supplementary Table S13). The sample is not identical to theirs (5,060 vs. 6,230 participants), in part because the present data file is the NACC commercial-use file and complete test data were required. No age restriction was applied in the conversion analyses (in the sample with clinical diagnosis as the outcome, mean age 69.8 years, SD 10.6; 95.6% aged 50–91).

| Design | n (converters) | MoCA AUC | Global composite AUC (difference, 95% CI) | Three-domain composite AUC (difference, 95% CI) |
| --- | --- | --- | --- | --- |
| CDR 0 to CDR > 0, visits through August 2019 | 5,060 (754) | 0.682 | 0.685 (0.003, −0.017 to 0.023) | 0.710 (0.028, 0.010 to 0.046) |
| CDR 0 to CDR > 0, all visits to 2026 | 9,138 (2,365) | 0.622 | 0.617 (−0.005, −0.017 to 0.008) | 0.645 (0.023, 0.012 to 0.035) |
| Normal to MCI or dementia (clinical diagnosis), all visits | 9,046 (1,531) | 0.646 | 0.645 (−0.002, −0.016 to 0.011) | 0.685 (0.038, 0.024 to 0.051) |

**Supplementary Table S13. Prediction of conversion from cognitively normal in NACC by the MoCA, a global composite, and the three-domain composite.** AUC = area under the ROC curve for conversion at any later visit; differences are composite minus MoCA with bootstrap 95% confidence intervals (1,000 resamples). Harrell’s C for the MoCA, global composite, and three-domain composite was 0.688, 0.694, and 0.716; 0.655, 0.653, and 0.680; and 0.671, 0.676, and 0.714 in the three designs.

**Test composition.** Table 9 of the main text compares, in identical participants, the MoCA total, the memory domain, the mean of the memory and Trails domains, the three-domain composite, and Cox models in which the three domain scores, with or without the MoCA, were entered as separate predictors. For the last two, models were fit in nine tenths of the sample and the linear predictor was computed for the remaining tenth, so that each participant’s risk score came from a model fit without that participant; concordance was computed from these out-of-fold scores, and differences were bootstrapped with the fold assignment fixed. In joint Cox models the hazard ratios per SD of poorer memory, Trails, and language scores were 1.84 (1.74–1.94), 1.28 (1.21–1.35), and 1.09 (1.04–1.15) for progression from MCI and 1.44 (1.37–1.52), 1.41 (1.33–1.49), and 1.16 (1.10–1.22) for conversion from CN in NACC. In ADNI they were 2.30 (1.89–2.80), 1.30 (1.10–1.55), and 1.32 (1.14–1.54) for progression and 1.94 (1.58–2.39), 1.36 (1.09–1.70), and 1.28 (1.06–1.56) for conversion. The global composite constructed as in Hassenstab et al. (2021) predicted progression from MCI less well than the

MoCA (C = 0.640 vs. 0.658 in the 4,519 participants with all tests; difference −0.018, 95% CI −0.033 to −0.004) and did not differ from it for conversion (C = 0.676 vs. 0.671; difference 0.005, −0.009 to 0.018).

Correspondence with biomarkers was compared between the clinical diagnosis and the actuarial classification in the 13,809 baseline assessments with complete actuarial data (9,267 CN and 4,542 MCI, from 12,668 participants; 1,141 participants contributed a CN and an MCI baseline at different visits), using the biomarker findings recorded by the centers at the visit nearest each baseline within two years (Supplementary Table S14). The clinical diagnosis corresponded better with amyloid, tau PET, and APOE ε4, but not with FDG-PET. Amyloid was abnormal in 43.1% of participants who were MCI by clinical diagnosis only (n = 508) and in 24.5% of those who were MCI by actuarial criteria only (n = 241), against 23.7% of participants who were normal on both. With both classifications in one model, the odds ratios for abnormal amyloid were 3.10 (2.61–3.68) for the clinical and 1.71 (1.44–2.03) for the actuarial classification.

| Marker | n | Clinical MCI vs. normal (% positive) | Actuarial MCI vs. normal (% positive) | AUC, actuarial minus clinical (95% CI) |
| --- | --- | --- | --- | --- |
| Amyloid abnormal (PET or CSF) | 3,246 | 56.0 vs. 23.8 | 55.2 vs. 28.7 | −0.036 (−0.051 to −0.020) |
| Tau PET abnormal | 312 | 62.5 vs. 9.6 | 49.4 vs. 12.4 | −0.071 (−0.121 to −0.021) |
| FDG-PET Alzheimer pattern | 738 | 40.8 vs. 11.4 | 42.9 vs. 19.7 | −0.011 (−0.045 to 0.023) |
| APOE ε4 carrier | 12,734 | 42.8 vs. 32.3 | 41.6 vs. 33.0 | −0.010 (−0.019 to −0.001) |

**Supplementary Table S14. Correspondence of clinical and actuarial MCI classification with recorded biomarker findings and APOE ε4 status in NACC.** Biomarker findings are those recorded by the centers on the UDS diagnosis form. AUC differences have bootstrap 95% confidence intervals (2,000 resamples of participants).

Three limitations apply to this comparison. First, clinicians may have known the biomarker results; however, the difference in AUC for amyloid was −0.036 (−0.054 to −0.018) when the result was recorded at or before the baseline diagnosis (n = 2,610) and −0.035 (−0.070 to −0.001) when it was first recorded afterwards (n = 794). Second, an amyloid result was recorded for 25% of assessments (3,404 when results from any earlier visit were included): 20% of CN and 35% of MCI participants, and 26% of White and 21% of Black participants, with coverage ranging from 0.1% to 96% across 31 centers (median 24%). Third, the actuarial rule, applied without a list-learning test or the FAQ, classified 16.9% of clinically normal participants and 13.9% of robust controls as impaired.

**Alternative actuarial definitions.** The memory pair of the actuarial rule was chosen after an initial analysis. The first implementation paired Craft immediate with Craft delayed recall. Their AEG-adjusted scores correlated 0.86 in robust controls, so the two-in-a-domain criterion was often met by what was nearly one measurement: 11.4% of robust controls scored below −1 SD on both, against 2.6% expected if the two scores were independent. Craft delayed and Benson figure delayed recall correlated 0.22, and 4.1% of robust controls scored below −1 SD on both. We also applied the comprehensive UDS3 definition of Graves et al. (2022), which uses eleven measures in four domains and classifies as MCI any participant with two or more impaired scores within a domain (Supplementary Table S15). The default rule classified the fewest robust controls as impaired and separated participants who progressed from those who did not better than either alternative. The original pair and the comprehensive definition classified more participants as MCI (19.3% and 25.8% of robust controls), predicted progression less well, and gave larger differences in favor of the clinical diagnosis for every marker. The comprehensive definition was applied here with pooled AEG norms. Graves et al. (2022) used norms derived separately for non-Hispanic Black and non-Hispanic White participants and adjusted also for referral source and family history, and used the FAQ to separate MCI from dementia; neither was reproduced here.

**Identical participants and matched rates.** Because each rule in Supplementary Table S15 was applied to the assessments that had all of its own measures, the rules were also compared in the 13,667 assessments that had all eleven measures (main-text Table 11; Supplementary Table S16). The ordering of the rules was unchanged. A fourth rule, the definition of Graves et al. (2022) without Craft immediate recall (ten measures), classified 18.9% rather than 25.8% of robust controls as MCI and had higher concordance for progression (0.593 vs. 0.569), which isolates the contribution of the redundant memory pair within the published framework. To separate test composition from effective stringency, the cutoff of each alternative rule was lowered until it classified the same proportion of robust controls as the default rule. At matched rates the original pair still discriminated progression less well than the default rule (difference in C 0.022, 95% CI 0.011–0.033), the eleven-measure definition slightly less well (0.014, 0.002–0.025), and the ten-measure definition did not differ from it (0.008, −0.003 to 0.019). The clinical diagnosis corresponded better with amyloid status than every rule at either stringency.

| Measure | Default: Craft delayed + Benson delayed (three domains, six tests) | Original: Craft immediate + delayed (three domains, six tests) | Comprehensive: Graves et al. (2022) (four domains, eleven measures) |
|---|---|---|---|
| Baseline assessments (CN, MCI) | 13,809 (9,267, 4,542) | 13,862 (9,320, 4,542) | 13,667 (9,180, 4,487) |
| Actuarial MCI | 32.0% | 36.4% | 45.7% |
| Clinical MCI, normal on actuarial criteria | 1,689/4,542 (37.2%) | 1,601/4,542 (35.2%) | 990/4,487 (22.1%) |
| Clinical CN, MCI on actuarial criteria | 1,566/9,267 (16.9%) | 2,102/9,320 (22.6%) | 2,746/9,180 (29.9%) |
| Robust controls classified as MCI | 13.9% | 19.3% | 25.8% |
| Agreement with clinical diagnosis (kappa) | 0.46 | 0.41 | 0.44 |
| **Clinical MCI: actuarial-normal vs. actuarial-MCI** | | | |
| Progressed to dementia | 18.8% vs. 39.6% | 21.6% vs. 37.4% | 18.8% vs. 35.3% |
| Later diagnosed CN | 34.8% vs. 12.3% | 32.6% vs. 14.1% | 37.5% vs. 16.0% |
| HR for progression, actuarial-MCI (95% CI) | 2.90 (2.56–3.28) | 2.22 (1.97–2.51) | 2.34 (2.01–2.73) |
| Harrell’s C for progression | 0.619 | 0.590 | 0.569 |
| Sensitivity / specificity for progression | 78.1% / 44.3% | 76.1% / 40.5% | 86.9% / 26.2% |
| **AUC, actuarial − clinical (95% CI); n** | | | |
| Amyloid abnormal (PET or CSF) | −0.036 (−0.051 to −0.020); 3,246 | −0.061 (−0.077 to −0.044); 3,249 | −0.061 (−0.076 to −0.045); 3,224 |
| Tau PET abnormal | −0.071 (−0.121 to −0.021); 312 | −0.126 (−0.189 to −0.068); 312 | −0.093 (−0.151 to −0.040); 310 |
| FDG-PET Alzheimer pattern | −0.011 (−0.045 to 0.023); 738 | −0.060 (−0.097 to −0.020); 740 | −0.035 (−0.068 to −0.002); 733 |
| APOE ε4 carrier | −0.010 (−0.019 to −0.001); 12,734 | −0.017 (−0.026 to −0.008); 12,783 | −0.015 (−0.024 to −0.005); 12,598 |

**Supplementary Table S15. Actuarial classification in NACC under three definitions of the rule.** Default and original rules: two AEG-adjusted scores below −1 SD within a domain, or one in each of the three domains; memory (the two tests named), speed/executive (Trails A and B), and language (animal fluency and MINT). Comprehensive definition: two or more scores below −1 SD within a domain; memory (Craft immediate recall, Craft delayed recall, Benson figure delayed recall), language (MINT, animal plus vegetable fluency, F plus L fluency), attention (Trails A, number span forward), and executive function/processing speed (Trails B, number span backward, Benson figure copy). All scores are AEG-adjusted z-scores from robust controls. Each column includes the baseline assessments with all of its measures. HR = hazard ratio for progression in actuarial-MCI relative to actuarial-normal participants with clinical MCI, adjusted for age, gender, and education. Sensitivity and specificity are for progression to dementia among participants with clinical MCI. AUC differences have bootstrap 95% confidence intervals (2,000 resamples of participants).

| Rule | Cutoff (z) | Robust controls classified as MCI; Black/White ratio | Clinical MCI classified as normal | HR for progression (95% CI) | Harrell’s C | Difference in C, default minus rule (95% CI) | Amyloid AUC, actuarial − clinical (95% CI) |
|---|---|---|---|---|---|---|---|
| **Standard cutoff** | | | | | | | |
| Craft immediate + delayed (original) | −1.00 | 19.0%; 2.9 | 35.3% | 2.18 (1.93–2.46) | 0.589 | 0.029 (0.019 to 0.039) | −0.062 (−0.079 to −0.045) |
| Craft delayed + Benson delayed (default) | −1.00 | 13.7%; 3.8 | 37.3% | 2.84 (2.50–3.22) | 0.618 | — | −0.036 (−0.053 to −0.021) |
| Graves et al. (2022), eleven measures | −1.00 | 25.8%; 2.3 | 22.1% | 2.34 (2.01–2.73) | 0.569 | 0.049 (0.038 to 0.059) | −0.061 (−0.076 to −0.045) |
| Graves et al. (2022) without Craft immediate recall, ten measures | −1.00 | 18.9%; 2.7 | 29.5% | 2.42 (2.11–2.77) | 0.593 | 0.025 (0.014 to 0.034) | −0.050 (−0.066 to −0.034) |
| **Matched robust-control rate** | | | | | | | |
| Craft immediate + delayed (original) | −1.18 | 13.8%; 3.1 | 42.9% | 2.14 (1.91–2.40) | 0.596 | 0.022 (0.011 to 0.033) | −0.063 (−0.080 to −0.045) |
| Graves et al. (2022), eleven measures | −1.34 | 13.8%; 3.0 | 37.9% | 2.48 (2.19–2.80) | 0.604 | 0.014 (0.002 to 0.025) | −0.043 (−0.060 to −0.027) |
| Graves et al. (2022) without Craft immediate recall, ten measures | −1.15 | 13.8%; 3.0 | 37.2% | 2.54 (2.25–2.87) | 0.610 | 0.008 (−0.003 to 0.019) | −0.047 (−0.063 to −0.032) |

**Supplementary Table S16. Actuarial rules in identical NACC participants at the standard cutoff and at a matched robust-control rate.** All rules were applied to the 13,667 baseline assessments with all eleven measures (9,180 CN, 4,487 MCI; 7,065 robust controls, 5,422 White and 1,043 Black), with pooled AEG norms from robust controls. HR = hazard ratio for progression in actuarial-MCI relative to actuarial-normal participants with clinical MCI (n = 4,487; 1,421 progressors), adjusted for age, gender, and education. Differences in C have bootstrap 95% confidence intervals (2,000 resamples); the amyloid comparison (3,224 assessments) has intervals from 2,000 resamples of participants. Matched rate: the cutoff was lowered until the rule classified the same proportion of robust controls as the default rule.

**Race.** With pooled AEG norms, Black robust controls were classified as MCI more often than White robust controls under every rule (Black/White ratios 2.3 to 3.8; Supplementary Table S16), and lowering the cutoff to a matched rate did not reduce the ratio (3.0 to 3.1). When the AEG-adjusted scores were re-centered and re-scaled within race on the robust controls of each race, the proportions of White and Black robust controls classified as MCI were 18.9% and 18.3% for the original rule, 13.8% and 12.3% for the default rule, 26.2% and 26.5% for the eleven-measure definition, and 19.3% and 19.0% for the ten-measure definition, and the overall proportions were essentially unchanged (19.0%, 13.6%, 26.4%, and 19.3%). Norming within race therefore removed the disparity without changing the stringency of any rule.

**Normative reference and resampling.** Three checks addressed the dependence of the norms on the participants being classified. First, with norms refit by 10-fold cross-validation within robust controls, the proportions of robust controls classified as MCI were 19.6%, 14.0%, 26.4%, and 19.5% for the original, default, eleven-measure, and ten-measure rules, against 19.0%, 13.7%, 25.8%, and 18.9% in sample. Second, 188 participants in the MCI progression sample had been seen first with MCI and later remained cognitively normal, and so contributed a later visit to the robust-control norms; refitting the norms without them changed the classification of 14 or fewer participants under each of the first three rules and changed concordance by 0.001. Third, robust controls are defined by their later diagnoses. With norms fit instead in all participants who were CN at baseline, whatever their later diagnosis, concordance for progression was 0.593, 0.624, 0.577, and 0.602 for the four rules and the hazard ratios were 2.19 (1.95–2.46), 2.88 (2.55–3.24), 2.33 (2.02–2.68), and 2.46 (2.17–2.80), so the ordering of the rules did not depend on the reference group. Confidence intervals for the comparisons that pooled CN and MCI assessments (Supplementary Tables S14 to S16) were obtained by resampling participants, so that both assessments of the participants who contributed a CN and an MCI baseline were kept together.

NACC clinicians have access to the MoCA and the neuropsychological battery when assigning diagnoses, so neither predictor is independent of the outcome, and NACC has no vocabulary measure. These analyses were not pre-specified.

### S16. Disclosure of amyloid results in ADNI4: sensitivity analyses

In ADNI4, site investigators have returned amyloid PET results to consenting participants since mid-2023 (Erickson et al., 2024). ADNI4 baseline diagnoses, and follow-up diagnoses of participants enrolled in earlier phases that were made after that date, may therefore not be independent of amyloid status. Of the 1,969 participants, 430 were enrolled in ADNI4. Three sets of analyses were repeated. First, the comparison of clinical and actuarial classification with amyloid status (Supplement S11) included 23 ADNI4 participants among the 844. Without them, the difference in AUC (actuarial minus clinical) was 0.062 (95% CI 0.023–0.104; $n = 711$), against 0.056 (0.018–0.096; $n = 729$) with them. Second, among CN and MCI participants with amyloid data (Supplement S12), the AUC for amyloid positivity without ADNI4 participants was 0.611 for AEG and 0.612 for C-norm (full-norm: AEG + race/ethnicity + ANART) z-scores (difference 0.001, −0.008 to 0.010; $n = 1,133$), against 0.622 for both with them ($n = 1,288$). Third, follow-up was censored at 1 July 2023 (Supplementary Table S17). No participant enrolled in ADNI4 progressed from MCI to dementia or converted from CN during follow-up, and one reverted; among all participants, 20 of the 176 progressions, 26 of the 99 conversions, and 13 of the 88 reversions were dated on or after 1 July 2023. With follow-up censored, concordance for the raw, AEG, and C-norm MoCA scores changed by 0.010 or less, and the three-domain composite still predicted progression better than the MoCA. The hazard ratio for progression per SD of ANART at a given composite score was unchanged. At a given raw MoCA total it was somewhat smaller, and with 20 fewer events its confidence interval included 1 (HR = 1.24, 0.99–1.55, $p = .056$, against 1.30, 1.05–1.60, $p = .014$).

| Analysis | All follow-up | Censored at 1 July 2023 |
| --- | --- | --- |
| MCI to dementia: N (events) | 649 (176) | 617 (156) |
| C: raw MoCA, AEG z, C-norm z | 0.720, 0.718, 0.719 | 0.718, 0.718, 0.719 |
| HR per SD of ANART at a given raw MoCA total | 1.30 (1.05–1.60) | 1.24 (0.99–1.55) |
| Three-domain composite vs. MoCA: N (events) | 637 (172) | 606 (152) |
| C, composite vs. MoCA (difference, 95% CI) | 0.782 vs. 0.723 (0.058, 0.022 to 0.096) | 0.784 vs. 0.721 (0.063, 0.023 to 0.101) |
| HR per SD of ANART at a given composite score | 1.38 (1.13–1.69) | 1.37 (1.11–1.69) |
| CN to MCI or dementia: N (events) | 623 (99) | 573 (73) |
| C: raw MoCA, AEG z, C-norm z | 0.718, 0.682, 0.666 | 0.716, 0.677, 0.656 |
| HR per SD of ANART at a given raw MoCA total | 1.04 (0.82–1.32) | 1.03 (0.78–1.37) |
| Three-domain composite vs. MoCA: N (events) | 617 (98) | 567 (73) |
| C, composite vs. MoCA (difference, 95% CI) | 0.734 vs. 0.721 (0.014, −0.041 to 0.073) | 0.741 vs. 0.716 (0.024, −0.043 to 0.087) |
| MCI to CN (reversion): N (events) | 649 (88) | 617 (75) |
| C: raw MoCA, AEG z, C-norm z | 0.684, 0.644, 0.642 | 0.683, 0.647, 0.637 |
| HR per SD of ANART at a given raw MoCA total | 0.91 (0.67–1.22) | 1.01 (0.72–1.42) |

**Supplementary Table S17. Prognostic results in ADNI with all follow-up and with follow-up censored at 1 July 2023.** C = Harrell’s concordance. Hazard ratios for ANART are from Cox models that included age, gender, education, race, Hispanic ethnicity, and the raw MoCA total or the composite score. Censoring excluded participants whose baseline visit was on or after 1 July 2023 and treated later events as censored at that date. Differences in C have bootstrap 95% confidence intervals (2,000 resamples).

### S17. Scoring model and prediction of conversion from normal cognition

The main text reports that unadjusted MoCA scores predicted conversion in ADNI better than residualized scores and that the advantage reflected age (Table 7). Here the comparison was extended to both cohorts, to the three-domain composite, and to intermediate scoring models. NACC participants were the 9,267 CN participants of the detection analysis (main-text Table 6); the outcome was a diagnosis of MCI or dementia within four years, compared with four or more years of follow-up without either ($n = 5,518$; 1,096 converters). ADNI participants were the 617 CN participants with the composite and a diagnosis more than 90 days after baseline (98 converters; median follow-up 6.0 years). Test scores were left unadjusted or were residualized by linear regression for education and gender (EG), for age, education, and gender (AEG), for the full model (AEG and race/ethnicity in NACC; AEG, race/ethnicity, and ANART in ADNI), or for the full model without age. Norms were fitted in robust controls (NACC) or in all CN participants (ADNI), without cross-validation. For the columns headed “with age”, each score was entered with age and age squared in a logistic model and the AUC was computed from 10-fold cross-validated predictions.

In every comparison, scores that left age uncorrected predicted conversion better than scores corrected for age, and the scoring methods converged when age was entered as a separate predictor (Supplementary Table

S18). Age alone gave an AUC of 0.63 in NACC and 0.65 in ADNI and improved prediction beyond the unadjusted score (likelihood-ratio tests, $p < .001$ for each measure in each cohort). The unadjusted composite predicted conversion better than the unadjusted MoCA in NACC (difference in AUC 0.043, 95% CI 0.028–0.058) but not in ADNI (−0.027, −0.084 to 0.032), where there were 98 converters.

| Scoring | NACC: MoCA | with age | NACC: composite | with age | ADNI: MoCA | with age | ADNI: composite | with age |
|---|---|---|---|---|---|---|---|---|
| Unadjusted | 0.698 (0.680–0.715) | 0.711 | 0.741 (0.726–0.757) | 0.741 | 0.718 (0.664–0.770) | 0.742 | 0.691 (0.634–0.748) | 0.711 |
| Education and gender (EG) | 0.690 (0.672–0.706) | 0.705 | 0.738 (0.723–0.754) | 0.738 | 0.711 (0.658–0.763) | 0.734 | 0.682 (0.624–0.738) | 0.702 |
| AEG | 0.671 (0.653–0.687) | 0.705 | 0.717 (0.702–0.733) | 0.739 | 0.682 (0.626–0.737) | 0.735 | 0.648 (0.587–0.706) | 0.702 |
| Full model | 0.663 (0.645–0.680) | 0.698 | 0.714 (0.698–0.732) | 0.733 | 0.677 (0.620–0.732) | 0.732 | 0.638 (0.575–0.700) | 0.701 |
| Full model without age | 0.685 (0.667–0.702) | 0.698 | 0.735 (0.720–0.752) | 0.734 | 0.703 (0.648–0.757) | 0.728 | 0.670 (0.609–0.727) | 0.696 |
| Unadjusted − AEG | 0.027 (0.020 to 0.035) | — | 0.024 (0.015 to 0.032) | — | 0.036 (0.013 to 0.058) | — | 0.044 (0.020 to 0.068) | — |
| Unadjusted − EG | 0.008 (0.002 to 0.015) | — | 0.003 (−0.004 to 0.009) | — | 0.007 (−0.009 to 0.024) | — | 0.009 (−0.008 to 0.026) | — |
| EG − AEG | 0.019 (0.015 to 0.023) | — | 0.021 (0.014 to 0.027) | — | 0.028 (0.013 to 0.044) | — | 0.034 (0.016 to 0.053) | — |
| Full without age − full | 0.022 (0.018 to 0.027) | — | 0.021 (0.014 to 0.028) | — | 0.026 (0.009 to 0.043) | — | 0.031 (0.011 to 0.053) | — |

**Supplementary Table S18. Prediction of conversion from normal cognition by scoring model.** Values are AUCs (95% CI) for a later diagnosis of MCI or dementia (NACC: within four years, $n = 5,518$, 1,096 converters; ADNI: any follow-up, $n = 617$, 98 converters), and differences in AUC between scoring models. Full model: AEG and race/ethnicity (NACC) or AEG, race/ethnicity, and ANART (ADNI). With age: 10-fold cross-validated AUC of a logistic model containing the score, age, and age squared. Confidence intervals are from 1,000 (NACC) or 2,000 (ADNI) bootstrap resamples. Norms were fitted in sample (NACC: robust controls; ADNI: all CN participants); only the outcome model was cross-validated.

The six-test actuarial rule (main-text Table 10) was applied to the same CN participants under each set of norms (Supplementary Table S19). Under AEG norms the proportion classified as MCI was similar across age groups, whereas under norms that left age uncorrected it rose steeply with age. Norms without age correction identified more of the participants who later converted than AEG norms (unadjusted minus AEG sensitivity: 5.1 percentage points, 95% CI 3.0–7.2, in NACC; 7.1, 1.0–14.0, in ADNI), with little difference in specificity (−0.1, −0.9 to 0.7; −0.4, −2.5 to 1.7). After adjustment for age, the odds ratios under the different norms were similar in NACC (3.30–3.62). In ADNI, adding ANART to the AEG norms raised sensitivity by 6.1 points (0.0–12.7) and specificity by 2.5 points (0.8–4.5). Fifteen participants were classified as MCI only under the ANART-inclusive norms (mean ANART 47.0), of whom 8 (53%) converted, and 22 only under AEG norms (mean ANART 28.5), of whom 2 (9%) converted (exact 95% CIs 27–79% and 1–29%; Fisher exact $p = .006$); 18 of the 68 classified as MCI under both (26%) and 70 of the 512 classified as normal under both (14%) converted. ANART did not predict conversion at a given score once age was included (OR per SD of ANART = 1.12, 0.88–1.43, with the unadjusted MoCA; 1.09, 0.87–1.38, with the unadjusted composite; 1.05, 0.84–1.32, and 1.03, 0.82–1.29, with the AEG-corrected scores). The two discordant groups differed in age (means 76.3 and 69.5 years) and in follow-up (medians 6.2 and 3.6 years; 13.8 and 2.6 conversions per 100 person-years). In a Cox model the hazard ratio for the group classified only under the ANART-inclusive norms, relative to the group classified only under AEG norms, was 4.74 (95% CI 1.00–22.5; log-rank $p = .03$), and 2.44 (0.46–13.0) after adjustment for age. The reclassified groups were small, and these analyses were not pre-specified.

**Cox models and normative reference.** The logistic models above treat conversion as a binary outcome and, in ADNI, do not account for differences in follow-up. The comparison was therefore repeated with Cox regression using all follow-up (NACC: $n = 9,267$, 1,713 converters, median follow-up 4.4 years; ADNI: $n = 617$, 98 converters, median 6.0 years; Supplementary Table S20). Unadjusted scores again had higher concordance than AEG-corrected scores (MoCA: difference in C 0.025, 95% CI 0.019–0.031, in NACC and 0.036, 0.012–0.063, in ADNI; composite: 0.026, 0.019–0.033, and 0.034, 0.009–0.056). With age and age squared in the model, the differences were 0.004 (0.0003–0.007) and 0.012 (−0.0002 to 0.025) for the MoCA and 0.001 (−0.003 to 0.005) and 0.014 (0.0003–0.029) for the composite; age alone gave $C = 0.63$ in both cohorts. Discrimination was therefore largely but not completely restored. Most of the loss came from age correction: scores corrected for education and gender lost little relative to unadjusted scores (MoCA 0.006, 0.0004–0.011, in NACC and 0.009, −0.008 to 0.025, in ADNI; composite 0.002, −0.003 to 0.007, and 0.009, −0.008 to 0.024), whereas the further correction for age cost 0.020 (0.016–0.023) and 0.027 (0.009–0.045) for the MoCA and 0.025 (0.020–0.030) and 0.025 (0.008–0.042) for the composite. With age in the model, the unadjusted composite had higher concordance than the unadjusted MoCA in NACC (0.707 vs. 0.684;

difference 0.024, 0.015–0.032), as did the AEG-corrected composite (0.706 vs. 0.680; 0.026, 0.016–0.036), and the two tests entered together exceeded the MoCA (0.712 vs. 0.684; 0.028, 0.021–0.035). In ADNI the composite and the MoCA did not differ (0.738 vs. 0.738; −0.001, −0.049 to 0.046), and the gain from entering both was not significant (0.761 vs. 0.738; 0.023, −0.006 to 0.051). Adding the MoCA to the composite and age raised concordance by 0.005 (0.003–0.007) in NACC and 0.023 (0.001–0.046) in ADNI.

| Cohort and norms | Classified as MCI, % | Age < 65, % | Age 65–74, % | Age ≥ 75, % | Sensitivity, % | Specificity, % | OR (95% CI) | OR, age-adjusted |
|---|---|---|---|---|---|---|---|---|
| NACC: unadjusted | 17.3 | 6.7 | 14.4 | 26.6 | 37.8 | 87.7 | 4.34 (3.73–5.05) | 3.62 |
| NACC: EG | 18.7 | 7.0 | 15.6 | 28.8 | 39.1 | 86.3 | 4.06 (3.50–4.71) | 3.37 |
| NACC: AEG | 16.3 | 12.7 | 16.7 | 17.6 | 32.7 | 87.8 | 3.49 (2.99–4.07) | 3.41 |
| NACC: full model | 16.7 | 11.4 | 16.4 | 20.0 | 33.6 | 87.4 | 3.51 (3.01–4.10) | 3.30 |
| NACC: full model without age | 19.0 | 5.1 | 14.7 | 31.7 | 39.8 | 86.1 | 4.09 (3.53–4.74) | 3.31 |
| ADNI: unadjusted | 16.0 | 15.4 | 11.7 | 26.2 | 27.6 | 86.1 | 2.36 (1.42–3.92) | 2.04 |
| ADNI: EG | 14.3 | 12.8 | 10.1 | 24.4 | 24.5 | 87.7 | 2.31 (1.36–3.92) | 1.90 |
| ADNI: AEG | 14.6 | 19.2 | 12.3 | 17.7 | 20.4 | 86.5 | 1.64 (0.95–2.86) | 1.70 |
| ADNI: AEG + ANART | 13.5 | 15.4 | 10.7 | 18.9 | 26.5 | 89.0 | 2.93 (1.73–4.95) | 2.74 |
| ADNI: full model | 13.5 | 16.7 | 10.7 | 18.3 | 26.5 | 89.0 | 2.93 (1.73–4.95) | 2.89 |
| ADNI: full model without age | 14.1 | 9.0 | 9.3 | 27.4 | 30.6 | 89.0 | 3.58 (2.15–5.96) | 2.79 |

**Supplementary Table S19. Actuarial classification of cognitively normal participants under different norms and later conversion.** Actuarial MCI: two scores more than 1 SD below the norm within a domain, or one such score in each of three domains (six tests; main-text Table 10), with norms fitted in robust controls (NACC) or in all CN participants (ADNI). Outcome, samples, and scoring models as in Supplementary Table S18 (NACC n = 5,518; ADNI n = 617). Sensitivity and specificity are for later conversion. OR = odds ratio for conversion in participants classified as MCI; the age-adjusted OR is from a logistic model that also contained age and age squared.

Time was measured from baseline to the first visit with a diagnosis of MCI or dementia, and participants without one were censored at their last visit. Confidence intervals are percentile intervals from 2,000 bootstrap resamples of participants, with the cross-validated linear predictors held fixed. There was no evidence that the scores departed from proportional hazards (Spearman correlation of Schoenfeld residuals with event time −0.03 to 0.07, $p \geq .10$), and their hazard ratios were similar before and after the median event time (unadjusted MoCA: 1.54 and 1.45 in NACC, 1.93 and 1.88 in ADNI; unadjusted composite: 1.81 and 1.67, 2.29 and 2.03). Age showed a small departure in NACC (correlation 0.07, $p \leq .004$). The convergence is largely a consequence of the scoring models: a score residualized for age, entered together with age, spans nearly the same information as the unadjusted score entered with age.

NACC norms were fitted in robust controls, who are defined by remaining normal at later visits, so the norms were not independent of the outcome. When the norms were refitted in all 9,267 CN participants, AEG-corrected scores predicted four-year conversion slightly less well (MoCA AUC 0.666 vs. 0.671; composite 0.712 vs. 0.717), the advantage of unadjusted over AEG-corrected scores was slightly larger (MoCA 0.032, 95% CI 0.024–0.041, vs. 0.027; composite 0.029, 0.019–0.037, vs. 0.024), the cross-validated AUCs with age changed by 0.001 or less, and detection of low composite performance was unchanged (AEG-corrected MoCA AUC 0.84 under either reference). With all-CN norms the six-test actuarial rule classified 14.4% of the 9,267 CN participants as MCI under AEG norms (17.2% with robust-control norms), and the sensitivity advantage of norms without age correction was 3.8 percentage points (1.7–6.0) rather than 5.1. The robust-control reference therefore made the reported cost of age correction slightly smaller, not larger. The detection comparisons not shown in main-text Table 6 are given in Supplementary Table S21.

| Cohort | Measure | Scoring model | C, score alone | C, score with age | HR (95% CI), age-adjusted |
|---|---|---|---|---|---|
| NACC | MoCA | Unadjusted | 0.666 | 0.684 | 1.50 (1.44–1.56) |
| NACC | MoCA | EG | 0.661 | 0.680 | 1.52 (1.46–1.58) |
| NACC | MoCA | AEG | 0.641 | 0.680 | 1.50 (1.44–1.56) |
| NACC | MoCA | Full model | 0.638 | 0.677 | 1.51 (1.45–1.57) |
| NACC | MoCA | Full model without age | 0.660 | 0.678 | 1.53 (1.47–1.60) |
| NACC | Composite | Unadjusted | 0.705 | 0.707 | 1.75 (1.67–1.83) |
| NACC | Composite | EG | 0.703 | 0.706 | 1.78 (1.70–1.87) |
| NACC | Composite | AEG | 0.678 | 0.706 | 1.72 (1.64–1.79) |
| NACC | Composite | Full model | 0.681 | 0.706 | 1.74 (1.67–1.82) |
| NACC | Composite | Full model without age | 0.706 | 0.707 | 1.85 (1.77–1.94) |
| NACC | MoCA and composite | Unadjusted | — | 0.712 | — |
| NACC | MoCA and composite | AEG | — | 0.712 | — |
| NACC | Age alone | — | — | 0.626 | — |
| ADNI | MoCA | Unadjusted | 0.721 | 0.738 | 1.92 (1.59–2.32) |
| ADNI | MoCA | EG | 0.712 | 0.725 | 1.85 (1.53–2.24) |
| ADNI | MoCA | AEG | 0.684 | 0.726 | 1.83 (1.52–2.20) |
| ADNI | MoCA | Full model | 0.668 | 0.719 | 1.74 (1.43–2.10) |
| ADNI | MoCA | Full model without age | 0.699 | 0.717 | 1.75 (1.44–2.13) |
| ADNI | Composite | Unadjusted | 0.735 | 0.738 | 2.19 (1.78–2.71) |
| ADNI | Composite | EG | 0.726 | 0.724 | 2.06 (1.67–2.54) |
| ADNI | Composite | AEG | 0.701 | 0.724 | 2.02 (1.65–2.46) |
| ADNI | Composite | Full model | 0.682 | 0.715 | 1.88 (1.55–2.29) |
| ADNI | Composite | Full model without age | 0.708 | 0.714 | 1.93 (1.57–2.37) |
| ADNI | MoCA and composite | Unadjusted | — | 0.761 | — |
| ADNI | MoCA and composite | AEG | — | 0.745 | — |
| ADNI | Age alone | — | — | 0.632 | — |

**Supplementary Table S20. Cox regression of conversion from normal cognition by scoring model.** Outcome: a later diagnosis of MCI or dementia, with all follow-up (NACC: n = 9,267, 1,713 converters, median follow-up 4.4 years; ADNI: n = 617, 98 converters, median 6.0 years). C = Harrell’s concordance for the score alone and for the 10-fold cross-validated linear predictor of a Cox model containing the score, age, and age squared. HR = hazard ratio per SD of poorer performance from the age-adjusted model. Scoring models as in Supplementary Table S18. Differences in C between unadjusted and AEG-corrected scores, with bootstrap 95% CIs (2,000 resamples in each cohort): score alone, MoCA 0.025 (0.019–0.031) and 0.036 (0.012–0.063), composite 0.026 (0.019–0.033) and 0.034 (0.009–0.056); with age, MoCA 0.004 (0.0003–0.007) and 0.012 (−0.0002 to 0.025), composite 0.001 (−0.003 to 0.005) and 0.014 (0.0003–0.029), for NACC and ADNI respectively. With age in the model, the difference in C between the unadjusted composite and the unadjusted MoCA was 0.024 (0.015–0.032) in NACC and −0.001 (−0.049 to 0.046) in ADNI. Time was measured from baseline to the first visit with a diagnosis of MCI or dementia; participants without one were censored at their last visit. MoCA and composite: both scores entered together with age and age squared. Relative to the MoCA with age, entering both scores raised C by 0.028 (0.021–0.035) in NACC and 0.023 (−0.006 to 0.051) in ADNI (unadjusted scores); relative to the composite with age, by 0.005 (0.003–0.007) and 0.023 (0.001–0.046). Age alone: age and age squared.

| Cohort | Criterion | Scoring | Screening score | n (cases) | AUC (95% CI) | Sensitivity at 20% referral, % |
|---|---|---|---|---|---|---|
| NACC | Memory composite | AEG | MoCA Memory Index Score | 9,267 (649) | 0.72 (0.70–0.75) | 48 |
| NACC | Actuarial MCI | Unadjusted | MoCA total | 9,267 (1,566) | 0.73 (0.72–0.75) | 45 |
| NACC | Actuarial MCI | AEG | MoCA total | 9,267 (1,566) | 0.75 (0.73–0.76) | 47 |
| NACC | Actuarial MCI | Unadjusted | MoCA Memory Index Score | 9,267 (1,566) | 0.66 (0.64–0.67) | 35 |
| NACC | Actuarial MCI | AEG | MoCA Memory Index Score | 9,267 (1,566) | 0.66 (0.65–0.68) | 35 |
| ADNI | Memory composite | AEG | MoCA total | 871 (61) | 0.68 (0.62–0.75) | 41 |
| ADNI | Memory composite | AEG | MMSE total | 793 (56) | 0.56 (0.48–0.64) | 29 |
| ADNI | Memory composite | C-norms | MoCA total | 871 (61) | 0.66 (0.59–0.73) | 39 |
| ADNI | Memory composite | C-norms | MMSE total | 793 (56) | 0.55 (0.47–0.64) | 32 |
| ADNI | Actuarial MCI | Unadjusted | MoCA total | 871 (128) | 0.68 (0.63–0.73) | 37 |
| ADNI | Actuarial MCI | AEG | MoCA total | 871 (128) | 0.69 (0.64–0.74) | 39 |
| ADNI | Actuarial MCI | Unadjusted | MMSE total | 793 (115) | 0.57 (0.52–0.63) | 29 |
| ADNI | Actuarial MCI | AEG | MMSE total | 793 (115) | 0.58 (0.52–0.64) | 30 |

**Supplementary Table S21. Additional comparisons of the detection of low neuropsychological performance and actuarial MCI among cognitively normal participants.** Cases were CN participants in the lowest 7% of the memory composite, with the screening score and the criterion given the same correction, or participants meeting the six-test actuarial criteria under AEG norms (NACC: robust-control norms; ADNI: norms from all CN participants). AUC = area under the receiver operating characteristic curve, with bootstrap 95% confidence intervals. Sensitivity is the percentage of all cases detected when the lowest-scoring 20% of participants on the screening score are referred. ADNI MMSE analyses include the participants with both tests, with cases redefined in that subsample. Rows already shown in main-text Table 6 are omitted.
